# A circadian model shows seasonal Daylight Saving Time acts as an effective adaptive mechanism in the United States

**DOI:** 10.64898/2026.12.19.26370986

**Authors:** José María Martín-Olalla, Jorge Mira

## Abstract

The physiological impact of clock policies—permanent Standard Time, permanent Daylight Saving Time, and biannual seasonal transitions—remains central to public policy debates. Here, we analyze the phase dynamics of a circadian oscillator anchored to a 9-to-5 work schedule across U.S. counties under all three policies. We use a discrete random-walk bridge process to systematically categorize results. Under permanent Standard Time, the random-walk bridge null hypothesis is rejected in only 4.6 % of U.S. counties, confirming baseline phase stability. Crucially, the annual circadian burden of seasonal clocks significantly exceeds that of permanent Standard Time in only 4.0 % of counties (representing 1.7 % population), as the acute burden incurred at spring and autumn transitions is offset by improved alignment with the seasonal photoperiod. Furthermore, we identify a northwestern lock-in regime in which counties with winter sunrise later than 08:00 exhibit a paradoxical decrease in modeled circadian burden under permanent Daylight Saving Time due to phase locking driven by morning darkness. This spurious reduction challenges the use of cumulative circadian burden as a direct predictor of population health outcomes unless deviations from the null hypothesis of independent daily shifts are accounted for.

**Significance statement:** The biannual shift between Daylight Saving Time and Standard Time disrupts daily routines and faces ongoing policy reassessment, yet the circadian consequences of remaining permanently on either clock are poorly understood. By integrating county-level solar light patterns and time policies into circadian models, we demonstrate that seasonal clocks align with the annual cycle of light and dark across the contiguous United States. These regulations act as a geographic compromise, mitigating morning darkness in northwestern regions and wasted daylight in southeastern regions. Furthermore, the burden of the transition dates is offset by improved circadian adaptation during the brighter summer and darker winter months. It will be crucial to consider these data in the ongoing debates surrounding time policy.

---

The science of clock changes originated at the end of the 19th century in response to a fundamental environmental constraint at mid-latitudes: spring–summer daylight schedules are ill-suited to autumn–winter due to the earlier availability of morning light.^1,2^ Within clock-driven societies, seasonal transitions gained widespread adoption as a synchronized, simple, yet effective mechanism for re-anchoring human activity to sunrise— curtailing the loss of early-morning daylight in spring and summer while extending usable daylight for evening recreation.^3^

The ongoing reassessment of seasonal clock transitions,^4–10^ amid concerns over the slight hazards that transition dates may pose,^11–13^ and the effort to understand population preferences^14^ make establishing a reliable quantitative predictor of the circadian burden imposed by three candidate clock policies, permanent Standard Time (pST), permanent Daylight Saving Time (pDST), and seasonal clock changes, a pressing priority for researchers and policymakers.

The contiguous United States provides an ideal natural laboratory for testing Hudson’s original hypothesis: its latitudinal span avoids the extreme subarctic seasonality that complicates comparative analyses in Europe^15,16^ and Canada.^17,18^ Recently, a mathematical circadian model anchored to a 9-to-5 U.S. work schedule (currently standard under seasonal clocks) evaluated the annual circadian burden *Y* —defined as the yearly sum of daily absolute phase shifts—across U.S. counties under these three policies.^19^ The study reported the ordering *Y*_seas_ > *Y*_pDST_ > *Y*_pST_ and linked these differences to county-level prevalence rates of adverse health outcomes such as obesity and stroke.Although the study’s methodology has drawn both epidemiological^20^ and physical^21,22^ critiques, we explore two new dimensions here: (i) the intrayear evolution of circadian burden, a key dynamical aspect of seasonal clocks; and (ii) formal hypothesis testing rather than raw burden magnitudes or pairwise differences alone—specifically, leveraging the annual periodicity of the human circadian pacemaker^23^ to formulate daily circadian shifts as a constrained random-walk bridge.^24^

Our analysis demonstrates that seasonal clock transitions emerge as a geographic compromise between the two permanent clock policies. Specifically, seasonal adaptation yields a statistically significant positive annual difference (*Y*_seas_ −*Y*_pST_ > 0) in only 4.0 % of U.S. counties (1.7 % of population), despite the acute circadian burden incurred around the spring and autumn transition dates. We further show that the severe winter morning darkness^25,26^ that northwestern counties would experience under permanent DST (pDST) actually reduces, rather than increases, the modeled circadian burden because the circadian pacemaker becomes pinned to the social schedule. Consequently, the integrated circadian burden metric, as currently formulated, is not a reliable predictor of aggregate population health outcomes. Notably, this northwestern behavior was missed in the original study due to a coordinate-sign error that reflected county longitudes across their standard time meridians, inadvertently mapping northwestern circadian burdens onto fictitious northeastern locations.

## 1. METHODS

### 1.1. Code refinements

This study builds upon the modeling framework described in the original study.^19^ (Figure 1) We restricted our analysis to the intermediate chronotype (*τ* = 24.2 h). Computations were performed on an Acer ConceptD 500 (CT500-53A) mid-tower desktop workstation equipped with an Intel Core i9-12900F processor (16 physical cores, 24 logical threads). The code was parallelized across multiple worker threads to achieve practical execution times for high-resolution simulations (*δ* = 90 s) across all 3108 contiguous U.S. counties. All simulations were executed in MATLAB® R2026a Update 2 (26.1.0.3251617) 64-bit (`glnxa64`) on Xubuntu 26.04 LTS.

**Figure 1.**
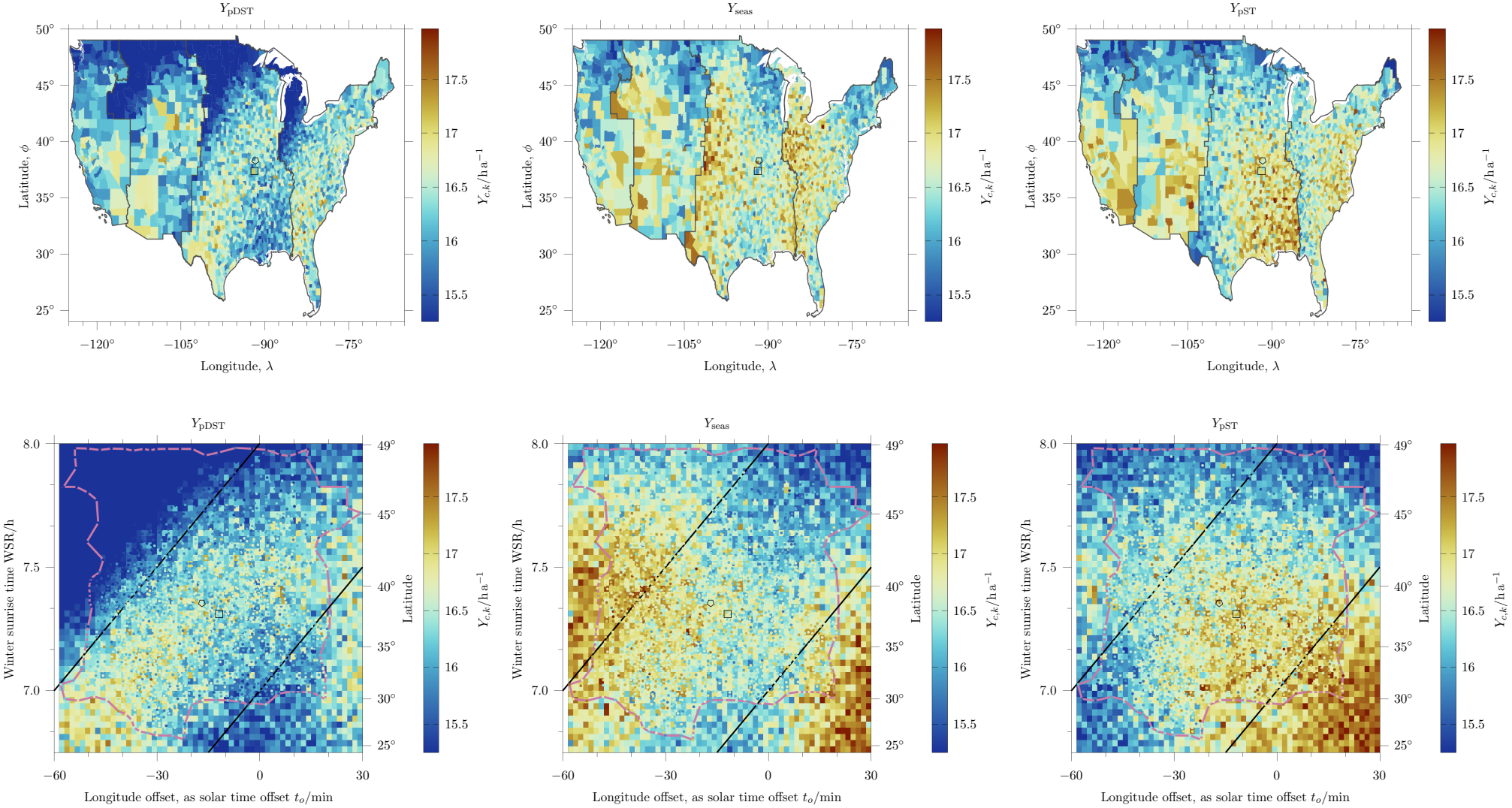
Geographic distribution of circadian burden *Y*_*c,k*_ across the contiguous United States (top) and corresponding reduced phase space of time offset versus winter sunrise solar time (WSR; bottom), showing grid-cell values (background) and county values (foreground, solid circles). Light diets are ordered from earliest (pDST, 8-to-4) to latest (pST, 9-to-5) relative to solar time. The color scale centers its neutral midpoint on the mean of *Y*_pST_ (16.61 h a^−1^) with bounds spanning ±3 SD (SD = 0.45 h a^−1^, or roughly ±8 % around the mean; blue indicates lower *Y*_*c,k*_ and red indicates higher *Y*_*c,k*_). In the bottom row, the polygon encloses contiguous U.S. counties and the slanted solid lines indicate winter sunrise local times of 08:00 and 07:00. All panels use the diverging `roma` color map.^31^ U.S. and time-zone boundaries (gray lines) are sourced from the U.S. National Transportation Atlas Database (NTAD).

The original implementation defined social schedules strictly in local civil time across all counties and accounted for solar position via county time offset only when computing illumination profiles. Under finite temporal discretization, this approach introduces subtle spatial inconsistencies. We modified the codebase to support a uniform solar-time formulation paired with county-specific social schedule offsets via county time offset (reflecting whether 09:00 occurs earlier or later relative to local solar noon). Notably, the original local-time mode exhibits a slight spatial symmetry anomaly: *Y*_pDST_ at a given county does not strictly match *Y*_pST_ at a location shifted 15° to the west, whereas the solar-time formulation preserves this translational symmetry exactly. In practice, overall numerical differences between the two formulations remain minor, particularly when a small time step *δ* is used.

We also refined the initialization (warm-up) protocol of the St. Hilaire circadian phase model.^27^ The original code simulated the calendar year 2023 preceded by a 30-day warm-up period (lines 148–154 in `computeCircadianShifting.m`). However, a 30-day interval does not span an integer number of weeks, introducing artificial phase discontinuities into the weekly work–rest cycle. Moreover, the original script initialized those 30 days using illumination profiles recycled from the start of 2023, creating an artificial mismatch in day-of-week alignment.

Furthermore, the original simulation window spanned strictly one calendar year (2023), yielding 365 daily core body temperature minimum min(CBT_*i*_) values and 364 daily phase shifts. Prior to the 2023 spring transition date, the trajectories of the timing of min(CBT_*i*_) under the pST and seasonal-clock light diets coincided identically. Consequently, the reported differences between these two policies were not truly annual, as Δ*Y* was zero by design across the first 65 days of the year.

In our refined implementation, simulations run continuously from Monday, May 30, 2022, through Sunday, December 31, 2023, spanning a total of 581 days (83 full weeks). Of these, the initial 35 days (five complete weeks) serve as a warm-up period, ensuring unbroken weekly cycle alignment. Eventually, only phases and daily shifts after Sunday, July 3, 2022, are retained for analysis. This yields a contiguous series of 78 weeks (546 daily phase and shift evaluations) free of initialization transients.

Annual summary statistics are evaluated over the final 364-day (52-week) window spanning Monday, January 2, 2023, through Sunday, December 31, 2023, incidentally matching the 364-day summation length of the original study.^19^ Across the full simulation, the circadian pacemaker undergoes three consecutive clock transitions, ensuring that the 2023 evaluation window (spanning both the spring and autumn transitions) is analyzed only after the model has equilibrated through the preceding autumn transition in 2022.

Our modified codebase is archived on doi: 10.5281/zenodo.23912562.

We use geographic longitude and latitude to visualize the spatial distribution of outcomes across contiguous U.S. counties, and we also project these distributions onto a reduced phase space defined by the county-centroid solar time offset *t*_*o*_ (a proxy for longitudinal position within a time zone) and winter solstice sunrise solar time WSR (a proxy for latitude). The former collapses the four contiguous U.S. time zones onto a common axis, whereas the latter characterizes morning light availability and has been linked to human circadian rhythms and seasonal clocks.^28–30^ Supplementary Information Section S3 provides further details on this parameterization.

### 1.2. Code runs

We performed several series of experiments with our refined version of Weed’s code. We did a standard run scanning the 3108 U.S. counties in the catalog across the three light diets (corresponding to the three time policies) with a time step of *δ* = 90 s, compared to the original *δ* = 300 s. We performed two counterfactual experiments: (i) one similar analysis for a *contrarian* setting in which clocks are moved backwards in spring and forward in autumn. To be more specific, the clock in Chicago is set to Central Standard Time in autumn-winter and to Mountain Standard Time, instead of Eastern Standard Time, in spring-summer. And (ii) a similar analysis with Earth’s obliquity set to zero to simulate baseline numbers in the absence of seasons.

In addition, we run a baseline simulation with work schedules removed from the light diets, thereby eliminating the weekly work–rest cycle.

We also evaluate the model on a uniformly spaced grid of 3060 cells, with a step size of 90 s (0.025 h, or 0.375° of longitude) in *t*_*o*_ and 90 s (0.025 h) in WSR. The grid spans *t*_*o*_ ∈ [−0.975 h, 0.5 h] and WSR ∈ [6.75 h, 8 h], corresponding approximately to latitudes from 24° to 49°. Although this domain encompasses all contiguous U.S. counties in our analysis, only 1562 cells (51 %) contain at least one county. Matching the grid spacing to the simulation time step ensures that any discrepancy between a grid cell and the counties within it arises solely from continuous latitudinal variation rather than temporal discretization. This gridded formulation provides an unbiased physical baseline free from artifacts caused by the uneven geographic area and demographic distribution of U.S. counties. Supplementary Information Figure S1 shows a two-dimensional histogram of county counts across this uniform grid.

### 1.3. Statistical methodology

We assume that daily phase shifts fall into three categories {−1, 0, +1}, corresponding to a unit-size phase delay, no shift, and a unit-size phase advance, respectively. Assuming independent, equally probable daily shifts constrained only to return the circadian phase to its initial state after one year (*n* = 364 steps/days), which requires an equal number of phase-delay and phase-advance days, defines a discrete random-walk bridge.^24^

Over one year, this discrete random-walk bridge predicts an expected burden of *Y*_*u*_ = 242 and a signal-to-noise ratio of *Y*_*u*_/SE(*Y*) = 26.871. Consequently, for a given time policy *k*, we test the null hypothesis that the signal-to-noise ratio of the annual circadian burden conforms to a discrete random-walk bridge with expected value *R*_*n*_ = 26.871 (*H*_0_ : *Y*_*k*_/SE(*Y*_*k*_) = *R*_*n*_) over *n* = 364 days per year. Under a *χ*^2^ approximation for the sample variance distribution with *ν* = *n* −1 = 363 degrees of freedom, the resulting 95 % acceptance interval derived from the inverse *χ*^2^ distribution is [25.050, 28.979]. Test outcomes are denoted by lowercase *h*_*k*_ ∈ {0, 1}, where *h*_*k*_ = 0 indicates that the null hypothesis is retained and *h*_*k*_ = 1 indicates rejection. See Supplementary Information, Section S1, for further details.

For pairwise differences between time policies, Δ*Y*_*k,k*′_ = *Y*_*k*_ −*Y*_*k*′_, we test the null hypothesis Δ*Y*_*k,k*′_ = 0. Under this null hypothesis, the variance estimator SE^2^(Δ*Y*_*k,k*′_) is proportional to a 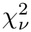random variable, so that the standardized statistic Δ*Y*_*k,k*′_ /SE(Δ*Y*_*k,k*′_) follows a Student’s *t*-distribution with *ν* = 363 degrees of freedom. At the *α* = 0.05 significance level (two-tailed, 95 % acceptance), the acceptance interval is [−1.967, 1.967]. Test outcomes are denoted by uppercase *H*_*k,k*′_ ∈ {−1, 0, +1}: because Δ*Y*_*k,k*′_ is signed, rejections are classified as significantly negative (*H*_*k,k*′_ = −1) or significantly positive (*H*_*k,k*′_ = +1), whereas *H*_*k,k*′_ = 0 indicates that the null hypothesis is retained.

Finally, the single-policy and pairwise test outcomes are combined into the composite index

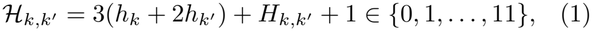

which encodes all 4 × 3 = 12 joint outcomes observable in a given county.

## 2. RESULTS

### 2.1. Distribution across the U.S. counties

Figure 1 maps the geographical distribution of the annual circadian burden *Y*_*c,k*_ for a baseline 9-to-5, five-day work schedule (top row) alongside the corresponding reduced space of time offset (longitude) and winter sunrise solar time (latitude), showing grid-cell values in the background and county values as foreground solid circles, rendered with the perceptually uniform diverging colormap roma.^31^ From left to right, panels display policies ordered from earliest (pDST) to latest (pST). The neutral central color is anchored at the county-level mean of *Y*_pST_ (16.61 h a^−1^), with color limits spanning ±3 SD, where SD = 0.45 h a^−1^ is the inter-county standard deviation of *Y*_pST_ (see Supplementary Information, Table S3). Burdens above and below the *Y*_pST_ mean are rendered in vivid red and blue tones, respectively. Because this ±3 SD span corresponds to a narrow relative range of ≈ ±8 %, subtle spatial variations are visually amplified. By comparison, removing work-schedule constraints reduces the annual circadian burden by a factor of three to four. Given a unit-step random-walk bridge expectation of *Y*_*u*_ = 242 steps per year, the characteristic daily phase-step size is *Y*_pST_/*Y*_*u*_ ≈ 250 s; accurately resolving these fine-scale phase dynamics requires a numerical integration step below this threshold, a condition satisfied by our simulations (*δ* = 90 s) in contrast to the original study (*δ* = 300 s).

Supplementary Information Figure S2 provides a scatter plot of county *Y*_*c,k*_ versus corresponding grid-cell *Y*_*g,k*_. Because the model is purely deterministic in geographic coordinates, any discrepancy between a county and its enclosing grid cell reflects local sensitivity to sub-grid variations in latitude and longitude. Across counties, this sub-grid sensitivity yields a root-mean-square error of ≈ 0.44 h a^−1^ (∼2.6 % of the annual burden; RMSE = 0.45 h a^−1^ for *Y*_pST_, 0.44 h a^−1^ for *Y*_pDST_, and 0.44 h a^−1^ for *Y*_seas_) with virtually zero mean residual (≤ 0.005 h a^−1^ in magnitude), indicating that positive and negative sub-grid deviations cancel out without systematic bias. For *Y*_pST_, RMSE matches the full cross-county standard deviation (*R*^2^ = −0.003), confirming that macro-geographic gradients are negligible compared with small-scale spatial variations. By contrast, *Y*_pDST_ achieves a strong fit (*R*^2^ = 0.58) because its pronounced large-scale gradient (SD = 0.68 h a^−1^, Table S3) substantially exceeds the baseline sub-grid sensitivity. This pattern is only weakly evident in the geographic maps (top row), but becomes clearly visible in the reduced phase-space projection (bottom row), where collapsing time zones and the nonlinear stretching of WSR(*ϕ*) at higher latitudes accentuate the high-latitude, low-offset northwestern gradient.

Figure 2 maps the geographic distribution of the annual circadian burden differences Δ*Y*_*c,k,k*′_ = *Y*_*c,k*_ −*Y*_*c,k*′_ (top row) and the corresponding reduced phase space of time offset (longitude) versus winter sunrise solar time (latitude, bottom row), showing grid-cell values (background) and county values (foreground, solid circles). Here, the neutral midpoint is centered at zero over a symmetric range of ±3 h a^−1^. Averaged across the year, this full scale corresponds to only ±30 s d^−1^ (or ±0.03 % of a day), underscoring how modest the bulk annual differences are across policies. Note that Δ*Y*_pDST,seas_ (left) and Δ*Y*_pDST,pST_ (right) are shaped by the northwestern depression visible in Figure 1 (left), whereas Δ*Y*_seas,pST_ (middle) exhibits a predominantly meridional pattern.

**Figure 2.**
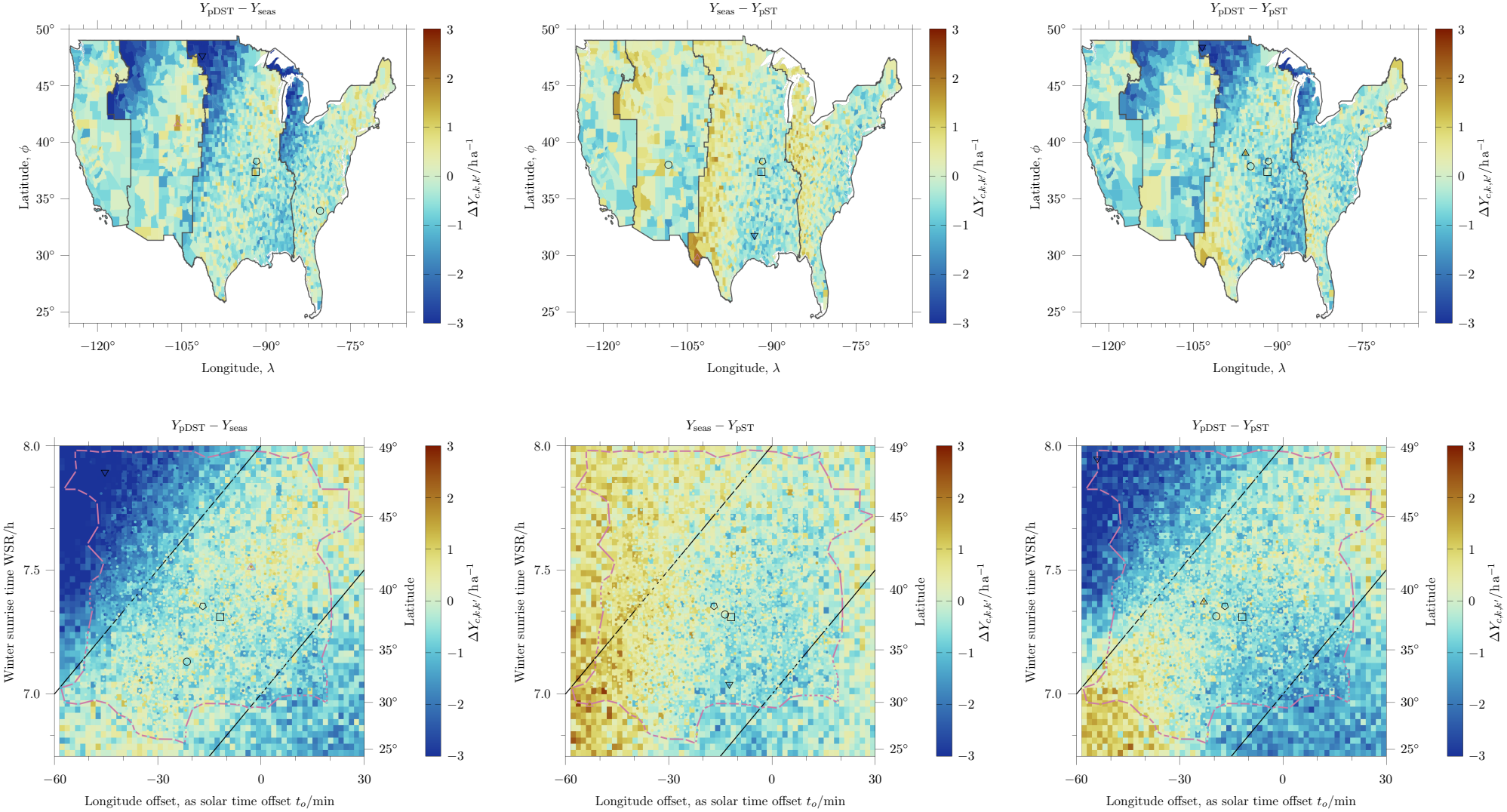
Geographic distribution of pairwise circadian burden differences between clock policies, Δ*Y*_*c,k,k*′_ = *Y*_*c,k*_ −*Y*_*c,k*′_, across the contiguous United States (top) and corresponding reduced phase space of time offset versus winter sunrise solar time (WSR; bottom), showing grid-cell values (background) and county values (foreground, solid circles). Differences are always computed as earliest minus latest. The color scale centers its neutral midpoint at Δ*Y*_*c,k,k*′_ = 0 and spans ±30 s d^−1^. Open markers on every map indicate the population-weighted centroid (pentagon) and unweighted geometric centroid (square) of the contiguous U.S. Additional open markers identify counties with the most positive (upward triangle), most negative (downward triangle), and smallest absolute (circle) deviations from the population-weighted mean difference, Δ*Y*_*c,k,k*′_ − ⟨Δ*Y*⟩_*w,k,k*′_. In the bottom row, the polygon encloses contiguous U.S. counties and the slanted solid lines indicate winter sunrise local times of 08:00 and 07:00. All panels use the diverging `roma` color map.^31^

A Kolmogorov-Smirnov test of normality does not reject the null hypothesis at the standard level of significance *α* = 5 % for both *Y*_pST_ (*p* = 0.09, *D* = 0.022, counties; *p* = 0.06, *D* = 0.022, cells) and *Y*_seas_ (*p* = 0.06, *D* = 0.024, counties; *p* = 0.06, *D* = 0.023, cells). The null is rejected for *Y*_pDST_ (*p* < 0.001, *D* = 0.13, counties; *p* < 0.001, *D* = 0.15, cells). For pairwise differences, the test of normality does not reject the null hypothesis for *Y*_seas_ − *Y*_pST_ (*p* = 0.06, *D* = 0.024). The null hypothesis is rejected for *Y*_seas_ − *Y*_pDST_ (*p* < 0.001, *D* = 0.10) and *Y*_pST_ − *Y*_pDST_ (*p* < 0.001, *D* = 0.049).

Supplementary Information Figure S3 shows the empirical cumulative distribution functions (eCDFs) of the circadian burden and their pairwise differences. We observe the following first-order stochastic ordering (where *X* ⪯ *Y* denotes that *X* is stochastically smaller than *Y*, i.e., eCDF_*X*_ (*y*) ≥ eCDF_*Y*_ (*y*)): first, *Y*_pDST_ ⪯ *Y*_pST_ (*D*_<_ = 0, *D*_>_ = 0.32) and *Y*_pDST_ ⪯ *Y*_seas_ (*D*_<_ = 0, *D*_>_ = 0.30) in both the unweighted and population-weighted analyses; second, *Y*_seas_ ⪯ *Y*_pST_ in the population-weighted analysis (*p*_>_ = 0.047, *D*_>_ = 0.03), whereas neither distribution dominates the other in the unweighted analysis (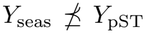 and 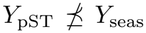). Supplementary Information Figure S4 shows scatter plots of *Y*_*c,k*_ versus *Y*_*c,k*′_ providing further visual evidence of these associations.

Supplementary Information Table S3 lists the population-weighted and unweighted mean circadian burdens for each clock policy, along with their pairwise differences. Beyond these point estimates, our analysis centers on identifying where the null hypotheses are rejected across U.S. counties, as mapped in Figure 3. The top row shows results for the single-policy test evaluating whether the standardized ratio *Y*_*c,k*_/SE(*Y*_*c,k*_) follows a discrete random-walk bridge with expected value 26.871 (see Section 1.3), encoding non-rejection (*h* = 0) in neutral gray and rejection (*h* = 1) in blue. The middle row shows the pairwise-difference test (*H*_*c,k,k*′_), encoding non-rejection (*H* = 0) in neutral gray, significantly positive differences (*H* = +1) in blue, and significantly negative differences (*H* = −1) in red. Finally, the bottom row displays the joint classification *H*_*k,k*′_, encoding all 12 = 4 × 3 combined outcome states with a bivariate diverging color scheme.

**Figure 3.**
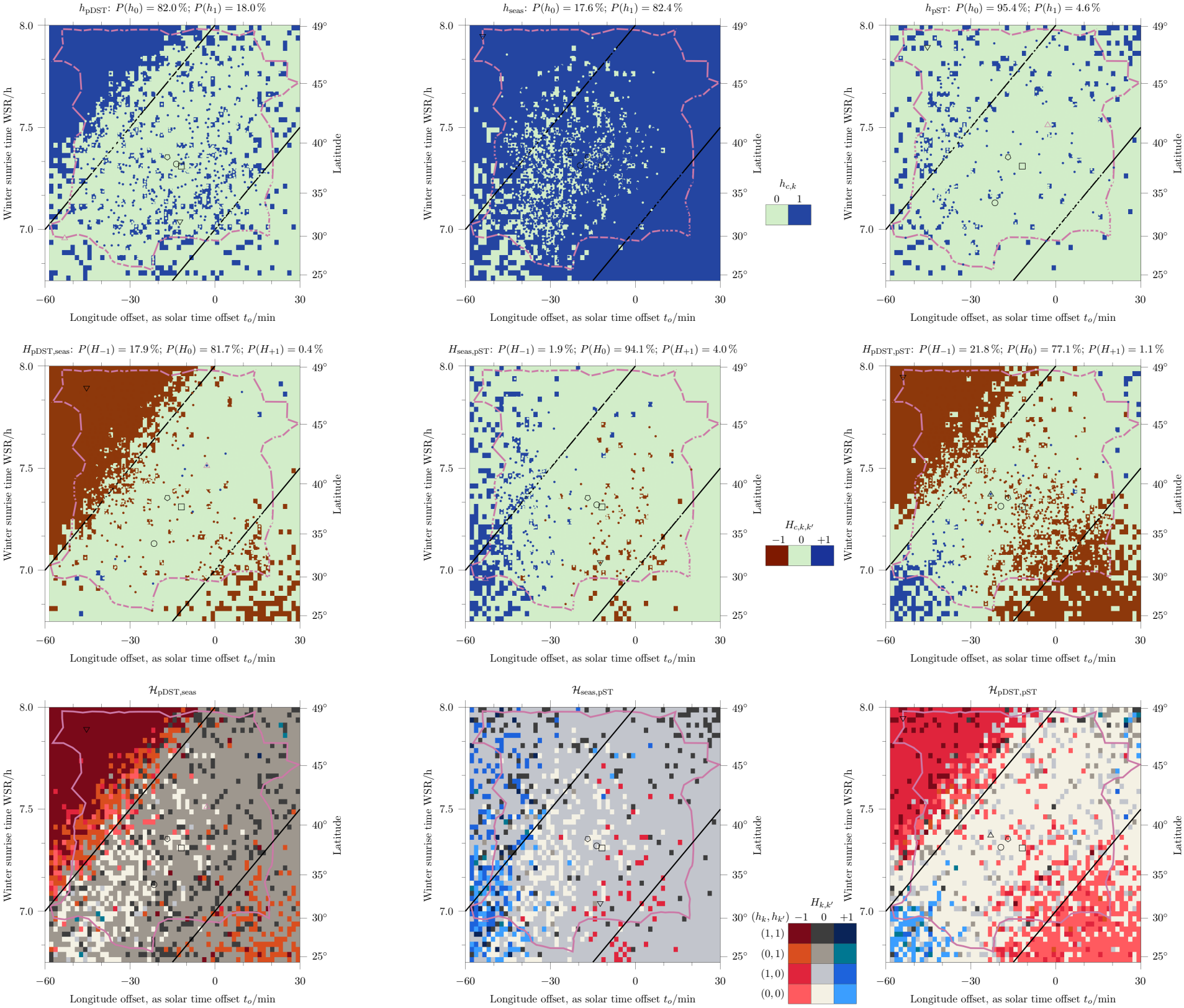
Heatmaps illustrating the distribution of U.S. counties (solid circles, foreground) and uniformly spaced grid cells (background) by solar time offset (horizontal axis) and winter sunrise solar time (vertical axis), encoding the outcomes of the null-hypothesis tests for individual clock policies (*h*_*c,k*_, top), pairwise policy differences (*H*_*c,k,k*′_, middle), and combined tests (ℋ_*c,k,k*′_, bottom). In the top and middle rows, unrejected null hypotheses (*h* = 0, *H* = 0) are shown in light tones, whereas significant positive outcomes (*h* = 1, *H* = +1) are shown in blue; in the middle row, significant negative outcomes (*H* = −1) are shown in red. The bottom row applies a 4 ×3 bivariate diverging color scheme encoding all 12 possible outcome combinations of ℋ_*c,k,k*′_ ; here, county markers are omitted to prevent visual clutter and preserve color legibility. Panel titles in the top two rows report the percentage of contiguous U.S. counties falling into each outcome category. Supplementary Information Figure S5 projects these same results onto geographic coordinates, and Table S4 lists the full 4 ×3 contingency results by both county share and population share. The polygon encloses contiguous U.S. counties and the slanted solid lines indicate winter sunrise local times of 08:00 and 07:00. Open pentagon and square show U.S. weighted and unweighted centroids, additional open symbols show counties with most positive (up triangle), most negative (down triangle) and closest fit (circle) to ⟨Δ*Y*_*c,k,k*′_ ⟩_*w*_.

Figure 3 reports the county-level rejection fractions in the panel titles of the top and middle rows. For individual policies (top row), the *h*_pST_ rejection fraction is 4.6 % (144/3108), closely matching the nominal significance level *α* = 5 %. By contrast, *h*_seas_ yields a rejection fraction of 82.4 % (2560/3108), strongly exceeding the nominal threshold; while the *h*_pDST_ rejection fraction falls in between at 18.0 % (559/3108). For pairwise differences (middle row), the rejection fraction for *H*_pST,pDST_ is 22.9 % (712/3108), comprising 679 significantly positive (*H* = +1) and 33 significantly negative (*H* = −1) counties; for *H*_seas,pDST_, it is 18.3 % (568/3108; 557 positive and 11 negative); and for *H*_seas,pST_, it is 5.9 % (184/3108; 124 positive and 60 negative). Supplementary Information Table S4 summarizes the full 4 × 3 contingency tables across all three pairwise comparisons, reported by both county share and population share.

Supplementary Information Figure S25 shows the results of the uniform spatial analysis covering the domain of Figure 1 on a 60 s × 60 s grid; this simulation was performed prior to resolving the exact alignment of *Y*_pST_ and *Y*_seas_ before the spring transition date (see Section 1.1). Similarly, Figure S26 presents results across a grid spanning ±4 h in time offset and 0° to 63° in latitude, with a cell size of 300 s × 300 s. This figure shows that the model is sensitive to darkness exposure with depressions associated with winter sunrise and winter sunset.

In our counterfactual experiment untilting the Earth, we find that *Y*_pST_ and *Y*_seas_ remain similar in magnitude to those of the baseline experiment, whereas the northwestern gradient is suppressed for *Y*_pDST_. The model largely exhibits stochastic dominance, with *Y*_pDST_ ⪯ *Y*_pST_ and *Y*_pDST_ ⪯ *Y*_seas_, reflecting a preference for closing the gap between sunrise (morning light availability) and work onset. See Supplementary Information Section S6.

### 2.2. Intra-year (seasonal) analysis

Important as yearly quantities are in the context of human circadian rhythms, the core of the clock policies is related to seasons. Therefore, a description of intra-year human phases, burdens, and differences across clock policies is of the utmost importance.

Figure 4 illustrates the intra-year evolution of the human circadian clock phase —quantified by the daily core body temperature minimum (*t*(min(CBT_*i,k*_)), top row)— alongside the accumulated circadian burden (middle row) and the accumulated differences in circadian burden across clock policies (bottom row). Solid black curves represent population-weighted averages, while light shaded bands denote the full county-level envelope bounded by the minimum and maximum values across the contiguous United States, and darker shaded bands denote the standard deviation of the population-weighted average. The circadian phase is modulated by both a high-frequency, weekly work-schedule cycle and a low-frequency, annual solar cycle, with two abrupt shifts corresponding to the biannual clock transitions visible in the middle panels. The accumulated circadian burdens and their differences are set to zero at January 2, 2023, and the figures show 364 days until December 31, 2023. The end points display the annual values used in Figure 1.

**Figure 4.**
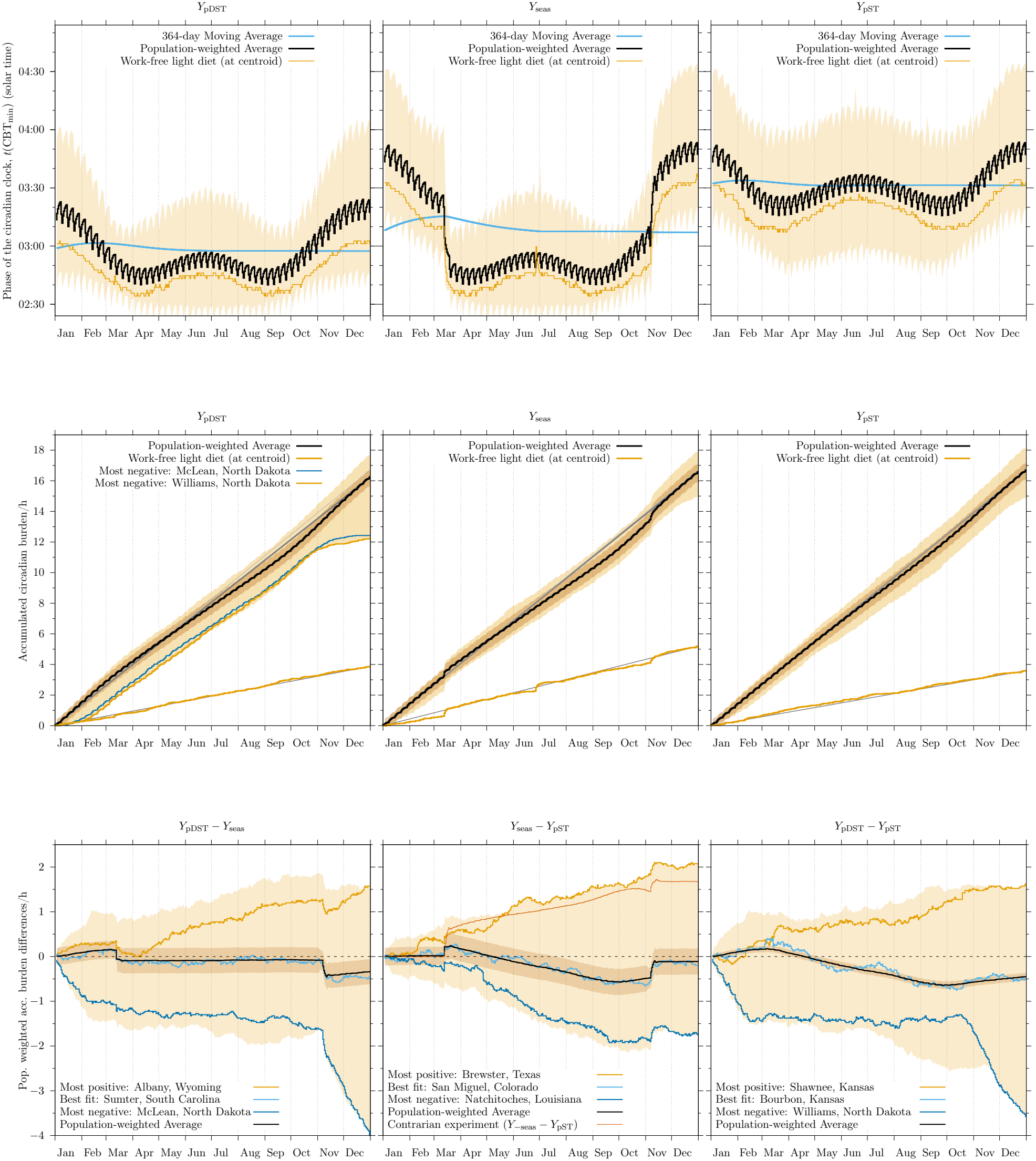
Top row: timing of daily core body temperature minimum (*t*(min(CBT_*i*_))) over the course of the year for the intermediate chronotype at time step *δ* = 90 s. Solid black curves show the population-weighted average; shaded envelopes highlight the range between the minimum and maximum daily *t*(min(CBT_*i*_)) across all contiguous U.S. counties; the blue line shows the 364-day moving average of the black line; the orange line shows the phase of a work-free light diet which cancels the weekly cycle of work-rest. Middle row: population-weighted average of the cumulative sum of absolute daily shifts over the year, with shaded envelopes indicating the county-level minimum-to-maximum range. Thick gray reference lines connect (0, 0) to the end-of-year total, representing a constant accumulation rate consistent with a random-walk bridge; thin gray lines reproduce the baseline slope under pST. Orange line in the leftmost panel shows a work-free light diet and blue lines show the evolution of the circadian burden in the counties with lowest accumulated burden. Bottom row: cumulative population-weighted differences in circadian burden across clock policies (black lines), with shaded envelopes showing the county-level minimum-to-maximum range, and results for the counties showing the smallest (blue) and largest (orange) deviations from the population-weighted average. These counties are located in Figure 1. Abrupt vertical steps in the middle panels mark the spring and autumn clock transition dates under seasonal clocks.

The horizontal blue line in the top panels shows the 364-day moving average of min(CBT)_*i*_, which stabilizes once the simulation completes its first 364-day cycle on July 3. Thereafter, the one-year average remains constant, confirming that the net sum of daily circadian shifts over an annual cycle is close to zero as in a random-walk bridge process (see Section 1.3). The orange line shows the results of a work-free light diet for a county located at the centroid. This light diet removes the work-rest, high-frequency cycle resulting in *Y* ∼ 4 h a^−1^, see the middle row.

In the middle row, the diagonal gray reference line denotes the constant annual-mean accumulation rate, consistent with a random-walk bridge. The simulated trajectory weaves around this reference line, revealing clear, smooth seasonal modulation: faster burden accumulation during autumn and winter, and slower accumulation during spring and summer, a contrast that is most pronounced under pDST (left panel). Notably, the cross-county dispersion of cumulative annual values is also wider under pDST (left) than under pST (right), which matches with the depression in *Y*_pDST_ seen in Figure 1 (left).

The non-uniform growth of circadian burden is isolated most clearly in the bottom row, where pairwise policy differences are plotted and the weekly schedule oscillation cancels out by construction. In these panels, the black curves represent the population-weighted average across counties, which averages out opposing local fluctuations to yield a smooth aggregate trajectory. Because no individual county follows this smooth mean exactly, we also show the counties with the most positive (orange), best fit (light blue), and most negative (dark blue) trajectories relative to the population-weighted average, identified by the minimum 364-day sum of squared residuals, 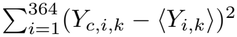 (best fit) and maximum and minimum differences (most positive and most negative). These individual traces illustrate the county-level variability that is smoothed out by spatial aggregation. The bottom row of Figure 1 maps the geographic locations of these extreme counties by open triangles and circles, and Section 3 examines the dynamics underlying the most positive trajectory in the left panel.

## 3. DISCUSSION

The null hypothesis that cumulative circadian shifts behave as a discrete random-walk bridge holds well under baseline conditions: for *h*_pST_, the rejection rate is only 4.6 %. Because daily shifts are driven primarily by the high-frequency weekly work–rest cycle, this low rejection rate indicates that day-to-day phase displacements behave effectively as random, independent increments subject to the periodic bridge condition imposed by the stationary annual seasonal cycle. This finding supports the alignment of the standard 9-to-5 work schedule with natural solar cues across the contiguous United States, as permanent standard time preserves morning light exposure at work onset throughout the year. In the model, this timing is crucial because indoor work illumination fixes the light diet from work onset until the evening.

Furthermore, the non-rejection of normality alongside the weak coefficient of determination in the gridded cell analysis indicates that *Y*_pST_ is governed by small, random fluctuations around a spatially stationary baseline across the contiguous United States. Although south-to-north and east-to-west gradients appear in the heatmaps (Figure 1 bottom), they are weak and become apparent only because of the narrow range of the color scale. Supplementary Information Figures S25 and S26 show an extended analysis with a finer time step and a wider range of time offsets and latitudes, where the broader color scale places these fluctuations in context and provides further support for this behavior.

To evaluate whether contemporary seasonal clock transitions disrupt this alignment, we examine both individual and paired test outcomes. Although the single-policy rejection rate for *h*(*Y*_seas_) is high (82 %), the paired contrast *H*_seas,pST_ yields a positive rejection rate of only 4.0 %, representing 1.7 % of population. Because the underlying methodology mechanically imposes an artifactual penalty of roughly 2 h a^−1^ on seasonal clocks due to the two biannual transition dates, the low positive paired rejection rate indicates that *Y*_seas_ remains virtually indistinguishable from *Y*_pST_ despite the clock changes. This equivalence is corroborated by the rank distribution of *Y*_*c,k*_, which shows complete spatial agreement between *Y*_seas_ and *Y*_pST_, with *Y*_seas_ exhibiting a slight stochastic dominance over *Y*_pST_ under population weighting (Supplementary Information, Figure S3), and pairwise scatter plots of the two burdens (Supplementary Information, Figure S4). Given that *Y*_seas_ ≈ *Y*_pST_ in magnitude, the high single-policy rejection rate in *h*_seas_ arises because the step discontinuities at the transition dates alter SE(*Y*_seas_) so that the ratio *Y*_seas_/SE(*Y*_seas_) exceeds the critical threshold in 82 % of counties, even though the annual sum itself has not diverged from *Y*_pST_. Crucially, these findings challenge a central claim of the original study, which attributed an excess burden of +2 h a^−1^ to *Y*_seas_ relative to *Y*_pST_ in population-weighted averages,^32^ a result we are unable to reproduce: Supplementary Information Table S3 reports ⟨*Y*_seas_ −*Y*_pST_⟩ _*w*_ = −0.11 h a^−1^ ± 0.56 h a^−1^ (population-weighted) and ⟨*Y*_seas_ − *Y*_pST_⟩ _*u*_ = 0.02 h a^−1^ ± 0.56 h a^−1^ (unweighted). We must note, however, that the model’s phase response to clock changes is smaller than ±1 h, at odds with experimental evidence on human dim-light melatonin onset^33,34^ and cortisol rhythms.^35^

The near-equality between *Y*_seas_ and *Y*_pST_ stems from improved seasonal adaptation during spring and summer that compensates for the transition-date penalty. As illustrated in Figure 4 (bottom middle), the two discrete transition jumps are offset by a steady reduction in daily burden difference throughout spring and summer. In terms of *Y*_seas_ − *Y*_pST_, seasonal clocks outperform permanent Standard Time across the warmer months—specifically from mid-March to mid-September—consistent with the original rationale for Daylight Saving Time.^1^ Consequently, the modeled performance of seasonal clocks is anchored to the equinoxes and suggests a reframing of transition dates.^2^

This interpretation is confirmed by a counterfactual experiment in which we invert the seasonal schedule so that spring and autumn transitions exchange roles, delaying the clock in spring and advancing it in autumn (equivalent, for a resident of Chicago, to observing Mountain Standard Time in spring–summer and Central Standard Time in autumn–winter). While opposite in purpose to actual Daylight Saving Time, this inverted schedule introduces the exact same methodological discontinuity of 2 h a^−1^ across two transition dates. Yet the statistical outcomes reverse dramatically: the single-policy rejection rate for *h*_−seas_ drops to 19 % (compared with 82 % under standard DST), while the paired rejection rate for *H*_−seas,pST_ surges to 84 %, with every rejection being positive (*Y*_−seas_ > *Y*_pST_). Lacking seasonal adaptation, the inverted schedule inflates circadian burden across nearly the entire domain; in the ratio *Y*_−seas_/SE(*Y*_−seas_) the increase in SE(*Y*_−seas_) is compensated by this systematic shift in *Y*_−seas_ and the single-policy null is rejected more than four times less frequently. Consequently, ⟨*Y*_−seas_ −*Y*_pST_⟩ _*w*_ rises to 1.67 h a^−1^ ± 0.58 h a^−1^, significantly positive, non-null. Figure 4 (bottom, middle thin line) shows the population-weighted average accumulation of the difference between the contrarian clock policy and the standard time. Supplementary Information Figure S12 (middle panel) shows the stochastic dominance *Y*_seas_ ⪯ *Y*_−seas_.

As a broader takeaway, while prevailing criticism portrays seasonal clocks as universally artificial and hazardous,^5–8^ the above analysis demonstrates at least one regime in which the practice is physiologically plausible, an important counterweight for the ongoing reassessment of the practice.

The evaluation of permanent Daylight Saving Time (pDST) is substantially more nuanced. Its overall single-policy rejection rate of 18.0 % lies midway between the low baseline of *Y*_pST_ and the high rate of *Y*_seas_, while the paired contrast *H*_*mathrmpDST,pST*_ rejects the null in 21.8 % (negative, *Y*_pST_ > *Y*_pDST_) and 1.1 % (positive, *Y*_pST_ *< Y*_pDST_) of counties. However, the critical feature of pDST is not its aggregate rate, but the spatial and solar-time distribution of those rejections.

Figure 5 (left) shows the rejection fraction of *h*_pDST_ (*h*_pDST_ = 1, squares) alongside the fraction of negative rejections of *H*_pDST,pST_ (*H*_pDST,pST_ = −1, circles), binned by local winter sunrise time (WSR; diagonal contours in Figure 1, bottom). Rejections of *h*_pDST_ surge as pST winter sunrise approaches 08:00 and are accompanied by negative rejections of *H*_pDST,pST_ (*Y*_pDST_ < *Y*_pST_). This threshold occurs where a 1 h clock advance under pDST pushes winter sunrise past the 09:00 work onset of the baseline 9-to-5 schedule. Exposed to persistent morning darkness, the circadian oscillator becomes pinned to the social schedule, disrupting both the high-frequency work–rest cycle and the low-frequency seasonal variation. Figure 5 (right) illustrates this regime for the county exhibiting the largest positive phase deviation from the population mean under pDST: throughout winter, circadian phase remains pinned, daily phase shifts *y*_*i,k*_ collapse toward zero, and the cumulative burden *Y*_pDST_ is artificially depressed (see Figure 4, middle left and bottom left, for the intrayear evolution in this county). Consequently, *h*_pDST_ rejects the random-walk bridge null hypothesis, and the paired difference *Y*_pDST_ −*Y*_pST_ becomes significantly negative—a pattern concentrated in the northwestern corner of Figure 2 (bottom right). Supplementary Information Table S4 lists the 256 counties (8.56 %, representing 3.18 % of the population) classified as *h*_pDST_ = 1 and *H*_pDST,pST_ = −1.

**Figure 5.**
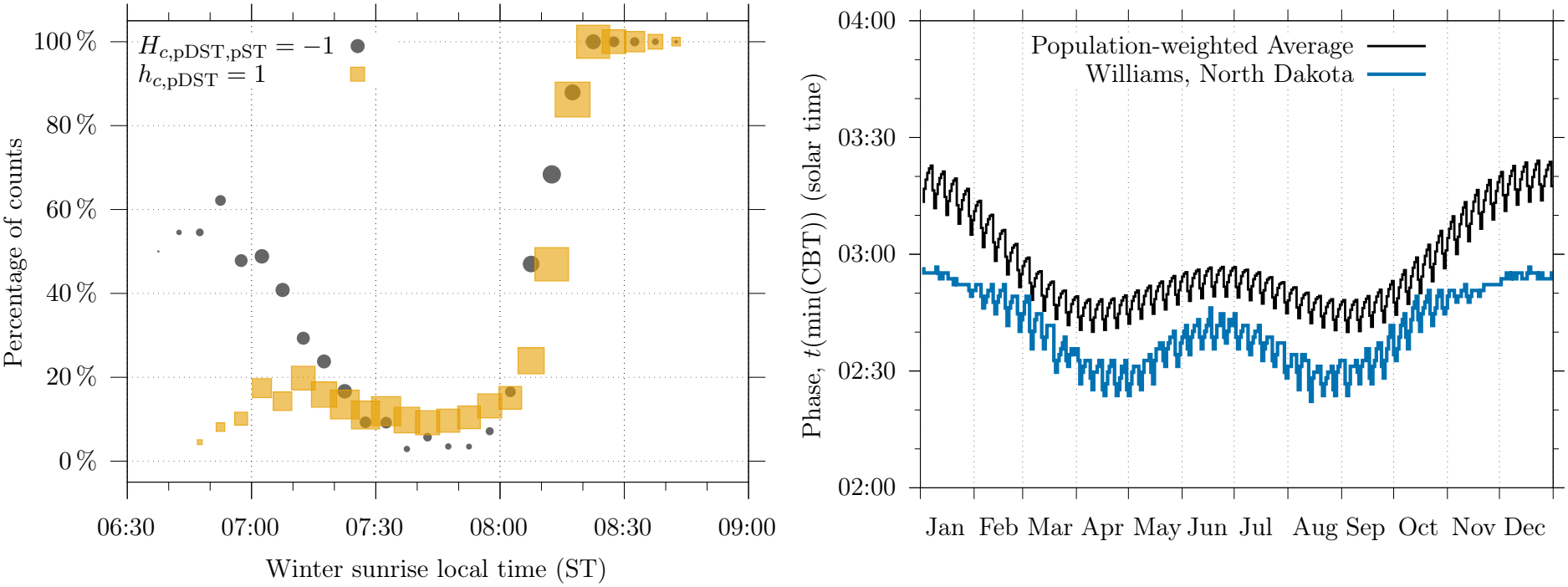
Left: percentage of counties rejecting the random-walk bridge null hypothesis under permanent Daylight Saving Time (*h*_pDST_ = 1; orange squares) and percentage of counties with *H*_pDST,pST_ = −1 (black circles) as a function of local winter-solstice sunrise time under permanent Standard Time (pST). Rejection rates rise sharply once pST winter sunrise occurs after 08:00 (09:00 under pDST), placing the model’s 09:00 work onset before sunrise (in darkness). Occurrences of *H*_pDST,pST_ = −1 reach a minimum near 07:45 and increase on either side, accompanied by rejection of *h*_pDST_ at later sunrises or nonrejection at earlier sunrises. Circle areas scale with the number of counties per bin, with bin edges spaced at 5 min intervals. Right: population-weighted mean circadian phase (black curve) compared with the circadian phase trajectory of the worst-fit county in the pST–pDST comparison (see Figure 4, bottom left, for the corresponding *Y*_pST_ − *Y*_pDST_ intrayear trajectory).

This pinning regime represents a methodological catastrophe for the original study’s metric: in the late-sunrise limit, a physiologically adverse condition (chronic morning darkness prior to work onset) drives cumulative burden *Y downward* rather than upward—either invalidating any naive mapping between *Y* and bulk epidemiological outcomes without additional physiological constraints or, if taken at face value, implying that exposure to morning darkness is beneficial. We note that this effect was absent in the original study due to the sign error that flipped the U.S. counties along the longitude axis;^22^ see Supplementary Information Figure S27. In addition, under contrarian pDST (i.e., with clocks set to Central Time in the Eastern Time Zone), the depression is reproduced in the Northeast, where winter sunset occurs before the end of the workday; see Supplementary Information Figure S15.

Outside this pinned regime, Figure 5 (left) reveals a second high incidence of *H*_pDST,pST_ = −1, accompanied here by a low rejection fraction of *h*_pDST_. This regime occurs where winter sunrise precedes 07:30, concentrated in the Southeast (Figure 2, bottom right). Table S4 identifies 400 counties (12.9 %; 14.4 % of the population) in the category *h*_pDST_ = *h*_pST_ = 0 and *H*_pDST,pST_ = −1. In these locations, work onset still falls more than 1 h after winter sunrise under pDST, avoiding morning darkness while genuinely reducing annual circadian phase drift relative to pST. Conversely, the small subset of counties with *H*_pDST,pST_ = +1 (*Y*_pDST_ > *Y*_pST_; 1.1 % of counties, 0.75 % of the population), where pDST degrades circadian alignment, lies in the Southwest, where residents contend with both late sunrises and delayed sunsets. Although such adverse effects have been reported in population studies^36,37^, their empirical magnitude remains debated^38^. Tellingly, the Northwest would likely exhibit positive *Y*_pDST_ − *Y*_pST_ as well, were it not masked by winter schedule pinning.

Notwithstanding this, both the southeastern (negative) and southwestern (positive) clusters vanish when the seasonal clock is compared directly against permanent DST (*Y*_pDST_ − *Y*_seas_). Because *Y*_seas_ adopts DST during spring and summer while reverting to standard time in winter, it captures the spring–summer phase-drift reduction of *Y*_pDST_ without incurring its winter morning-darkness penalty, thereby neutralizing the regional disparities seen in *Y*_pST_ − *Y*_pDST_ and revealing its true character as a geographic compromise that prevents eastern populations from lagging too far behind summer sunrise while preventing western populations from starting too early in winter sunrise.

In summary, Figures 3 (bottom right) and 5 highlight the role of seasonal clocks as a circadian regulator across broad geographic regions and diverse regular schedules. In plain terms, pDST would expose northwestern regions (and early schedules) to severe morning darkness, whereas pST would leave southeastern regions (and late schedules) with substantial wasted daylight year-round.

Seasonal clocks act as a compromise: southeastern regions accept later autumn and winter start times in exchange for earlier starts in spring and summer, while northwestern regions accept earlier spring and summer start times in exchange for later starts in autumn and winter.

## 4. CONCLUSION

The winter photoperiod imposes tight physiological constraints, and modern social schedules largely reflect adaptation to this restrictive baseline.^28^ Shifting winter morning onset times earlier via permanent DST increases exposure to morning darkness and carries substantial circadian penalties, particularly in northwestern regions. By contrast, the summer photoperiod is wide and permissive, allowing morning activity to shift earlier under seasonal DST without compromising circadian alignment. Within the scope of our circadian burden model, the placement of summer activity is therefore largely a matter of social preference: starting the spring and summer day at 09:00 DST rather than 09:00 ST incurs negligible additional circadian cost, if any.

This asymmetry helps explain why seasonal clocks have a long-standing tradition across U.S. counties and in the United Kingdom, among other regions. Notably, populations observing Daylight Saving Time (DST) have generally maintained fixed local morning schedules rather than delaying spring and summer start times to offset the clock shift,^39^ and have maintained a better alignment with morning light.^40^ Rather than reflecting mere institutional inertia, this societal persistence aligns with physiological plausibility: seasonal clocks avoid the severe winter penalties of permanent DST while improving intra-annual alignment with seasonal photoperiod changes— consistent with the original rationale for the practice.^1^

## Data Availability

All data presented in the present study are available upon reasonable request to the authors.

## ACKNOWLEDGMENTS

We acknowledge the use of the large language model Gemini to refine the draft manuscript for grammar and clarity, as well as to assist in reviewing and optimizing code structure. Gemini was made available to the authors through a collaborative initiative between Google and Universidad de Sevilla. Every paragraph of this work, including figure and table captions, was initially drafted by the authors in English, refined using Gemini, and subsequently reviewed and revised before being incorporated into the final manuscript.

Matlab was made available to the authors by through a collaborative initiative between MathWorks and Universidad de Sevilla.

The workstation used in this study was funded by the project 2021/00001251 from the VI Plan Propio de Ayudas para Proyectos Precompetivos.

The authors thanks PAI groups FQM-121 and FQM-130 from the Physics of Condensed Matter Department of the University of Seville for granting access to the workstation.

## AUTHOR CONTRIBUTIONS

All authors contributed equally.

## MANUSCRIPT TIMELINE

We began inspecting Weed and Zeitzer ^19^ ‘s model shortly after the original paper was published. We first ran the original code as released, which resulted in our published letter.^21^ From the outset, we suspected that key aspects of the original study remained flawed or unexplored. Closer inspection revealed a sign error, prompting a second comment that was eventually published in *Chronobiology International*.^22^ Weed ^32^ ‘s reply did not resolve our concerns: although we knew their reported circadian burdens did not match our own runs of their code, we focused our response on how marginal the differences were.

At every step, we gave the original authors the opportunity to reframe their study while we accumulated evidence that the model actually suggested something different. A turning point came when we realized that the original methodology did not permit a valid annual comparison between pST and seasonal clock policies. The issue lay not in the magnitudes of *Y*_pST_ and *Y*_seas_, but in the underlying statistics. Ultimately, we formulated the problem as a discrete random-walk bridge over a three-state unit phase space {−1, 0, +1}, enabling a rigorous characterization of the results.

As of this writing, our directories contain 153 experiments conducted since May 8, 2026, when we systematized the analysis following the publication of our letter. These experiments generated 942 324 evaluations of circadian phase across different counties, chronotypes, and light diets, spanning either one year (runs prior to November 22, 2026) or one and a half years. The main manuscript and Supplementary Information draw on approximately 10 % of these runs.

Writing the manuscript required 114 distinct emacs sessions between 2026-10-31 13:24 and 2026-12-19 16:33.

