## Supplementary Information for "A circadian model shows seasonal Daylight Saving Time acts as an effective adaptive mechanism in the United States"



(First available: December 19, 2026)


#### LIST OF FIGURES



| | | |
|---|---|---|
| S1 | 2D histogram of US counties and the uniform grid $90\,\mathrm{s} \times 90\,\mathrm{s}$. | 5 |
| S2 | Scatter plots of county and cell grid circadian burdens | 6 |
| S3 | Rank plots (eCDF) for the baseline run. | 7 |
| S4 | Pairwise scatter plots of $Y_{c,k}$ versus $Y_{c,k'}$ for the three pairwise differences | 8 |
| S5 | Geographical distribution of hypothesis test outcomes across U.S. counties. | 9 |
| S6 | Standard errors $\mathrm{SE}(Y_{c,k})$ and $\mathrm{SE}(\Delta Y_{c,k,k'})$ in the baseline run. | 10 |
| S7 | Standardized ratios $Y_{c,k}/\mathrm{SE}(Y_{c,k})$ and $\Delta Y_{c,k,k'}/\mathrm{SE}(\Delta Y_{c,k,k'})$ in the baseline run. | 11 |
| S8 | Uniformly-spaced grid experiment: rank plots (eCDF). | 15 |
| S9 | Contrarian experiment: $Y_{c,k}$ and $\Delta Y_{c,k,k'}$. | 19 |
| S10 | Contrarian experiment: test hypotheses. | 20 |
| S11 | Contrarian experiment: rank plots (eCDF). | 21 |
| S12 | Scatter plots comparing baseline and contrarian experiments | 22 |
| S13 | Contrarian experiment: pairwise scatter plots of $Y_{c,k}$ versus $Y_{c,k'}$ for the three pairwise differences | 23 |
| S14 | Intra-year evolution of the phase, accumulated burden, and pairwise differences in the contrarian experiment | 26 |
| S15 | The northeast burden depression associated with winter sunset | 27 |
| S16 | Untilted Earth experiment: Geographic distribution of $Y_{c,k}$ and $\Delta Y_{c,k,k'}$ | 29 |
| S17 | Untilted Earth experiment: test outcomes | 30 |
| S18 | Scatter plots comparing baseline and untilted Earth experiments | 31 |
| S19 | Untilted Earth: rank plots (eCDF). | 32 |
| S20 | Untilted Earth experiment: pairwise scatter plots of $Y_{c,k}$ versus $Y_{c,k'}$ for the three pairwise differences | 33 |
| S21 | Untilted Earth experiment: $Y_{c,k}$ and $\Delta Y_{c,k,k'}$. | 34 |
| S22 | Untilted Earth experiment: test hypotheses. | 35 |
| S23 | Untilted Earth experiment: intra-year evolution of the phase, accumulated burden, and pairwise differences | 36 |
| S24 | Scatter plots of circadian burdens across different $\delta$ and time-series lengths | 39 |
| S25 | Heatmap of $Y$, $\Delta Y$, and test hypotheses, grid $60\,\mathrm{s} \times 60\,\mathrm{s}$, $Y_{\mathrm{pST}}$ and $Y_{\mathrm{pDST}}$ only. | 40 |
| S26 | Extended heatmaps of $Y$, $\Delta Y$, and hypothesis tests over $t_o \in (-4\,\mathrm{h}, 4\,\mathrm{h})$ and latitude $0^\circ$ to $63^\circ$ | 41 |
| S27 | Cancellation of the northwestern catastrophe in the original study | 42 |



#### LIST OF TABLES



| | | |
|---|---|---|
| S1 | Summary table with PW values across experiments | 12 |
| S2 | Summary table with county-level mean and standard deviation across experiments | 12 |
| S3 | Average values in the 3108 U.S. counties | 13 |
| S4 | Contingency table of joint hypotheses: U.S. counties | 14 |
| S5 | Uniformly-spaced cells: average values | 16 |
| S6 | Uniformly-spaced cells: contingency table for the joint hypotheses | 17 |
| S7 | Contrarian experiment: average values in the 3108 U.S. counties | 24 |
| S8 | Contrarian experiment: contingency tables | 25 |
| S9 | Untilted Earth experiment: average values in the 3108 U.S. counties | 37 |
| S10 | Untilted Earth experiment: contingency tables | 38 |




[a)] Electronic mail: olalla@us.es;

[b)] Electronic mail: jorge.mira@usc.es;

### CONTENTS


| | | |
|---|---|---|
| | **List of Figures** | 1 |
| | **List of Tables** | 1 |
| **S1.** | **The random-walk bridge process** | 2 |
| **S2.** | **Averaging techniques** | 3 |
| **S3.** | **Geographical coordinates** | 3 |
| **S4.** | **Additional material on the baseline run** | 5 |
| **S5.** | **The contrarian experiment** | 18 |
| **S6.** | **Untilted Earth** | 28 |
| **S7.** | **Extended grid analysis for $Y_{\text{pST}}$ and $Y_{\text{pDST}}$ only** | 39 |
| | **Acknowledgments** | 42 |
| | **References** | 42 |


### Supplemental Information S1: The random-walk bridge process

The daily circadian phase shift is defined as

$$y_{i,k} = t(\text{CBT}_{\min})_{i,k} - t(\text{CBT}_{\min})_{i-1,k}, \tag{S1}$$

where $i \in \{1, \ldots, n\}$ indexes the ordinal day of the year, $k$ denotes the clock policy, and $t(\text{CBT}_{\min})_{i,k}$ is the timing of the core body temperature minimum on day $i$.

The cumulative circadian burden over a window of $i$ days ($1 \leq i \leq n$) is defined as the sum of absolute daily shifts:

$$Y_{i,k} = \sum_{j=1}^{i} |y_{j,k}| = i\langle |y_{j,k}| \rangle, \tag{S2}$$

where $\langle |y_{j,k}| \rangle$ denotes the mean daily absolute shift over the $i$-day window. Because $Y_{i,k}$ sums absolute increments, it is strictly non-negative ($Y_{i,k} \geq 0$). Under annual periodicity, the signed cumulative displacement returns to its initial value after one full cycle ($\sum_{j=1}^{n} y_{j,k} = 0$), so the sequence of daily increments $\{y_{j,k}\}_{j=1}^{n}$ forms a discrete random-walk bridge under the null model.[1]

Under the assumption of independent daily shifts, the standard error of the daily mean scales as $\text{stddev}(|y_{j,k}|)/\sqrt{i}$, yielding the standard error of the cumulative annual ($i = n$) burden $Y_k$:

$$\text{SE}(Y_k) = \sqrt{n}\,\text{stddev}(|y_{j,k}|), \tag{S3}$$

where $\text{stddev}(|y_{j,k}|)$ is the sample standard deviation of $|y_{j,k}|$ across the $n$ days. The exact same formulation is applied to pairwise policy differences by replacing $|y_{j,k}|$ with the signed daily difference $\Delta y_{j,k,k'} = |y_{j,k}| - |y_{j,k'}|$.

To establish the theoretical null benchmark, we model the daily phase shifts as a discrete random variable $X \in \{-1, 0, +1\}$, representing a unit-size phase advance ($+1$), a unit-size phase delay ($-1$), or no shift ($0$). Assuming equally probable transitions $P(X = x) = p_0 = 1/3$ for each $x \in \{-1, 0, +1\}$, the unconditional expectation and variance are $\text{E}(X) = 0$ and $\text{Var}(X) = 2/3$.

The zero-sum constraint $S = \sum_{i=1}^{n} X_i = 0$, reduces the problem to a discrete random-walk bridge. With equal counts of advances and delays ($n_+ = n_-$, with $n_0 = n - 2n_+$) the variance is reduced by the standard finite-sample factor $1 - 1/n$ and the exact conditional probabilities $P(|X| = 1 \mid S = 0) = P(X = +1 \mid S = 0) + P(X = -1 \mid S = 0)$ and $P(X = 0 \mid S = 0)$ are given by

$$P(|X| = 1 \mid S = 0) = 2\left(1 - \frac{1}{n}\right) p_0, \tag{S4}$$

$$P(X = 0 \mid S = 0) = 1 - 2\left(1 - \frac{1}{n}\right) p_0. \tag{S5}$$

For $p_0 = 1/3$, these reduce to $P(X = \pm 1 \mid S = 0) = (n - 1)/(3n)$ and $P(X = 0 \mid S = 0) = (n + 2)/(3n)$, which evaluate to $363/1092$ and $366/1092$, respectively, for $n = 364$.

Taking the absolute value collapses the three-state space $X \in \{-1, 0, +1\}$ into a two-state Bernoulli variable $|X| \in \{0, 1\}$ with success probability $p = P(|X| = 1 \mid S = 0)$. Conditioned on $S = 0$, the expected unit-scale daily mean burden is

$$\langle |X| \rangle = 2\left(1 - \frac{1}{n}\right) p_0, \tag{S6}$$

which equals $2(n - 1)/(3n) = 726/1092 \approx 0.665$ for $n = 364$ and $p_0 = 1/3$. Correspondingly, the cumulative unit-scale is:

$$Y = n\langle |X| \rangle = 2(n - 1)p_0 \tag{S7}$$

which for $p_0 = 1/3$ and $n = 364$ evaluates as $Y = 242$.

From the Bernoulli standard deviation $\text{stddev}(|X|) = \sqrt{p(1 - p)}$, the standard error of the cumulative sum $Y = n\langle |X| \rangle$ follows directly from Equation (S3):

$$\text{SE}(Y) = \sqrt{2n\left(1 - \frac{1}{n}\right) p_0 \left[1 - 2\left(1 - \frac{1}{n}\right) p_0\right]}. \tag{S8}$$

Taking the ratio of $Y$ to $\text{SE}(Y)$ yields

$$\frac{Y}{\text{SE}(Y)} = \sqrt{\frac{2n\left(1 - \dfrac{1}{n}\right) p_0}{1 - 2\left(1 - \dfrac{1}{n}\right) p_0}}. \tag{S9}$$

Substituting $p_0 = 1/3$ simplifies this expression to

$$\frac{Y}{\mathrm{SE}(Y)} = \sqrt{2n\,\frac{n-1}{n+2}}, \tag{S10}$$

which for $n = 364$ evaluates to

$$\frac{Y}{\mathrm{SE}(Y)} = R_n = \sqrt{728\,\frac{363}{366}} \approx 26.871, \tag{S11}$$

providing the null hypothesis stated in Main Document Section 1.3.

#### Supplemental Information S2: Averaging techniques

To evaluate aggregate outcomes across the contiguous United States, we distinguish between two non-commuting aggregation orders: *temporal-first* and *spatial-first* averaging. In the *temporal-first* approach, the annual circadian burden $Y_k$ and pairwise differences $\Delta Y_{k,k'}$ are computed independently for each entity — typically each U.S. county— over the 364-day trajectory and subsequently averaged across counties (either unweighted or population-weighted). Because circadian misalignment accumulates locally within an individual residing at a fixed geographic location, the *temporal-first* average represents the physically meaningful population-level burden. Conversely, the *spatial-first* approach averages daily shifts across all $N$ entities prior to temporal accumulation, effectively evaluating the burden of a fictitious “mean county.” Because rectifying and accumulating daily phase shifts is a nonlinear operation, spatial averaging suppresses local trajectory variance and alters the resulting signal-to-noise ratio; we report the *spatial-first* metrics primarily as a diagnostic benchmark illustrating why policy assessments require county-resolved trajectories rather than spatially aggregated solar profiles.

In the spatial-first approach, the aggregate mean and standard error are given by:

$$\langle Y_k \rangle = \sum_{c=1}^{N} w_c\, Y_{c,i,k}, \tag{S1}$$

$$\mathrm{SE}(\langle Y_k \rangle) = \sqrt{\sum_{c=1}^{N} w_c\, \mathrm{SE}(Y_{c,i,k})^2}, \tag{S2}$$

where $w_c$ denotes the spatial weight ($\sum_{c=1}^{N} w_c = 1$). For the unweighted analysis, $w_c = 1/N$, yielding the county-mean annual burden and the root-mean-square county standard error; for the population-weighted analysis, $w_c$ is the population fraction of county $c$.

We note that Equation (S2) defines the square root of the weighted county-level variance and thus retains the characteristic scale of an individual county’s uncertainty. In contrast, the sampling standard error of the aggregate mean $\langle Y_{i,k} \rangle$ across independent realizations would be smaller by up to a factor of $\sqrt{N} \approx 56$ (in the equal-weight limit, or $\sqrt{N_{\mathrm{eff}}} = \left(\sum_{c=1}^{N} w_c^2\right)^{-1/2} \approx 17$ under population weighting). We emphasize that the spatial distribution of U.S. counties is not uniform; therefore, the unweighted analysis is not neutral, as counties cluster in specific regions of the longitude-offset–latitude plane, effectively over-representing areas with higher county density, see Figure S1.

Because $|y_{c,i,k}| \geq 0$, spatial averaging across counties does not artificially cancel out opposite-sign shifts, while smoothing out residual discretization steps in the national aggregate. When evaluating differences between clock policies, however, the daily increments $\Delta y_{c,i,k,k'}$ are signed; consequently, population-weighted averaging cancels opposite-sign regional variations and further smooths discretization steps at the national scale. In some cases, we quantify the temporal uncertainty of the national cumulative difference $\langle Y_{k,k'} \rangle$ directly from the rolling dispersion of the population-weighted daily series:

$$\mathrm{SE}(\langle Y_{i,k} \rangle) = \sqrt{n}\,\mathrm{stddev}(\langle y_{i,k} \rangle), \tag{S3}$$

where $n$ is the effective window length and $\mathrm{stddev}(\langle y_{i,k} \rangle)$ denotes the rolling standard deviation of the spatially aggregated daily burden differences. Because regional cancellations damp national-level fluctuations, this aggregate uncertainty is generally smaller than the population-weighted county-level standard error defined in Eq. (S2).

#### Supplemental Information S3: Geographical coordinates

In our study, we parametrize the longitude $\lambda$ by the solar time offset $t_o$ defined as the difference between $\lambda$ and the standard time meridian longitude $\lambda_t$ scaled by Earth’s angular rotation rate $\Omega = 15\,^\circ\,\mathrm{h}^{-1}$:

$$t_o = \frac{\lambda - \lambda_t}{\Omega}. \tag{S1}$$

The time offset quantifies the interval between local solar culmination and civil clock noon, equivalent to the phase offset between the social clock and the solar clock. Although substantial debate surrounds this offset — often attributing intrinsic biological primacy to the solar clock[2,3]— outside of transition dates both the solar clock and the social clock are locked to the exact same Earth’s rotation period $T = 24\,\mathrm{h}$, which is the sole invariant governing steady-state entrainment in this context. By convention, $t_o$ is negative west of the standard time meridian (where solar culmination lags clock noon) and positive east of it (where solar culmination leads clock noon).

In the analysis of seasonal clocks, a governing geophysical parameter is the winter sunrise local solar time

(WSR), which delays with latitude $\phi$ and historically synchronizes the onset of daily human activity.[4,5] Today, this natural synchronization is increasingly disrupted by artificial lighting, which enables early schedules that incur morning dark exposure—a well-documented hazard to human circadian physiology. Prior work has shown that seasonal clock transitions curb morning dark exposure[6] and that public preferences for seasonal clocks across Europe scale with WSR via work onset times.[7] Consequently, in our study, we parametrize latitude $\phi$ by:

$$\mathrm{WSR}(\phi) = \frac{T}{2} - \frac{\arccos\left(\tan\phi \tan\varepsilon\right)}{\Omega}, \tag{S2}$$

where $\varepsilon = 23.5^\circ$ is Earth's axial tilt, which drives the seasonal cycle. At the equator, $\mathrm{WSR}(0) = T/4 = 6\,\mathrm{h}$, six hours after solar midnight and six hours before solar noon, which also equals the annual mean sunrise time at any latitude. Equation (S2) adopts the standard geometric approximation in which sunrise is defined by the solar center crossing the horizon rather than the upper limb; this neglects atmospheric refraction and finite solar-disc radius so that the relation remains analytically invertible. We use Eq. (S2) solely as a coordinate transformation for map visualization. Although this transformation nonlinearly stretches the latitude axis, it renders the winter terminator rectilinear: contours of constant local winter sunrise time, $\mathrm{WSR}(\phi) - t_o = k$, appear as straight lines in $(t_o, \mathrm{WSR})$ coordinates. We note, however, that Weed's model itself relies on realistic solar positioning.

### Supplemental Information S4: Additional material on the baseline run

Figure S1. Two-dimensional histogram of the 3108 U.S. counties in the catalog on a grid of solar time offset $t_o$ (horizontal axis) versus winter sunrise local solar time WSR (vertical axis), with grid cells of size $90\,\text{s} \times 90\,\text{s}$. The color scale encodes total cell population, while the numeric labels inside each cell indicate the county count. The overlaid box encloses 50 % of the total population. Note that U.S. counties populate only 1562 (51 %) of the cell grids.

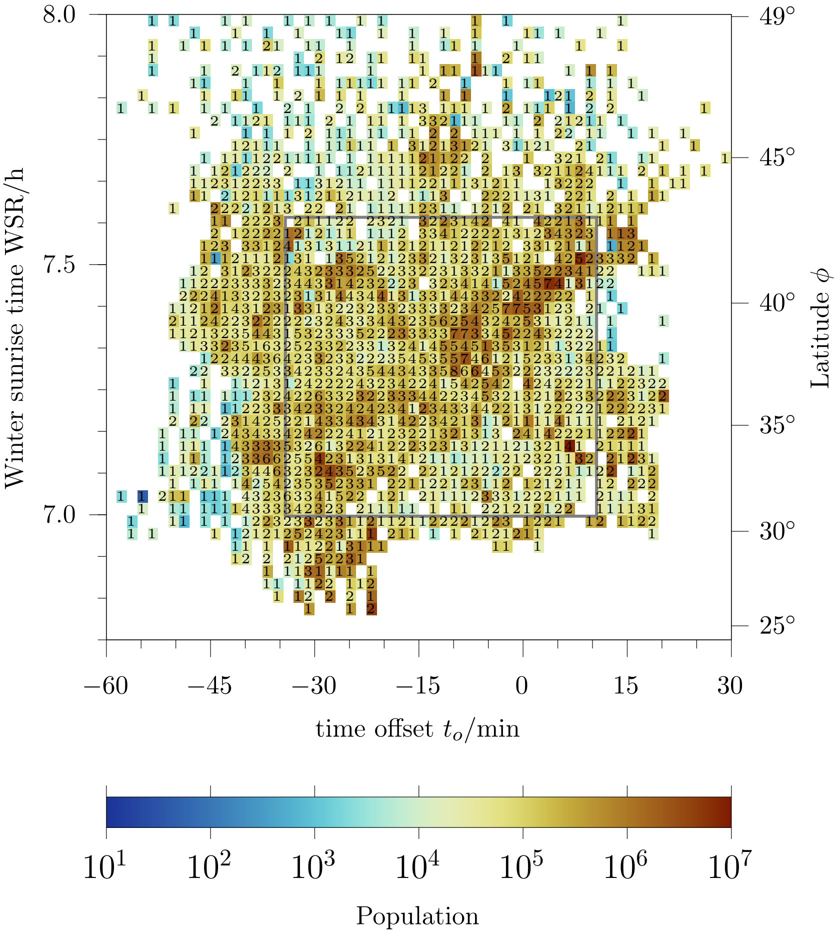

Figure S2. Scatter plots of county annual circadian burden $Y_{c,k}$ and corresponding grid-cell annual circadian burden $Y_{\text{cell},k}$ across the three clock policies (pDST, seasonal clocks, and pST, from left to right). Color encoding indicates the joint rejection outcome of the single-policy stationarity null hypothesis $h_k$ for the county and its enclosing grid cell. Across the three policies, root-mean-square errors RMSE are $0.44\,\mathrm{h\,a^{-1}}$, $0.44\,\mathrm{h\,a^{-1}}$ and $0.45\,\mathrm{h\,a^{-1}}$, mean absolute errors are $0.35\,\mathrm{h\,a^{-1}}$, $0.35\,\mathrm{h\,a^{-1}}$ and $0.36\,\mathrm{h\,a^{-1}}$, and mean biases are $0.005\,\mathrm{h\,a^{-1}}$, $-0.003\,\mathrm{h\,a^{-1}}$ and $-0.002\,\mathrm{h\,a^{-1}}$; the corresponding coefficients of determination $R^2 = 1 - \mathrm{RMSE}^2/\mathrm{var}(Y_{c,k})$ are 0.58, $-0.081$, and $-0.003$. Solid lines denote identity ($y = x$) and dashed lines indicate $\pm$RMSE. Note the effect of the northwestern catastrophe in the leftmost panel.

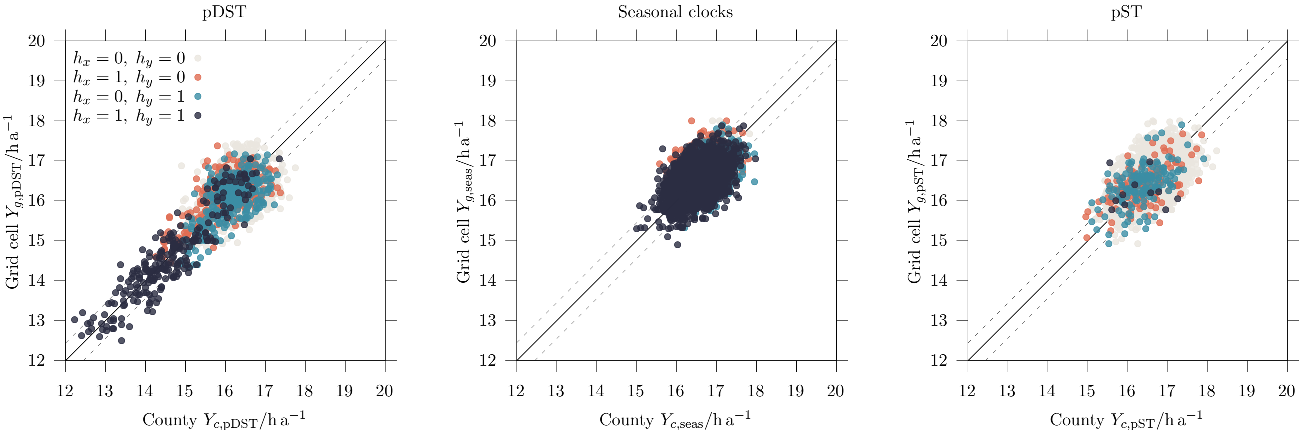

Figure S3. Unweighted (top) and population-weighted (bottom) empirical cumulative distribution functions (eCDFs) of U.S. county annual circadian burdens $Y_k$ (left) and pairwise burden differences $\Delta Y_{k,k'}$ across clock policies (right). The vertical axis gives the fraction of counties (top) or fraction of the population (bottom) with $Y_k \leq x$ (left) or $\Delta Y_{k,k'} \leq x$ (right). In the left panels, eCDF($Y_{\text{pDST}}$) is color-coded by winter sunrise local time (see color bar); its heavy lower tail originates in the Northwestern pinning catastrophe (see Section 3 of the main text). A two-sample Kolmogorov–Smirnov test comparing eCDF($Y_{\text{pST}}$) and eCDF($Y_{\text{seas}}$) does not reject the null hypothesis at the $\alpha = 5\,\%$ significance level ($D = 0.03$, $p = 0.09$), whereas it rejects the null in the population-weighted analysis ($D_w = 0.16$, $p = 7.5 \times 10^{-4}$). See Figure S4 for a pairwise scatter plot of circadian burdens across different clock policies. The corresponding eCDFs for the uniformly spaced grid cells are shown in Fig. S8.

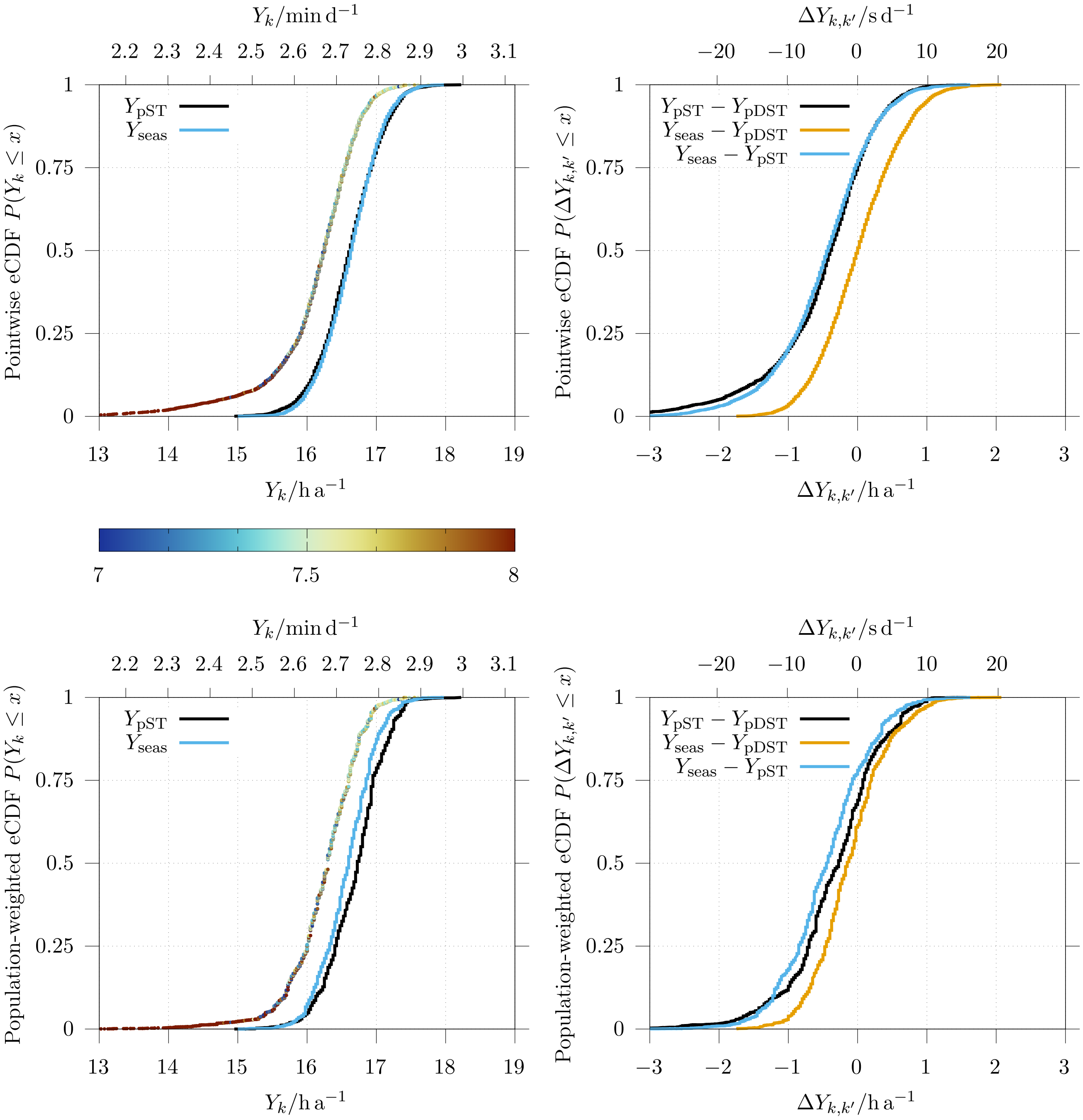

Figure S4. Pairwise scatter plots of county circadian burden $Y_{c,k}$ versus $Y_{c,k'}$ across clock policies: pDST versus seasonal clocks (left), seasonal clocks versus pST (center), and pDST versus pST (right). Color encoding represents the combined hypothesis-test outcome $\mathcal{H} = 3(h_k + 2h_{k'}) + H_{k,k'} + 1$ (see $4 \times 3$ legend in the left panel), combining single-policy stationarity rejections $(h_k, h_{k'}) \in \{0, 1\}^2$ with pairwise difference outcomes $H_{k,k'} \in \{-1, 0, +1\}$; points from some $\mathcal{H}$ outcomes lie underneath overlapping foreground markers. The solid diagonal line denotes identity ($Y_{c,k} = Y_{c,k'}$). Whereas $Y_{c,\text{seas}}$ versus $Y_{c,\text{pST}}$ (center) clusters tightly and symmetrically around the identity line, comparisons involving $Y_{c,\text{pDST}}$ (left and right) exhibit a pronounced downward departure driven by the northwestern depression, alongside a slight overall offset toward $Y_{c,\text{pDST}} < Y_{c,k'}$ excluding that region. See rank plots and stochastic dominance in Figure S3.

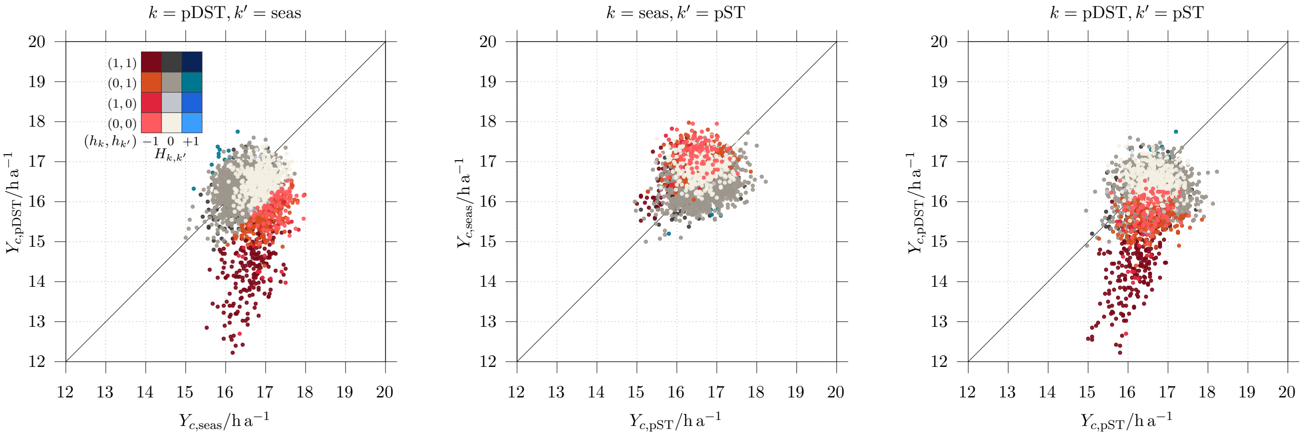

Figure S5. Geographical distribution of hypothesis test outcomes across U.S. counties. Panels show the outcomes of null-hypothesis tests for individual clock policies ($h_{c,k}$, top row), pairwise policy comparisons ($H_{c,k,k'}$, middle row), and their joint bivariate classification ($\mathcal{H}_{c,k,k'}$, bottom row). The bottom row applies a $4 \times 3$ bivariate diverging color scheme encoding all 12 possible outcome combinations of $(h_{c,k}, h_{c,k'}; H_{c,k,k'})$. Panel titles in the top two rows report the percentage of U.S. counties falling into each outcome category. Complete $4 \times 3$ contingency tables, including both county-level and population-weighted percentages, are provided in Table S4.

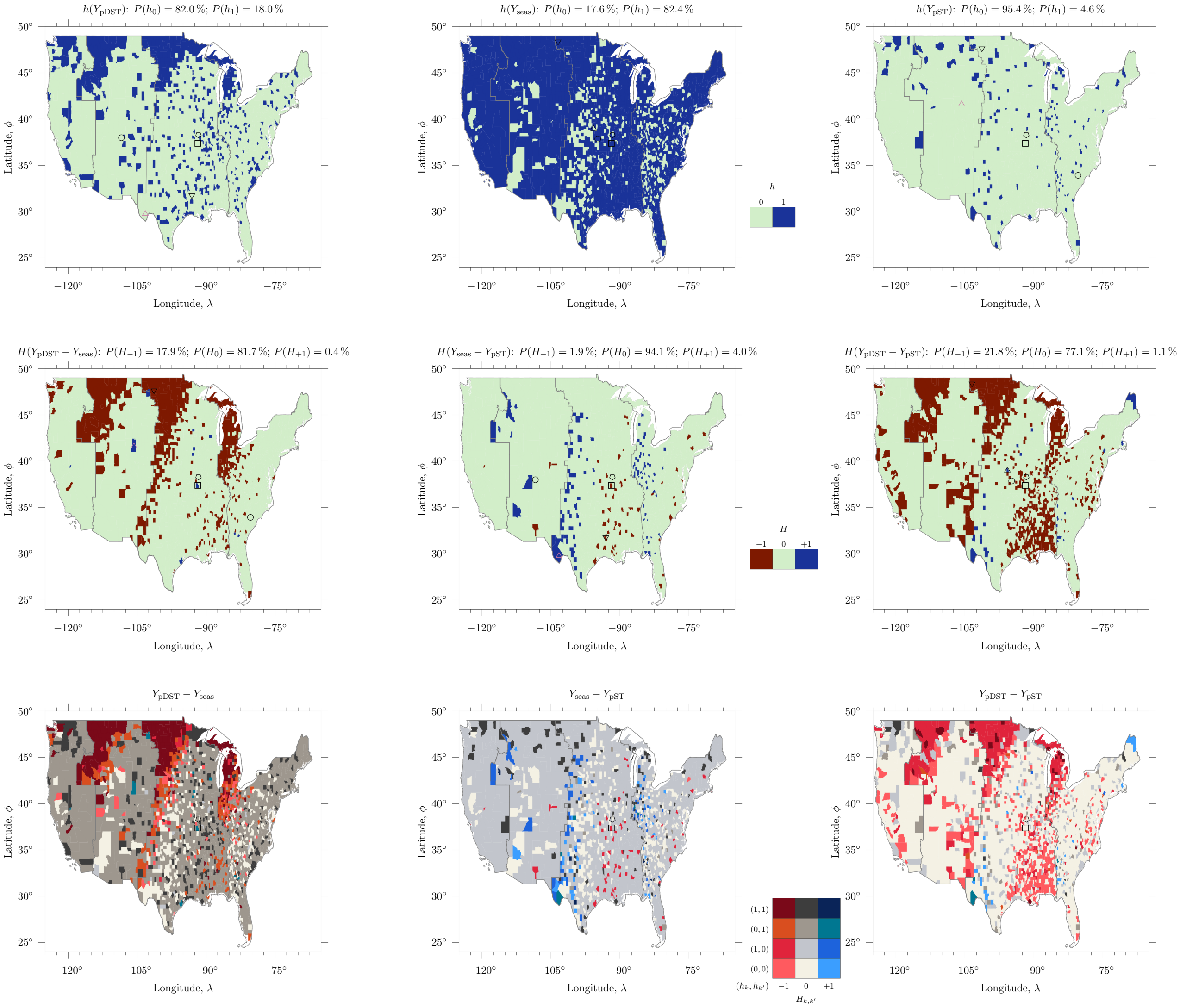

Figure S6. Standard errors for the yearly circadian burden per clock policy (top) and for the differences across clock policies (bottom). The color scales span from $45\,\mathrm{s\,d^{-1}}$ to $85\,\mathrm{s\,d^{-1}}$ (top) and $30\,\mathrm{s\,d^{-1}}$ to $70\,\mathrm{s\,d^{-1}}$ (bottom). The polygon encloses the U.S. counties in the catalog, while the open pentagon and open square mark the unweighted and population-weighted county centroids, respectively. The diagonal lines indicate winter sunrise local times of 07:00 and 08:00.

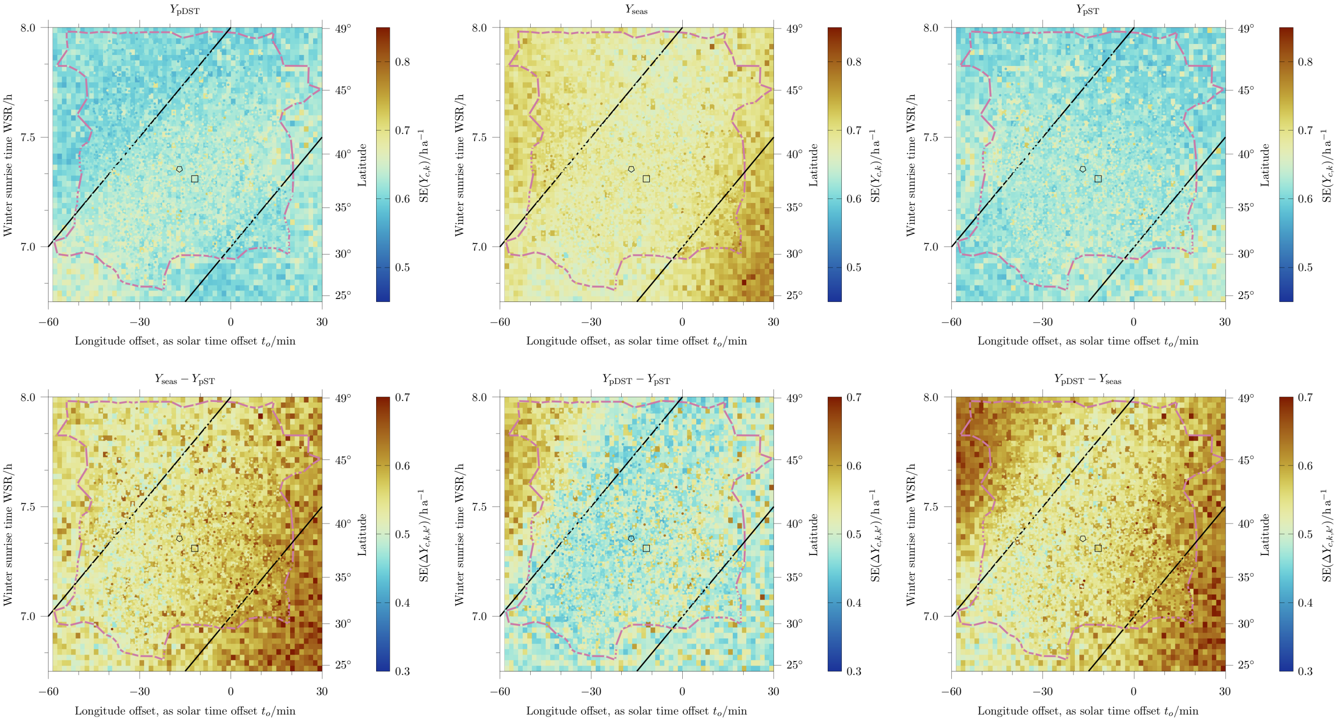

Figure S7. Standardized ratios $Y_{c,k}/\mathrm{SE}(Y_{c,k})$ (top) and $\Delta Y_{c,k,k'}/\mathrm{SE}(\Delta Y_{c,k,k'})$ (bottom). Color scales are centered on the null-hypothesis values $R_n = 26.871$ (top) and 0 (bottom), spanning $\pm 3$ units around each center; the corresponding 95 % confidence intervals lie within the color-scale limits at $[25.050, 28.979]$ (top) and $[-1.967, 1.967]$ (bottom). The polygon encloses the U.S. counties in the catalog, while the open pentagon and open square mark the unweighted and population-weighted county centroids, respectively. The diagonal lines indicate winter sunrise local times of 07:00 and 08:00.

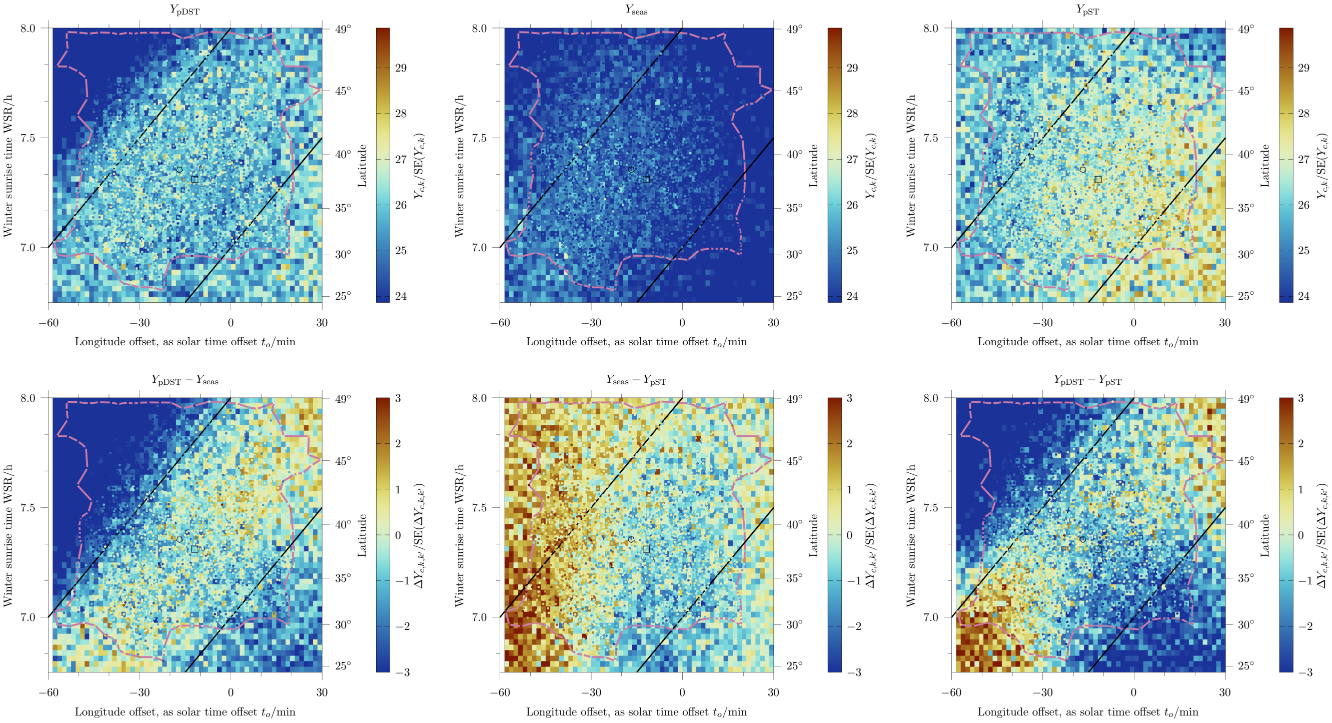

Table S1. Summary table with population weighted averages of circadian burden per clock policy in the 3108 U.S. counties and differences across clock policies. See Table S3, Table S7 and Table S9 for detailed values for each experiment.

| Experiment | | $Y_k/\mathrm{h\,a^{-1}}$ | | | $\Delta Y_{k,k'}/\mathrm{h\,a^{-1}}$ | |
|---|---|---|---|---|---|---|
| | $Y_{\mathrm{pDST}}$ | $Y_{\mathrm{seas}}$ | $Y_{\mathrm{pST}}$ | $\Delta Y_{\mathrm{pDST,seas}}$ | $\Delta Y_{\mathrm{seas,pST}}$ | $\Delta Y_{\mathrm{pDST,pST}}$ |
| | 8-to-4 | | 9-to-5 | | | |
| Normal (9–5) | $16.25 \pm 0.63$ | $16.58 \pm 0.69$ | $16.70 \pm 0.63$ | $-0.34 \pm 0.56$ | $-0.11 \pm 0.56$ | $-0.45 \pm 0.49$ |
| Untilted | $15.51 \pm 0.60$ | $16.63 \pm 0.71$ | $16.71 \pm 0.63$ | $-1.12 \pm 0.60$ | $-0.08 \pm 0.60$ | $-1.20 \pm 0.48$ |
| | 10-to-6 | | | | | |
| Contrarian | $16.52 \pm 0.62$ | $18.37 \pm 0.72$ | $16.70 \pm 0.63$ | $-1.85 \pm 0.58$ | $1.67 \pm 0.58$ | $-0.18 \pm 0.50$ |

Table S2. Summary table with county-level mean and standard deviation of circadian burden per clock policy in the 3018 U.S. counties and differences across clock policies. See Table S3, Table S7 and Table S9 for detailed values for each experiment.

| Experiment | | $Y_k/\mathrm{h\,a^{-1}}$ | | | $\Delta Y_{k,k'}/\mathrm{h\,a^{-1}}$ | |
|---|---|---|---|---|---|---|
| | $Y_{\mathrm{pDST}}$ | $Y_{\mathrm{seas}}$ | $Y_{\mathrm{pST}}$ | $\Delta Y_{\mathrm{pDST,seas}}$ | $\Delta Y_{\mathrm{seas,pST}}$ | $\Delta Y_{\mathrm{pDST,pST}}$ |
| | 8-to-4 | | 9-to-5 | | | |
| Normal (9–5) | $16.12 \pm 0.68$ | $16.63 \pm 0.42$ | $16.61 \pm 0.45$ | $-0.50 \pm 0.78$ | $0.02 \pm 0.58$ | $-0.48 \pm 0.70$ |
| Untilted | $15.61 \pm 0.60$ | $16.64 \pm 0.47$ | $16.60 \pm 0.64$ | $-1.03 \pm 0.67$ | $0.04 \pm 0.64$ | $-0.99 \pm 0.98$ |
| | 10-to-6 | | | | | |
| Contrarian | $16.47 \pm 0.96$ | $18.24 \pm 0.65$ | $16.61 \pm 0.45$ | $-1.76 \pm 0.78$ | $1.63 \pm 0.52$ | $-0.14 \pm 0.89$ |

Table S3. Average annual circadian burdens and pairwise differences across clock policies in the 3108 contiguous U.S. counties. In the *temporal-first* approach, burdens and differences are evaluated first for each county and then averaged across counties using population-weighted (PW) or unweighted (U) means. In the *spatial-first* approach, absolute daily shifts are averaged first across counties (PW or U), from which the annual burdens and differences are then computed. The county mean/SD rows report the unweighted mean and standard deviation across the county-level distribution. Test statistics, $Y/\mathrm{SE}(Y)$ or $\Delta Y/\mathrm{SE}(\Delta Y)$, are reported in parentheses; blue ink denotes rejection of the corresponding null hypothesis at the 95 % confidence level ($\alpha = 0.05$).

| Method | Step | Size | $Y_{\mathrm{pDST}}$ | $Y_{\mathrm{seas}}$ | $Y_{\mathrm{pST}}$ | $Y_{\mathrm{pDST}} - Y_{\mathrm{seas}}$ | $Y_{\mathrm{seas}} - Y_{\mathrm{pST}}$ | $Y_{\mathrm{pDST}} - Y_{\mathrm{pST}}$ |
| --- | --- | --- | --- | --- | --- | --- | --- | --- |
| | $\delta$ | $N$ | $\mathrm{h\,a^{-1}}$ | $\mathrm{h\,a^{-1}}$ | $\mathrm{h\,a^{-1}}$ | $\mathrm{h\,a^{-1}}$ | $\mathrm{h\,a^{-1}}$ | $\mathrm{h\,a^{-1}}$ |
| PW, temporal-1st | 90 s | 3108 | $16.25 \pm 0.63$ | $16.58 \pm 0.69$ | $16.70 \pm 0.63$ | $-0.34 \pm 0.56$ | $-0.11 \pm 0.56$ | $-0.45 \pm 0.49$ |
| | | | (25.86) | (24.16) | (26.58) | $(-0.60)$ | $(-0.20)$ | $(-0.91)$ |
| U, temporal-1st | | | $16.12 \pm 0.63$ | $16.63 \pm 0.68$ | $16.61 \pm 0.63$ | $-0.50 \pm 0.56$ | $0.02 \pm 0.56$ | $-0.48 \pm 0.49$ |
| | | | (25.71) | (24.29) | (26.51) | $(-0.90)$ | (0.03) | $(-0.98)$ |
| PW, spatial-1st | | | $15.66 \pm 0.56$ | $16.00 \pm 0.62$ | $16.21 \pm 0.55$ | $-0.34 \pm 0.28$ | $-0.22 \pm 0.29$ | $-0.56 \pm 0.09$ |
| | | | (28.15) | (25.80) | (29.35) | $(-1.21)$ | $(-0.74)$ | $(-6.18)$ |
| U, spatial-1st | | | $15.54 \pm 0.55$ | $16.04 \pm 0.62$ | $16.10 \pm 0.55$ | $-0.50 \pm 0.27$ | $-0.06 \pm 0.28$ | $-0.56 \pm 0.07$ |
| | | | (28.17) | (25.86) | (29.18) | $(-1.88)$ | $(-0.21)$ | $(-7.73)$ |
| County mean/sd | | | $16.12 \pm 0.68$ | $16.63 \pm 0.42$ | $16.61 \pm 0.45$ | $-0.50 \pm 0.78$ | $0.02 \pm 0.58$ | $-0.48 \pm 0.70$ |

Table S4. Contingency tables for the hypothesis tests in the main experiment across the 3108 contiguous U.S. counties (see Figure 3 for the corresponding spatial maps). Each block reports county counts ($N$), county shares (%), and population shares (Pop.) cross-classified by the single-policy random-walk bridge test $h \in \{0, 1\}$ (rows; $h = 0$ sustains, $h = 1$ rejects) and the signed pairwise-difference test $H \in \{-1, 0, +1\}$ (columns). Top: $h(Y_{\text{pDST}})$ versus $H(Y_{\text{pDST}} - Y_{\text{seas}})$; middle: $h(Y_{\text{pST}})$ versus $H(Y_{\text{seas}} - Y_{\text{pST}})$; bottom: $h(Y_{\text{pST}})$ versus $H(Y_{\text{pDST}} - Y_{\text{pST}})$.

| $Y_{\text{pDST}} - Y_{\text{seas}} \rightarrow$ | $H = -1$ | | | $H = 0$ | | | $H = +1$ | | | Marginal | | |
|---|---|---|---|---|---|---|---|---|---|---|---|---|
| $(h_{\text{pDST}}, h_{\text{seas}}) \downarrow$ | $N$ | % | Pop. | $N$ | % | Pop. | $N$ | % | Pop. | $N$ | % | Pop. |
| Neither $(0, 0)$ | 93 | 2.99% | 1.65% | 391 | 12.58% | 11.75% | 0 | 0.00% | 0.00% | 484 | 15.57% | 13.40% |
| First only $(1, 0)$ | 28 | 0.90% | 0.32% | 36 | 1.16% | 0.80% | 0 | 0.00% | 0.00% | 64 | 2.06% | 1.12% |
| Second only $(0, 1)$ | 209 | 6.72% | 5.46% | 1845 | 59.36% | 68.47% | 11 | 0.35% | 0.21% | 2065 | 66.44% | 74.14% |
| Both $(1, 1)$ | 227 | 7.30% | 3.55% | 268 | 8.62% | 7.79% | 0 | 0.00% | 0.00% | 495 | 15.93% | 11.35% |
| Marginal | 557 | 17.92% | 10.97% | 2540 | 81.72% | 88.81% | 11 | 0.35% | 0.21% | 3108 | 100.00% | 100.00% |
| $Y_{\text{seas}} - Y_{\text{pST}} \rightarrow$ | $H = -1$ | | | $H = 0$ | | | $H = +1$ | | | Marginal | | |
| $(h_{\text{seas}}, h_{\text{pST}}) \downarrow$ | $N$ | % | Pop. | $N$ | % | Pop. | $N$ | % | Pop. | $N$ | % | Pop. |
| Neither $(0, 0)$ | 1 | 0.03% | 0.02% | 468 | 15.06% | 12.73% | 48 | 1.54% | 0.61% | 517 | 16.63% | 13.36% |
| First only $(1, 0)$ | 59 | 1.90% | 1.99% | 2327 | 74.87% | 79.98% | 61 | 1.96% | 0.79% | 2447 | 78.73% | 82.75% |
| Second only $(0, 1)$ | 0 | 0.00% | 0.00% | 25 | 0.80% | 1.11% | 6 | 0.19% | 0.04% | 31 | 1.00% | 1.15% |
| Both $(1, 1)$ | 0 | 0.00% | 0.00% | 104 | 3.35% | 2.49% | 9 | 0.29% | 0.25% | 113 | 3.64% | 2.73% |
| Marginal | 60 | 1.93% | 2.00% | 2924 | 94.08% | 96.31% | 124 | 3.99% | 1.69% | 3108 | 100.00% | 100.00% |
| $Y_{\text{pDST}} - Y_{\text{pST}} \rightarrow$ | $H = -1$ | | | $H = 0$ | | | $H = +1$ | | | Marginal | | |
| $(h_{\text{pDST}}, h_{\text{pST}}) \downarrow$ | $N$ | % | Pop. | $N$ | % | Pop. | $N$ | % | Pop. | $N$ | % | Pop. |
| Neither $(0, 0)$ | 400 | 12.87% | 14.42% | 2021 | 65.03% | 69.67% | 27 | 0.87% | 0.59% | 2448 | 78.76% | 84.68% |
| First only $(1, 0)$ | 239 | 7.69% | 3.51% | 275 | 8.85% | 7.87% | 2 | 0.06% | 0.05% | 516 | 16.60% | 11.43% |
| Second only $(0, 1)$ | 13 | 0.42% | 0.14% | 84 | 2.70% | 2.61% | 4 | 0.13% | 0.10% | 101 | 3.25% | 2.86% |
| Both $(1, 1)$ | 27 | 0.87% | 0.67% | 16 | 0.51% | 0.36% | 0 | 0.00% | 0.00% | 43 | 1.38% | 1.03% |
| Marginal | 679 | 21.85% | 18.73% | 2396 | 77.09% | 80.52% | 33 | 1.06% | 0.75% | 3108 | 100.00% | 100.00% |

Figure S8. Empirical cumulative distribution functions (CDFs) of the annual circadian burden $Y_k$ across the 3060 uniformly spaced grid cells (left) and pairwise burden differences $\Delta Y_{k,k'}$ between clock policies (right). Because cells are weighted uniformly, the vertical axis in both the top and bottom panels directly gives the fraction of cells with $Y_k \leq x$ (left) or $\Delta Y_{k,k'} \leq x$ (right). Compare with Fig. S3 for the corresponding U.S. county-level CDFs.

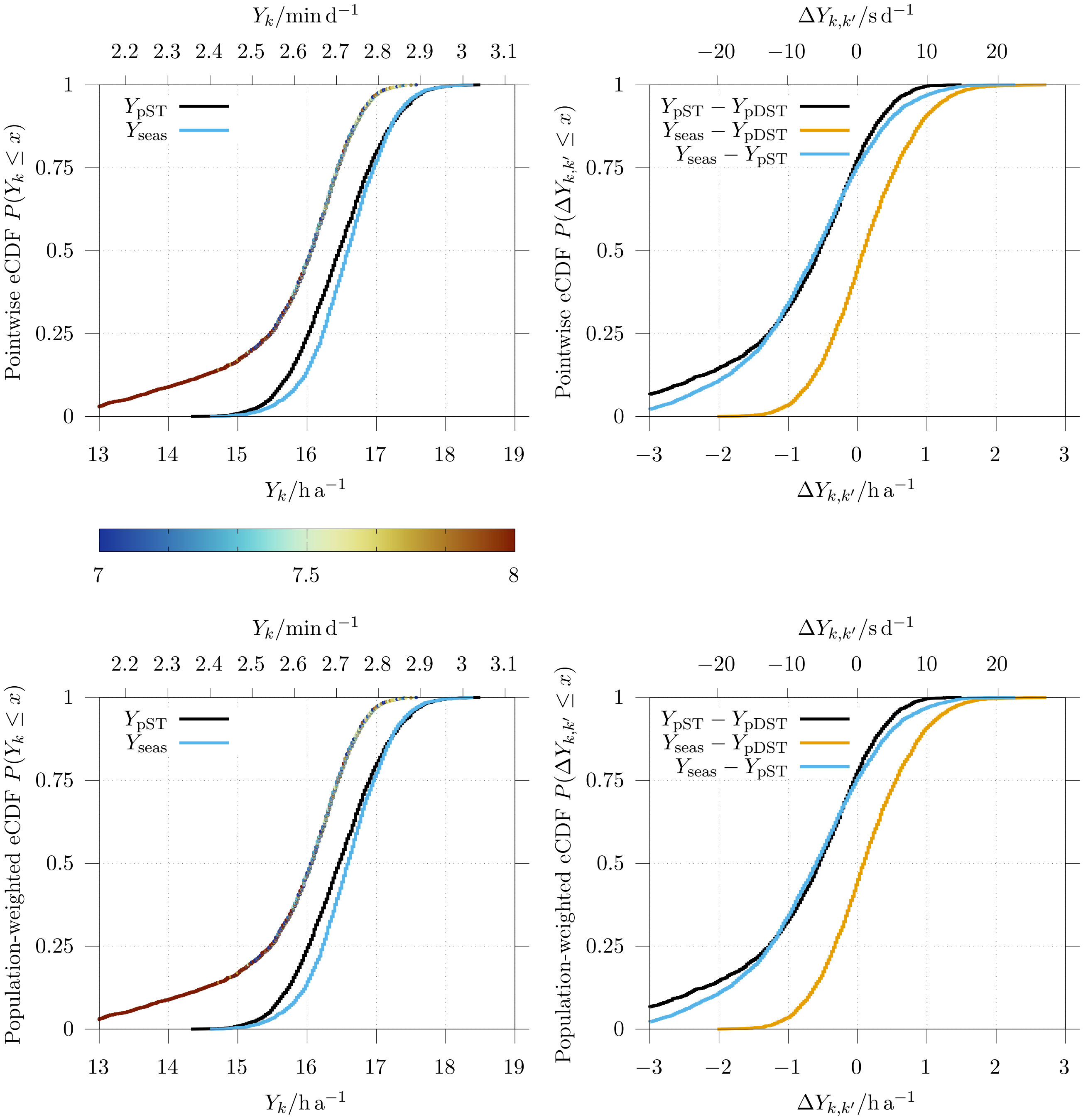

Table S5. Average annual circadian burdens and pairwise differences across clock policies in the 3060 uniformly-spaced cells. In the *temporal-first* approach, burdens and differences are evaluated first for each cell and then averaged across cells. In the *spatial-first* approach, absolute daily shifts are averaged first across counties (PW or U), from which the annual burdens and differences are then computed. The county mean/SD rows report the unweighted mean and standard deviation across the county-level distribution. Test statistics, $Y/\mathrm{SE}(Y)$ or $\Delta Y/\mathrm{SE}(\Delta Y)$, are reported in parentheses; blue ink denotes rejection of the corresponding null hypothesis at the 95 % confidence level ($\alpha = 0.05$).

| Method | Step | Size | $Y_{\mathrm{pDST}}$ | $Y_{\mathrm{seas}}$ | $Y_{\mathrm{pST}}$ | $Y_{\mathrm{pDST}} - Y_{\mathrm{seas}}$ | $Y_{\mathrm{seas}} - Y_{\mathrm{pST}}$ | $Y_{\mathrm{pDST}} - Y_{\mathrm{pST}}$ |
| --- | --- | --- | --- | --- | --- | --- | --- | --- |
| | $\delta$ | $N$ | $\mathrm{h\,a^{-1}}$ | $\mathrm{h\,a^{-1}}$ | $\mathrm{h\,a^{-1}}$ | $\mathrm{h\,a^{-1}}$ | $\mathrm{h\,a^{-1}}$ | $\mathrm{h\,a^{-1}}$ |
| PW, temporal-1st | 90 s | 3060 | $15.77 \pm 0.62$ | $16.58 \pm 0.69$ | $16.46 \pm 0.62$ | $-0.81 \pm 0.57$ | $0.12 \pm 0.57$ | $-0.69 \pm 0.50$ |
| | | | (25.30) | (23.93) | (26.37) | $(-1.41)$ | (0.21) | $(-1.37)$ |
| U, temporal-1st | | | $15.77 \pm 0.62$ | $16.58 \pm 0.69$ | $16.46 \pm 0.62$ | $-0.81 \pm 0.57$ | $0.12 \pm 0.57$ | $-0.69 \pm 0.50$ |
| | | | (25.30) | (23.93) | (26.37) | $(-1.41)$ | (0.21) | $(-1.37)$ |
| PW, spatial-1st | | | $15.18 \pm 0.54$ | $16.00 \pm 0.62$ | $15.96 \pm 0.54$ | $-0.82 \pm 0.29$ | $0.04 \pm 0.29$ | $-0.78 \pm 0.06$ |
| | | | (28.21) | (25.63) | (29.34) | $(-2.85)$ | (0.13) | $(-13.25)$ |
| U, spatial-1st | | | $15.18 \pm 0.54$ | $16.00 \pm 0.62$ | $15.96 \pm 0.54$ | $-0.82 \pm 0.29$ | $0.04 \pm 0.29$ | $-0.78 \pm 0.06$ |
| | | | (28.21) | (25.63) | (29.34) | $(-2.85)$ | (0.13) | $(-13.25)$ |
| County mean/sd | | | $15.77 \pm 1.03$ | $16.58 \pm 0.55$ | $16.46 \pm 0.63$ | $-0.81 \pm 1.10$ | $0.12 \pm 0.65$ | $-0.69 \pm 0.99$ |

| $Y_{\mathrm{pDST}} - Y_{\mathrm{seas}} \rightarrow$ | $H = -1$ | | | $H = 0$ | | | $H = +1$ | | | Marginal | | |
|---|---|---|---|---|---|---|---|---|---|---|---|---|
| $Y_{\mathrm{pDST}} \downarrow$ | $N$ | % | Pop. | $N$ | % | Pop. | $N$ | % | Pop. | $N$ | % | Pop. |
| Sustains ($h = 0$) | 334 | 10.92% | 10.92% | 1858 | 60.72% | 60.72% | 6 | 0.20% | 0.20% | 2198 | 71.83% | 71.83% |
| Rejects ($h = 1$) | 552 | 18.04% | 18.04% | 309 | 10.10% | 10.10% | 1 | 0.03% | 0.03% | 862 | 28.17% | 28.17% |
| Marginal | 886 | 28.95% | 28.95% | 2167 | 70.82% | 70.82% | 7 | 0.23% | 0.23% | 3060 | 100.00% | 100.00% |
| $Y_{\mathrm{seas}} - Y_{\mathrm{pST}} \rightarrow$ | $H = -1$ | | | $H = 0$ | | | $H = +1$ | | | Marginal | | |
| $Y_{\mathrm{pST}} \downarrow$ | $N$ | % | Pop. | $N$ | % | Pop. | $N$ | % | Pop. | $N$ | % | Pop. |
| Sustains ($h = 0$) | 55 | 1.80% | 1.80% | 2565 | 83.82% | 83.82% | 206 | 6.73% | 6.73% | 2826 | 92.35% | 92.35% |
| Rejects ($h = 1$) | 0 | 0.00% | 0.00% | 199 | 6.50% | 6.50% | 35 | 1.14% | 1.14% | 234 | 7.65% | 7.65% |
| Marginal | 55 | 1.80% | 1.80% | 2764 | 90.33% | 90.33% | 241 | 7.88% | 7.88% | 3060 | 100.00% | 100.00% |
| $Y_{\mathrm{pDST}} - Y_{\mathrm{pST}} \rightarrow$ | $H = -1$ | | | $H = 0$ | | | $H = +1$ | | | Marginal | | |
| $Y_{\mathrm{pST}} \downarrow$ | $N$ | % | Pop. | $N$ | % | Pop. | $N$ | % | Pop. | $N$ | % | Pop. |
| Sustains ($h = 0$) | 981 | 32.06% | 32.06% | 1759 | 57.48% | 57.48% | 86 | 2.81% | 2.81% | 2826 | 92.35% | 92.35% |
| Rejects ($h = 1$) | 84 | 2.75% | 2.75% | 133 | 4.35% | 4.35% | 17 | 0.56% | 0.56% | 234 | 7.65% | 7.65% |
| Marginal | 1065 | 34.80% | 34.80% | 1892 | 61.83% | 61.83% | 103 | 3.37% | 3.37% | 3060 | 100.00% | 100.00% |

Table S6. Contingency tables for the hypothesis tests in the uniformly spaced grid with 3060 cells (see Main Document Figure 3 for the corresponding spatial maps). Each block reports county counts ($N$), county shares (%), and population shares (Pop.) cross-classified by the single-policy random-walk bridge test $h \in \{0, 1\}$ (rows; $h = 0$ sustains, $h = 1$ rejects) and the signed pairwise-difference test $H \in \{-1, 0, +1\}$ (columns). Top: $h(Y_{\mathrm{pDST}})$ versus $H(Y_{\mathrm{pDST}} - Y_{\mathrm{seas}})$; middle: $h(Y_{\mathrm{pST}})$ versus $H(Y_{\mathrm{seas}} - Y_{\mathrm{pST}})$; bottom: $h(Y_{\mathrm{pST}})$ versus $H(Y_{\mathrm{pDST}} - Y_{\mathrm{pST}})$.

### Supplemental Information S5: The contrarian experiment

In the contrarian experiment the seasonal clocks operate in *contrarian* mode: clocks are delayed in spring (spring backwards) and advanced in autumn (autumn forward) losing track of sunrise and keeping track of sunset. In plain words, clocks in Chicago are set to Central Time (autumn and winter, as usual) and to Mountain Time in spring-summer, instead of to the usual Eastern time (known as Central Daylight Saving Time).

A minus sign is added to light diets “-pDST” (permanent “daylight wasting time” or “night saving time” since sunset local time variability is shortened) and “-seas” (seasonal contrarian clocks) conforming $Y_{-\text{seas}}$ and $Y_{-\text{pDST}}$. This experiment inherits data from the baseline run for the Standard Time light diet. Note that the order of the light diets in panels and tables is reversed since now pST is advanced (not delayed) relative to -pDST.

Figure S9. Contrarian experiment: the yearly circadian burden per clock policy (top) and differences across clock policies (bottom). The outer polygon encloses the U.S. counties in the catalog, while the open pentagon and open square mark the unweighted and population-weighted county centroids, respectively. The diagonal lines indicate winter sunrise local times of 07:00 and 08:00.

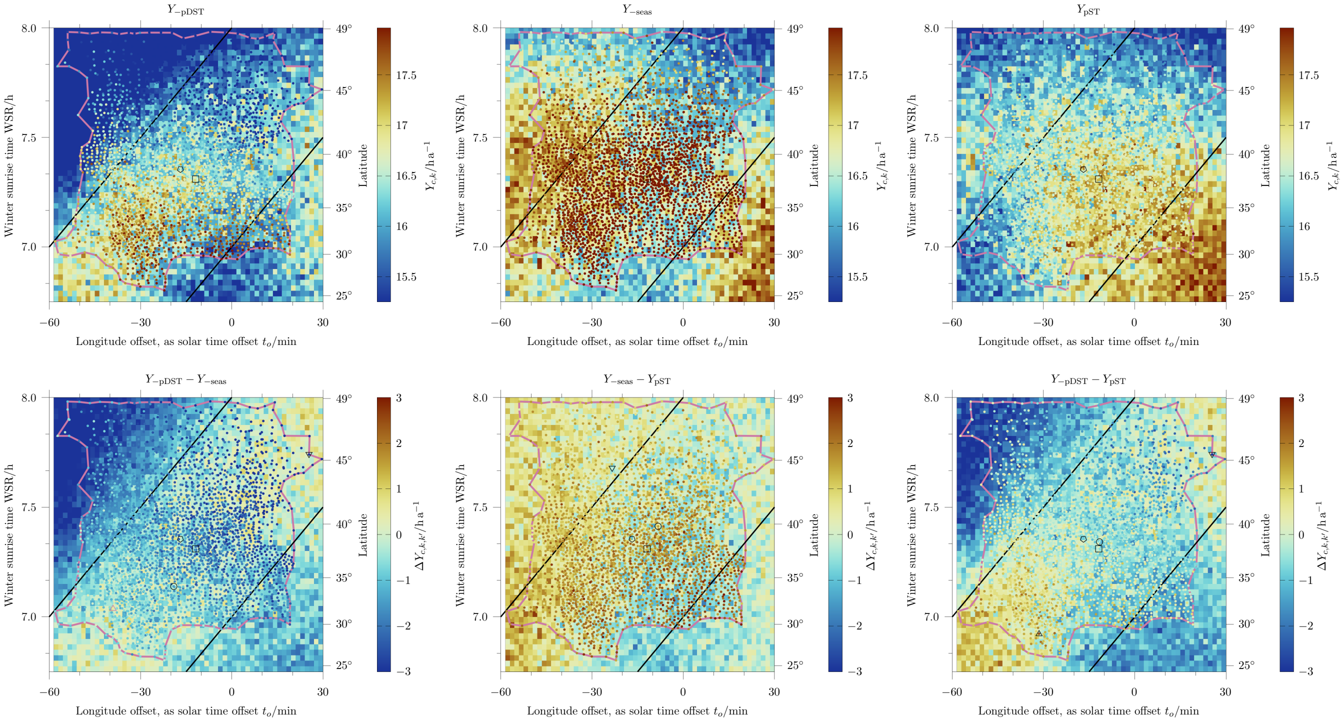

Figure S10. Outcomes of the test hypotheses $h_{c,k}$ (top), $H_{c,k,k'}$ (middle) and $\mathcal{H}_{c,k,k'}$ (bottom) for the contrarian experiment (solid circles, foreground) and the uniformly spaced cells in normal seasonal clocks (cells, background)

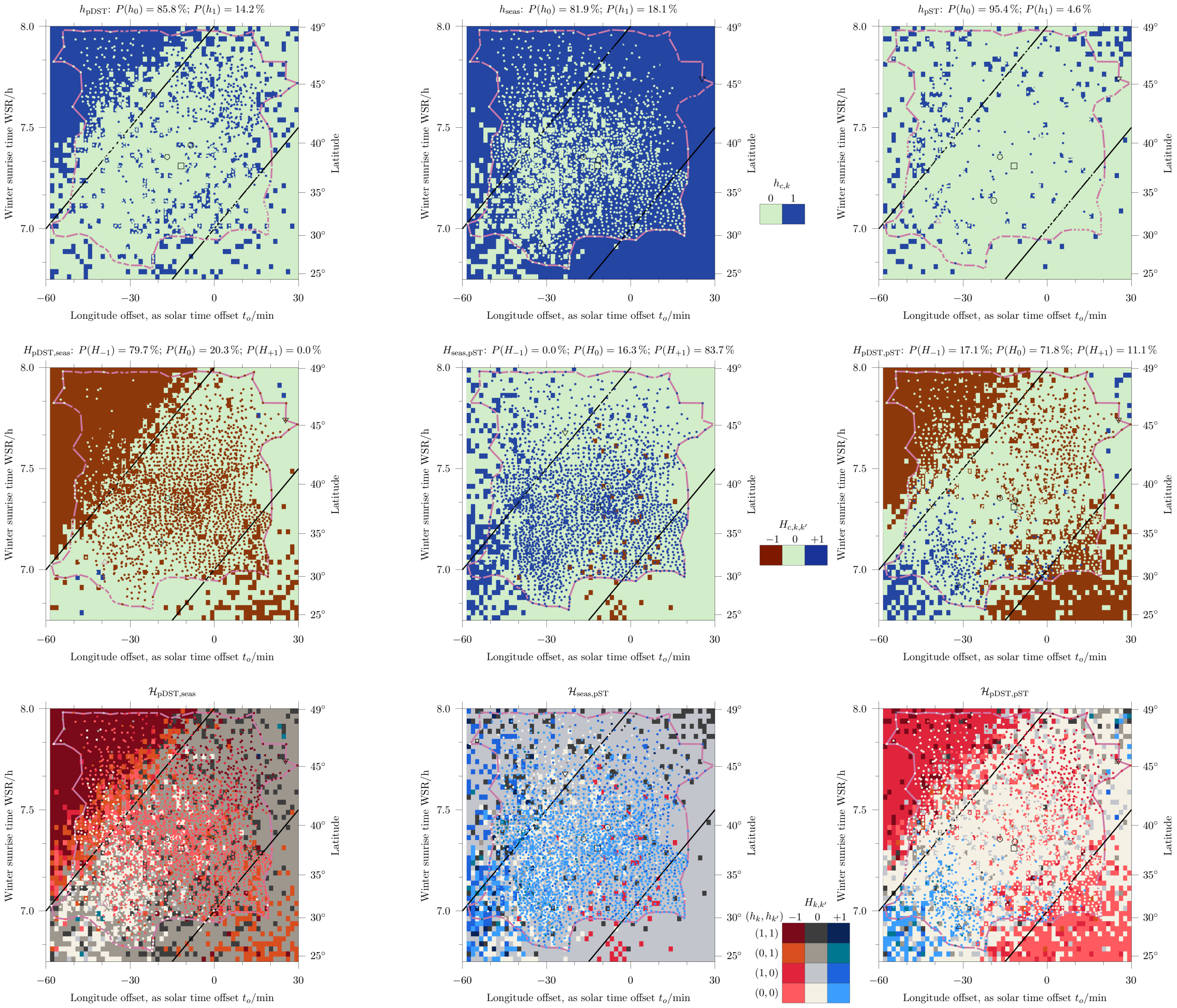

Figure S11. *Contrarian experiment:* Unweighted (top) and population-weighted (bottom) empirical cumulative distribution functions (eCDFs) of U.S. county annual circadian burdens $Y_k$ (left) and pairwise burden differences $\Delta Y_{k,k'}$ across clock policies (right) in the contrarian experiment where DST is one hour behind (not ahead) Standard Time. The vertical axis gives the fraction of counties (top) or fraction of the population (bottom) with $Y_k \leq x$ (left) or $\Delta Y_{k,k'} \leq x$ (right). In the left panels, eCDF($Y_{\text{pDST}}$) is color-coded by winter sunrise local time (see color bar). Kolmogorov-Smirnov normality test does not reject the null hypothesis for $Y_{-\text{seas}}$ ($p = 0.8, D = 0.016$), and rejects the null for $Y_{-\text{pDST}}$ ($p < 0.001, D = 0.06$), due to a pinning effect associated with evening darkness, see Figure S15. Unlike the normal eCDF see Figure S3, the contrarian experiment results in the stochastic dominance $Y_{\text{pST}} \preceq Y_{\text{seas}}$ ($D_{<} = 0.9, D_{>} = 0$) with a difference close to $2\,\text{h a}^{-1}$. There is not stochastic dominance for the pair $Y_{\text{pST}}, Y_{\text{pDST}}$ ($D_{>} = 0.16, D_{<} = 0.20$ as one eCDF crosses the other.

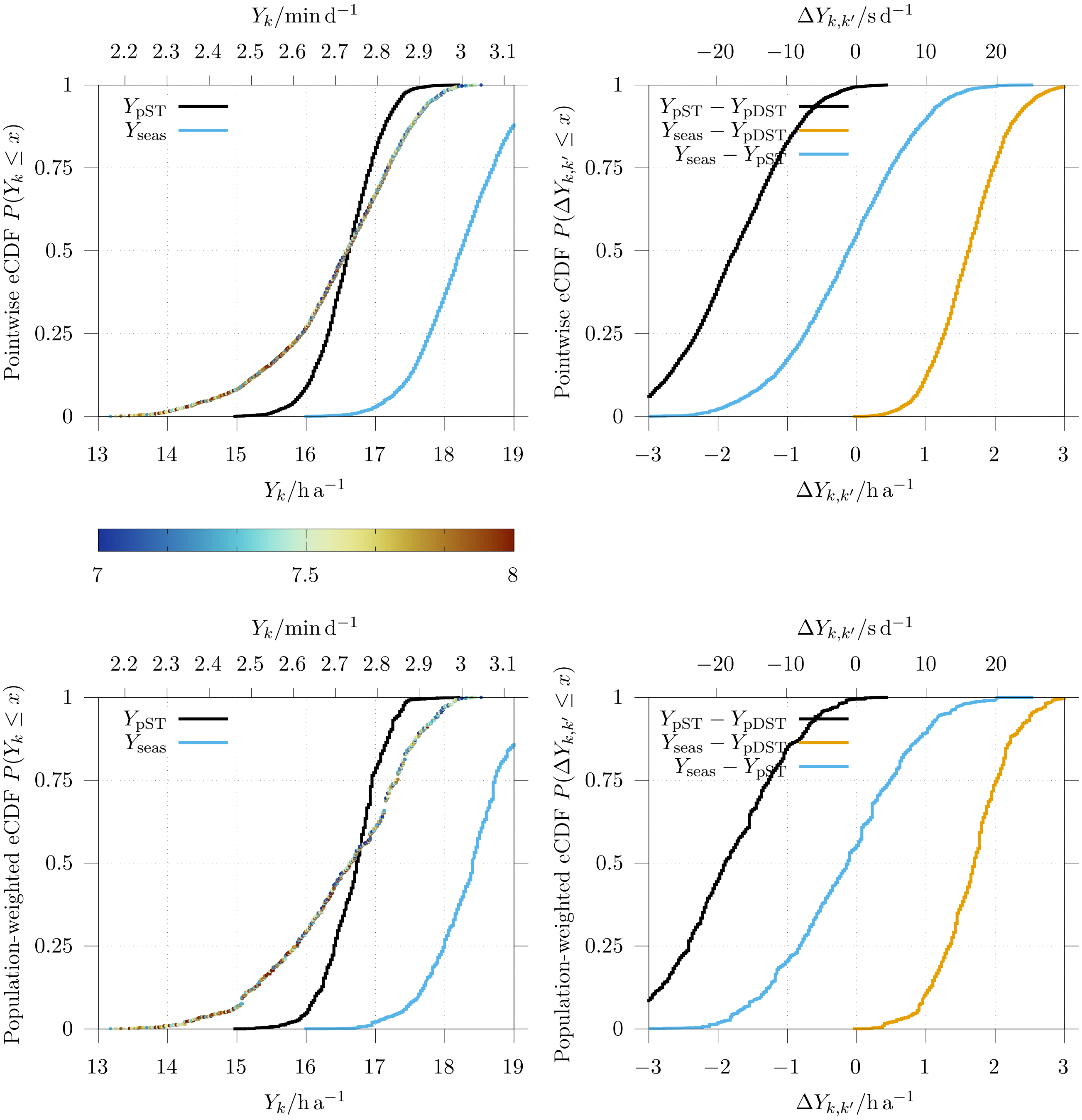

Figure S12. Scatter plots comparing county annual circadian burden $Y_{c,k}$ between the baseline and contrarian experiments for pDST vs. −pDST (left) and seasonal clocks vs. contrarian seasonal clocks (middle); the right panel displays the identity relation for reference. Point colors indicate the joint rejection outcome of the single-policy stationarity null hypothesis $h_k$ across the baseline and contrarian regimes. Across the left and middle panels, root-mean-square errors (RMSE) are $1.05\,\mathrm{h\,a^{-1}}$ and $1.77\,\mathrm{h\,a^{-1}}$, mean absolute errors (MAE) are $0.85\,\mathrm{h\,a^{-1}}$ and $1.61\,\mathrm{h\,a^{-1}}$, and mean biases are $0.34\,\mathrm{h\,a^{-1}}$ and $-1.60\,\mathrm{h\,a^{-1}}$, yielding coefficients of determination $R^2 = 1 - \mathrm{RMSE}^2/\mathrm{var}(Y_{c,k})$ of $-1.39$ and $-16.65$, respectively. Solid lines denote identity ($y = x$) and dashed lines indicate $\pm$RMSE. The left panel captures the scatter across a 2 h shift in time offset, from $+1$ h (pDST) to $-1$ h (−pDST), revealing depressions in both the northwest ($Y_{\mathrm{pDST}}$, morning darkness) and northeast ($Y_{-\mathrm{pDST}}$, evening darkness) quadrants. In contrast, the middle panel shows $Y_{-\mathrm{seas}} > Y_{\mathrm{seas}}$ across nearly all counties and therefore the stochastic dominance $Y_{\mathrm{seas}} \preceq Y_{-\mathrm{seas}}$.

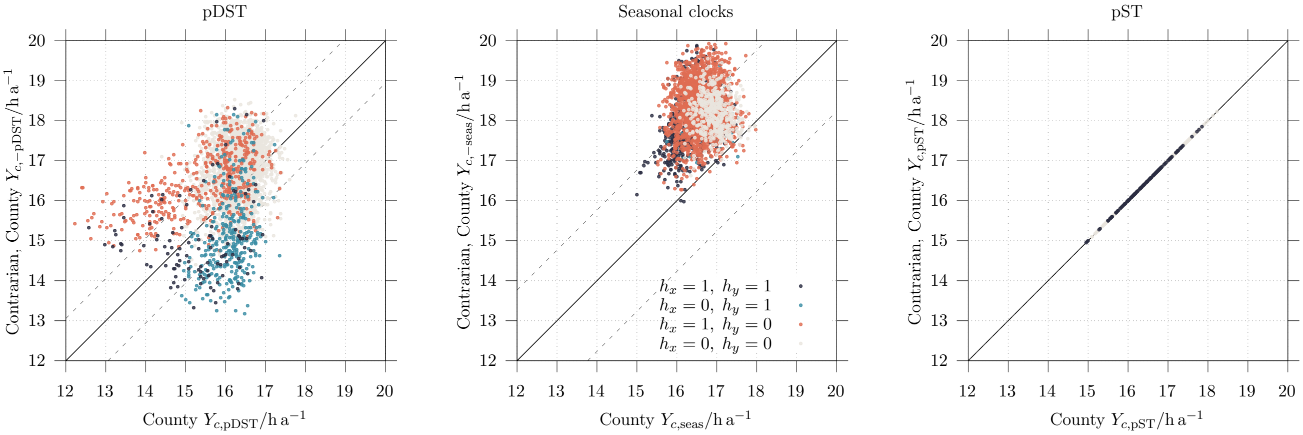

Figure S13. Pairwise scatter plots of county circadian burden $Y_{c,k}$ versus $Y_{c,k'}$ across clock policies: −pDST versus contrarian seasonal clocks (left), contrarian seasonal clocks versus pST (center), and −pDST versus pST (right). Color encoding represents the combined hypothesis-test outcome $\mathcal{H} = 3(h_k + 2h_{k'}) + H_{k,k'} + 1$ (see $4 \times 3$ legend in the left panel), combining single-policy stationarity rejections $(h_k, h_{k'}) \in \{0, 1\}^2$ with pairwise difference outcomes $H_{k,k'} \in \{-1, 0, +1\}$; points from some $\mathcal{H}$ outcomes lie underneath overlapping foreground markers. The solid diagonal line denotes identity ($Y_{c,k} = Y_{c,k'}$). The panels show the stochastic dominances: $Y_{-\mathrm{pDST}} \preceq Y_{-\mathrm{seas}}$ and $Y_{\mathrm{pST}} \preceq Y_{-\mathrm{seas}}$ as in Figure S11. The depression in $Y_{-\mathrm{pDST}}$ is associated with a pinning effect in northeastern counties caused by exposure to evening darkness, see Figure S15.

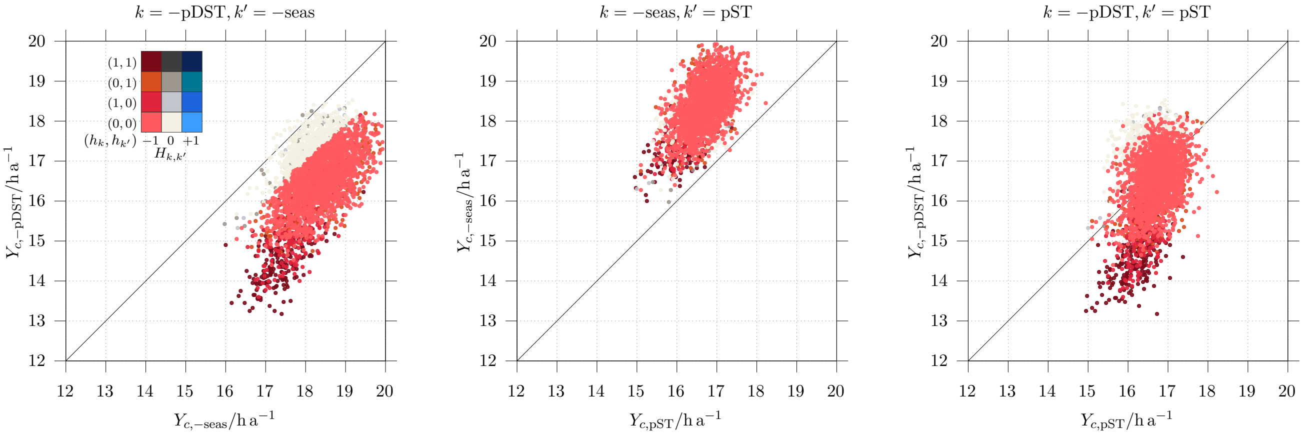

Table S7. Contrarian experiment: average annual circadian burdens and pairwise differences across clock policies in the 3108 contiguous U.S. counties. In the *temporal-first* approach, burdens and differences are evaluated first for each county and then averaged across counties using population-weighted (PW) or unweighted (U) means. In the *spatial-first* approach, absolute daily shifts are averaged first across counties (PW or U), from which the annual burdens and differences are then computed. The county mean/SD rows report the unweighted mean and standard deviation across the county-level distribution. Test statistics, $Y/\mathrm{SE}(Y)$ or $\Delta Y/\mathrm{SE}(\Delta Y)$, are reported in parentheses; blue ink denotes rejection of the corresponding null hypothesis at the 95 % confidence level ($\alpha = 0.05$).

| Method | Step | Size | $Y_{-\mathrm{pDST}}$ | $Y_{-\mathrm{seas}}$ | $Y_{\mathrm{pST}}$ | $Y_{-\mathrm{pDST}} - Y_{-\mathrm{seas}}$ | $Y_{-\mathrm{seas}} - Y_{\mathrm{pST}}$ | $Y_{-\mathrm{pDST}} - Y_{\mathrm{pST}}$ |
| --- | --- | --- | --- | --- | --- | --- | --- | --- |
| | $\delta$ | $N$ | $\mathrm{h\,a^{-1}}$ | $\mathrm{h\,a^{-1}}$ | $\mathrm{h\,a^{-1}}$ | $\mathrm{h\,a^{-1}}$ | $\mathrm{h\,a^{-1}}$ | $\mathrm{h\,a^{-1}}$ |
| PW, temporal-1st | 90 s | 3108 | $16.52 \pm 0.62$ | $18.37 \pm 0.72$ | $16.70 \pm 0.63$ | $-1.85 \pm 0.58$ | $1.67 \pm 0.58$ | $-0.18 \pm 0.50$ |
| | | | (26.50) | (25.54) | (26.58) | $(-3.19)$ | (2.90) | $(-0.35)$ |
| U, temporal-1st | | | $16.47 \pm 0.62$ | $18.24 \pm 0.71$ | $16.61 \pm 0.63$ | $-1.76 \pm 0.57$ | $1.63 \pm 0.57$ | $-0.14 \pm 0.50$ |
| | | | (26.51) | (25.63) | (26.51) | $(-3.09)$ | (2.86) | $(-0.28)$ |
| PW, spatial-1st | | | $16.24 \pm 0.53$ | $18.09 \pm 0.65$ | $16.21 \pm 0.55$ | $-1.85 \pm 0.34$ | $1.88 \pm 0.32$ | $0.02 \pm 0.17$ |
| | | | (30.45) | (28.04) | (29.35) | $(-5.45)$ | (5.84) | (0.13) |
| U, spatial-1st | | | $16.17 \pm 0.53$ | $17.94 \pm 0.64$ | $16.10 \pm 0.55$ | $-1.77 \pm 0.32$ | $1.84 \pm 0.31$ | $0.07 \pm 0.17$ |
| | | | (30.37) | (28.11) | (29.18) | $(-5.49)$ | (5.96) | (0.40) |
| County mean/sd | | | $16.47 \pm 0.96$ | $18.24 \pm 0.65$ | $16.61 \pm 0.45$ | $-1.76 \pm 0.78$ | $1.63 \pm 0.52$ | $-0.14 \pm 0.89$ |

Table S8. Contingency tables for the hypothesis tests in the contrarian experiment across the 3108 contiguous U.S. counties (see Figure S10 for the corresponding spatial maps). Each block reports county counts ($N$), county shares (%), and population shares (Pop.) cross-classified by the single-policy random-walk bridge test $h \in \{0, 1\}$ (rows; $h = 0$ sustains, $h = 1$ rejects) and the signed pairwise-difference test $H \in \{-1, 0, +1\}$ (columns). Top: $h(Y_{-\mathrm{pDST}})$ versus $H(Y_{-\mathrm{pDST}} - Y_{-\mathrm{seas}})$; middle: $h(Y_{\mathrm{pST}})$ versus $H(Y_{-\mathrm{seas}} - Y_{\mathrm{pST}})$; bottom: $h(Y_{\mathrm{pST}})$ versus $H(Y_{-\mathrm{pDST}} - Y_{\mathrm{pST}})$.

| $Y_{-\mathrm{pDST}} - Y_{-\mathrm{seas}} \rightarrow$ | $H = -1$ | | | $H = 0$ | | | $H = +1$ | | | Marginal | | |
|---|---|---|---|---|---|---|---|---|---|---|---|---|
| $(h_{-\mathrm{pDST}}, h_{-\mathrm{seas}}) \downarrow$ | $N$ | % | Pop. | $N$ | % | Pop. | $N$ | % | Pop. | $N$ | % | Pop. |
| Neither $(0, 0)$ | 1765 | 56.79% | 53.34% | 542 | 17.44% | 17.16% | 0 | 0.00% | 0.00% | 2307 | 74.23% | 70.50% |
| First only $(1, 0)$ | 216 | 6.95% | 6.47% | 21 | 0.68% | 1.10% | 0 | 0.00% | 0.00% | 237 | 7.63% | 7.57% |
| Second only $(0, 1)$ | 296 | 9.52% | 12.17% | 65 | 2.09% | 1.15% | 0 | 0.00% | 0.00% | 361 | 11.62% | 13.33% |
| Both $(1, 1)$ | 201 | 6.47% | 8.53% | 2 | 0.06% | 0.06% | 0 | 0.00% | 0.00% | 203 | 6.53% | 8.60% |
| Marginal | 2478 | 79.73% | 80.52% | 630 | 20.27% | 19.48% | 0 | 0.00% | 0.00% | 3108 | 100.00% | 100.00% |
| $Y_{-\mathrm{seas}} - Y_{\mathrm{pST}} \rightarrow$ | $H = -1$ | | | $H = 0$ | | | $H = +1$ | | | Marginal | | |
| $(h_{-\mathrm{seas}}, h_{\mathrm{pST}}) \downarrow$ | $N$ | % | Pop. | $N$ | % | Pop. | $N$ | % | Pop. | $N$ | % | Pop. |
| Neither $(0, 0)$ | 0 | 0.00% | 0.00% | 327 | 10.52% | 8.02% | 2102 | 67.63% | 66.90% | 2429 | 78.15% | 74.92% |
| First only $(1, 0)$ | 0 | 0.00% | 0.00% | 139 | 4.47% | 5.23% | 396 | 12.74% | 15.96% | 535 | 17.21% | 21.19% |
| Second only $(0, 1)$ | 0 | 0.00% | 0.00% | 28 | 0.90% | 0.69% | 87 | 2.80% | 2.47% | 115 | 3.70% | 3.16% |
| Both $(1, 1)$ | 0 | 0.00% | 0.00% | 14 | 0.45% | 0.31% | 15 | 0.48% | 0.42% | 29 | 0.93% | 0.73% |
| Marginal | 0 | 0.00% | 0.00% | 508 | 16.34% | 14.25% | 2600 | 83.66% | 85.75% | 3108 | 100.00% | 100.00% |
| $Y_{-\mathrm{pDST}} - Y_{\mathrm{pST}} \rightarrow$ | $H = -1$ | | | $H = 0$ | | | $H = +1$ | | | Marginal | | |
| $(h_{-\mathrm{pDST}}, h_{\mathrm{pST}}) \downarrow$ | $N$ | % | Pop. | $N$ | % | Pop. | $N$ | % | Pop. | $N$ | % | Pop. |
| Neither $(0, 0)$ | 229 | 7.37% | 10.33% | 2013 | 64.77% | 61.32% | 312 | 10.04% | 9.40% | 2554 | 82.18% | 81.04% |
| First only $(1, 0)$ | 264 | 8.49% | 9.44% | 137 | 4.41% | 5.37% | 9 | 0.29% | 0.26% | 410 | 13.19% | 15.07% |
| Second only $(0, 1)$ | 15 | 0.48% | 0.18% | 76 | 2.45% | 1.38% | 23 | 0.74% | 1.22% | 114 | 3.67% | 2.79% |
| Both $(1, 1)$ | 23 | 0.74% | 0.74% | 7 | 0.23% | 0.36% | 0 | 0.00% | 0.00% | 30 | 0.97% | 1.10% |
| Marginal | 531 | 17.08% | 20.68% | 2233 | 71.85% | 68.44% | 344 | 11.07% | 10.88% | 3108 | 100.00% | 100.00% |

Figure S14. Intra-year evolution of circadian phase (top), accumulated circadian burden (middle), and pairwise differences in accumulated circadian burden (bottom) in the contrarian experiment. Delaying clocks in spring (and advancing them in autumn) is reflected in the top row by the post-spring increase (delay) in circadian phase. Under these inverted schedules, the seasonal clock loses seasonal synchronization, raising the annual burden by $\approx 2\,\mathrm{h\,a^{-1}}$ across the two clock transitions, with the spring transition exerting the larger impact (bottom-middle panel). Notably, $Y_{\mathrm{pST}}$ and $Y_{-\mathrm{pDST}}$ differ only modestly, supporting the conclusion that the model is governed almost exclusively by morning darkness, which is absent under both policies. In Penobscot, the depression in accumulated burden under −pDST is driven by winter phase pinning induced by early evening darkness, with winter sunset occurring as early as 3:00 PM, analogous to the northwestern pinning effect observed under standard pDST (see Main Document, Fig. 5, right).

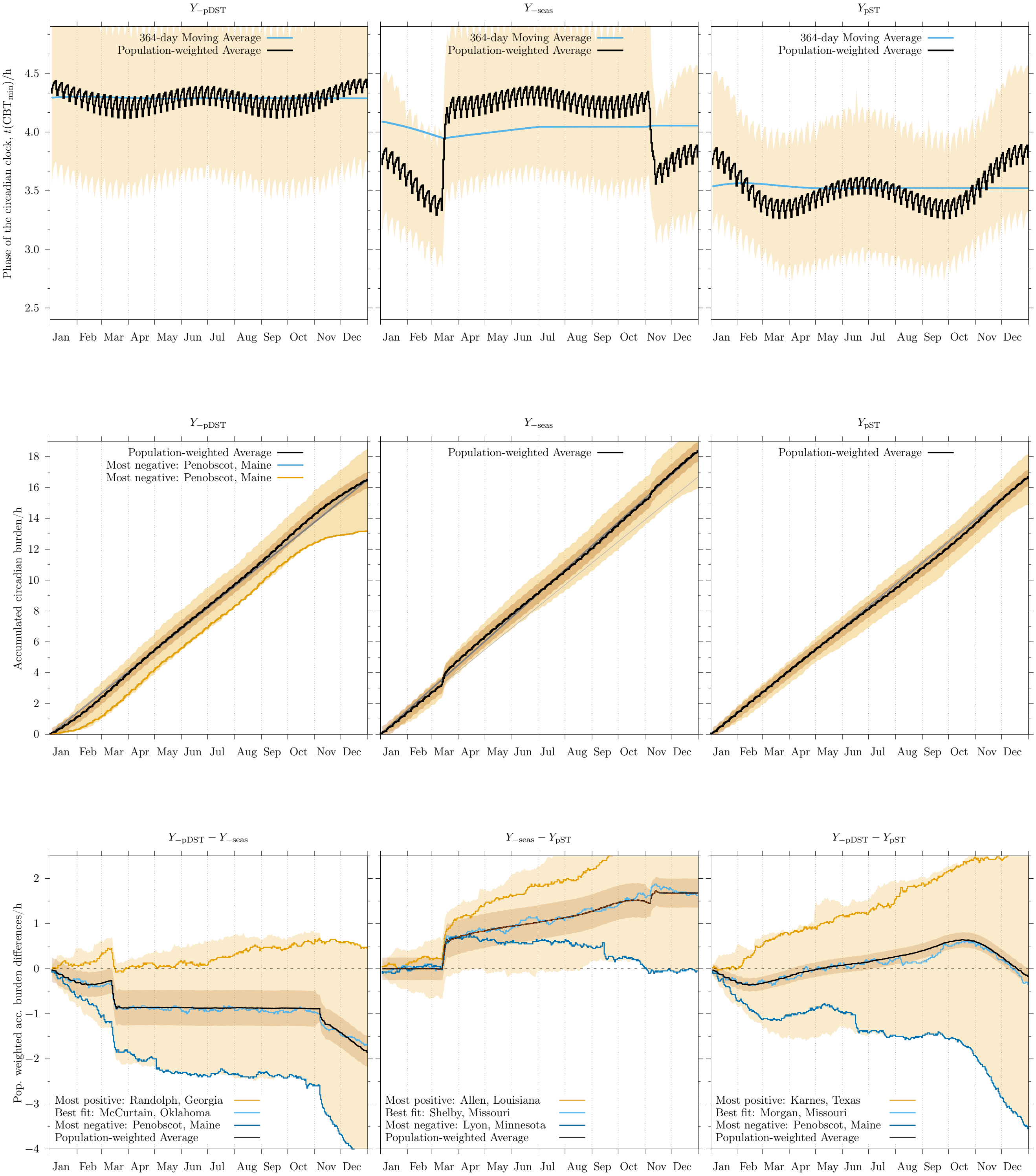

Figure S15. Circadian clock phase under $-$pDST for the county with the most negative difference $Y_{c,-\mathrm{pDST}} - Y_{c,\mathrm{seas}}$. In $-$pDST mode, clocks are permanently set one hour behind standard time; in the Eastern Time Zone, this corresponds to observing Central Standard Time year-round, shifting winter sunrise as early as 06:00 and winter sunset as early as 15:00. When winter sunset occurs before the end of the workday, exposure to natural light is reduced in the model and a pinning of the phase is observed.

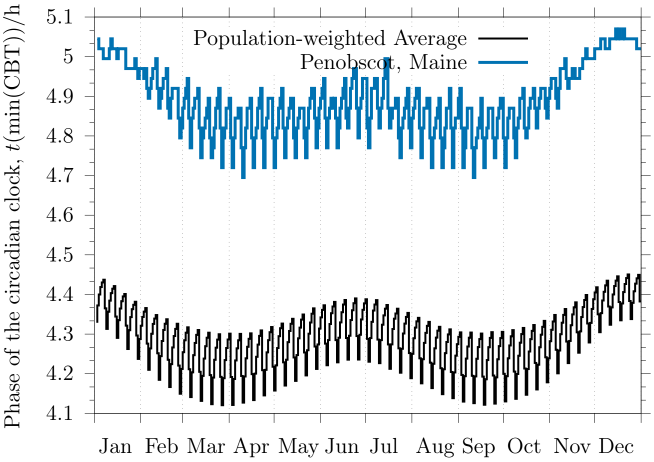

### Supplemental Information S6: Untilted Earth

In the untilted-Earth experiment, Earth's axial tilt ($23.45^\circ$) is set to $0^\circ$. This eliminates all seasonal variations, fixing solar sunrise and sunset times at 06:00 and 18:00 irrespective of latitude and calendar date.

Results are in practical terms similar to the real experiments. Table S9 reports $\langle Y_{\mathrm{pST}} \rangle_w = 16.74\,\mathrm{h\,a^{-1}}$ (untilted) versus $\langle Y_{\mathrm{pST}} \rangle_w = 16.70\,\mathrm{h\,a^{-1}}$ (tilted).

Recall that our baseline analysis assumes a standard U.S. 09:00–17:00 work schedule. On an untilted Earth, this schedule lags considerably behind dawn, since solar sunrise always occurs at 06:00 year-round (corresponding to 06:00 ST or 07:00 DST at the standard meridian). Consequently, the model favors advancing human activity relative to solar time, preferring pDST over pST, see Table S9 and Figure S23.

Even though seasonal clocks serve no practical purpose under these conditions, just as they do at the Equator, the model still yields $Y_{\mathrm{seas}} \approx Y_{\mathrm{pST}}$. This occurs because the circadian burden incurred by the two biannual clock transitions is offset by the advantage of earlier routines during spring and summer, when the seasonal clock operates in the more favorable DST mode, see Figure S23.

Figure S16. Geographic distribution of circadian burden $Y_{c,k}$ across the contiguous United States (top) and differences across clock policies $\Delta Y_{c,k,k'}$ (bottom) for the untilted Earth experiment. All panels use the diverging `roma` color map.[?] U.S. and time-zone boundaries (gray lines) are sourced from the U.S. National Transportation Atlas Database (NTAD). Unlike Main Document Figures 1 and 2, meridional (north-to-south) stratification is visible.

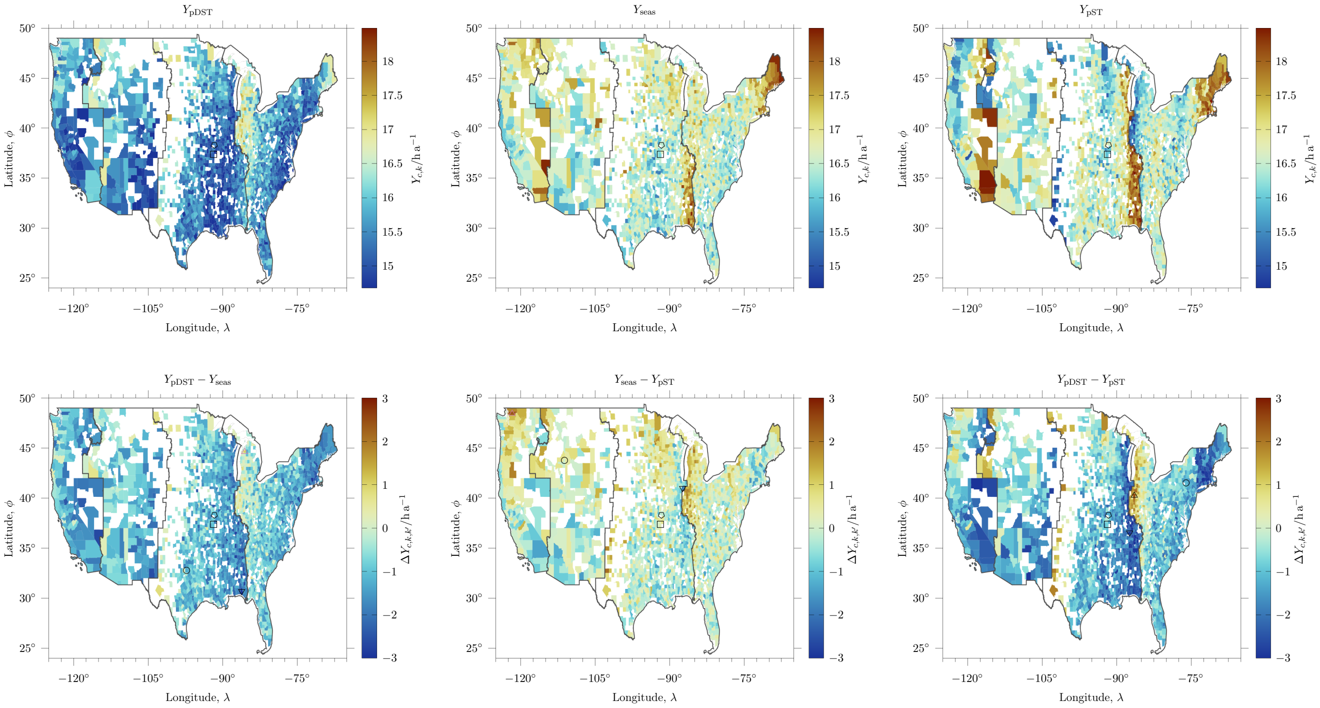

Figure S17. Geographic distribution of U.S. county-level outcomes of the null-hypothesis tests for individual clock policies ($h_{c,k}$, top), pairwise policy differences ($H_{c,k,k'}$, middle), and combined tests ($\mathcal{H}_{c,k,k'}$, bottom). In the top and middle rows, unrejected null hypotheses ($h = 0$, $H = 0$) are shown in light tones, whereas significant positive outcomes ($h = 1$, $H = +1$) are shown in blue; in the middle row, significant negative outcomes ($H = -1$) are shown in red. The bottom row applies a $4 \times 3$ bivariate diverging color scheme encoding all 12 possible outcome combinations of $\mathcal{H}_{c,k,k'}$. Panel titles in the top two rows report the percentage of contiguous U.S. counties falling into each outcome category. Table S10 lists the full $4 \times 3$ contingency results by both county share and population share. Unlike Figure S5, meridional stratification (north-to-south) is visible here.

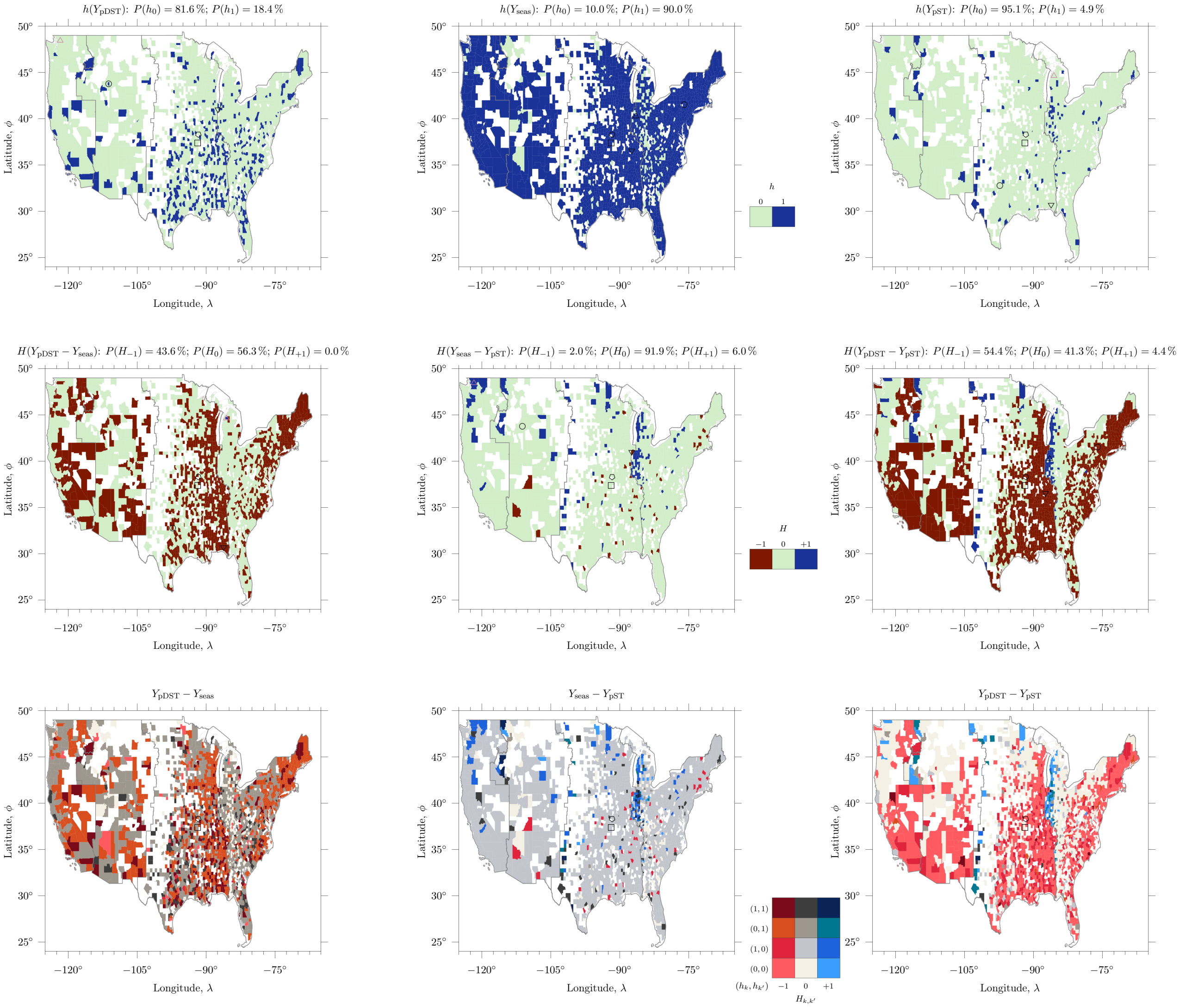

Figure S18. Scatter plots comparing county annual circadian burden $Y_{c,k}$ with and without Earth's axial tilt across the three clock policies (pDST, seasonal clocks, and pST, from left to right). Color encoding indicates the joint rejection outcome of the single-policy stationarity null hypothesis $h_k$ for the baseline and the untilted case. Across the three policies, root-mean-square errors RMSE are $1.132\,\mathrm{h\,a^{-1}}$, $0.636\,\mathrm{h\,a^{-1}}$ and $0.702\,\mathrm{h\,a^{-1}}$, mean absolute errors are $0.983\,\mathrm{h\,a^{-1}}$, $0.502\,\mathrm{h\,a^{-1}}$ and $0.554\,\mathrm{h\,a^{-1}}$, and mean biases are $0.686\,\mathrm{h\,a^{-1}}$, $-0.048\,\mathrm{h\,a^{-1}}$ and $0.044\,\mathrm{h\,a^{-1}}$; the corresponding coefficients of determination $R^2 = 1 - \mathrm{RMSE}^2/\mathrm{var}(Y_{c,k})$ are $-3.552$, $-1.702$, and $-1.30$. Solid lines denote identity ($y = x$) and dashed lines indicate $\pm$RMSE. Note the lack of northwestern depression in the untilted Earth (leftmost panel).

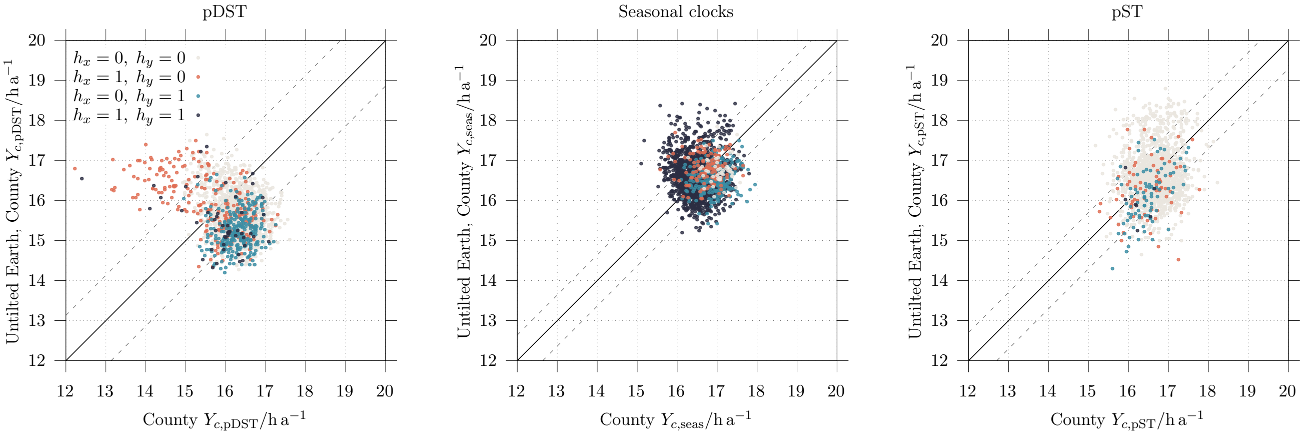

Figure S19. *Untilted Earth experiment:* Unweighted (top) and population-weighted (bottom) empirical cumulative distribution functions (eCDFs) of U.S. county annual circadian burdens $Y_k$ (left) and pairwise burden differences $\Delta Y_{k,k'}$ across clock policies (right) in the untilted Earth experiment. The vertical axis gives the fraction of counties (top) or fraction of the population (bottom) with $Y_k \leq x$ (left) or $\Delta Y_{k,k'} \leq x$ (right). In the left panels, eCDF($Y_{\mathrm{pDST}}$) is color-coded by winter sunrise local time (see color bar). Normality tests reject the null hypothesis for $Y_{\mathrm{pST}}$ ($D = 0.09, p < 0.001$) and $Y_{\mathrm{pDST}}$ ($D = 0.07, p = 0.009$), but does not do so for $Y_{\mathrm{seas}}$ ($D = 0.05, p = 0.09$). For pairwise differences, the null is rejected for $Y_{\mathrm{pDST}} - Y_{\mathrm{pST}}$ ($D = 0.06, p = 0.04$) and is not rejected for $Y_{\mathrm{pDST}} - Y_{\mathrm{seas}}$ ($D = 0.03, p = 0.4$) and $Y_{\mathrm{seas}} - Y_{\mathrm{pST}}$ ($D = 0.03, p = 0.5$).

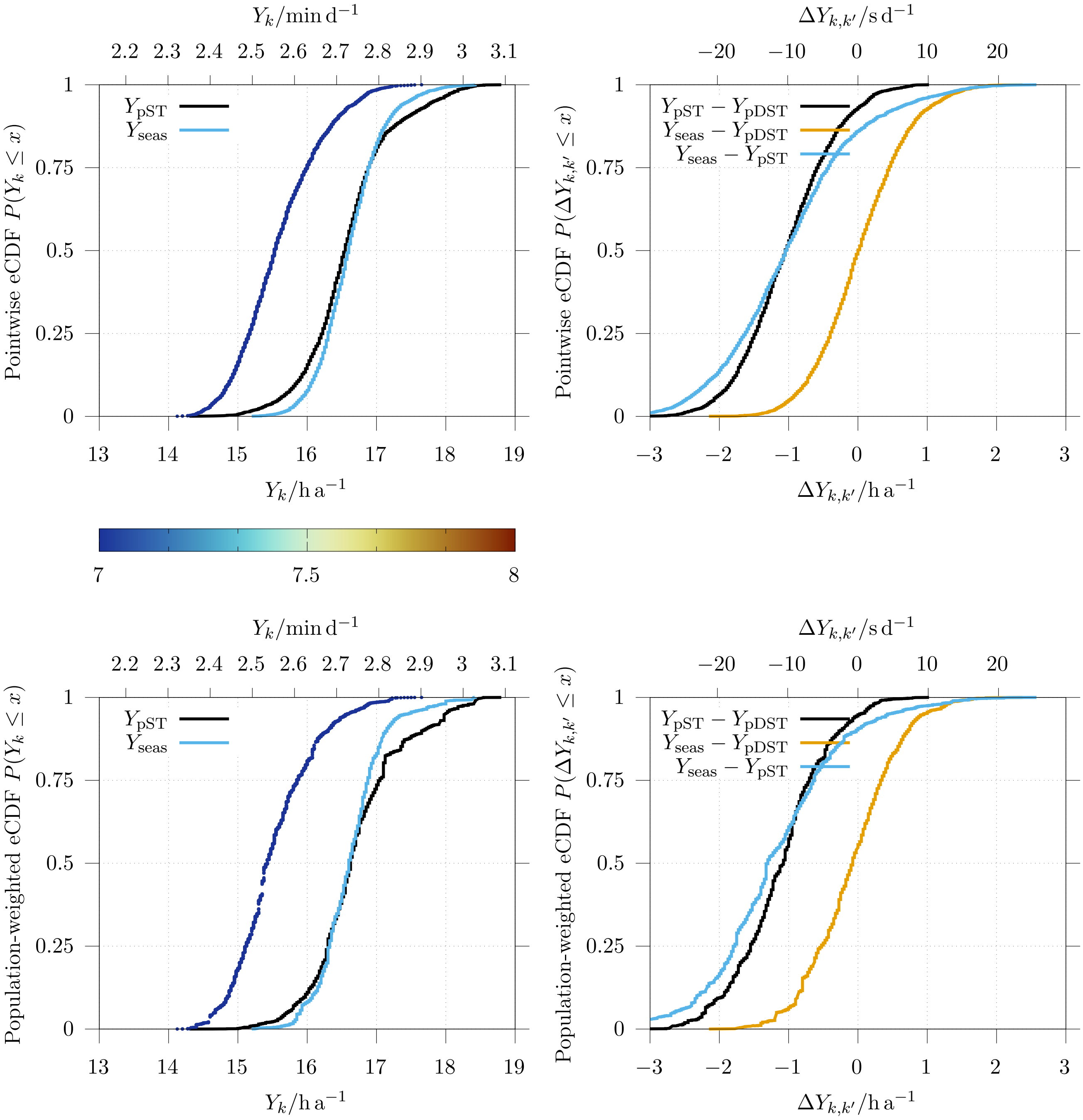

Figure S20. Pairwise scatter plots of county circadian burden $Y_{c,k}$ versus $Y_{c,k'}$ across clock policies in the untilted Earth experiment: pDST versus seasonal clocks (left), seasonal clocks versus pST (center), and pDST versus pST (right). Color encoding represents the combined hypothesis-test outcome $\mathcal{H} = 3(h_k + 2h_{k'}) + H_{k,k'} + 1$ (see $4 \times 3$ legend in the left panel), combining single-policy stationarity rejections $(h_k, h_{k'}) \in \{0, 1\}^2$ with pairwise difference outcomes $H_{k,k'} \in \{-1, 0, +1\}$; points from some $\mathcal{H}$ outcomes lie underneath overlapping foreground markers. The solid diagonal line denotes identity ($Y_{c,k} = Y_{c,k'}$). The panels show the stochastic dominances: $Y_{\mathrm{pDST}} \preceq Y_{\mathrm{seas}}$ and $Y_{\mathrm{pDST}} \preceq Y_{\mathrm{pST}}$ as in Figure S19. Note that there is no pinning effect associated with darkness exposure in any of the three light diets.

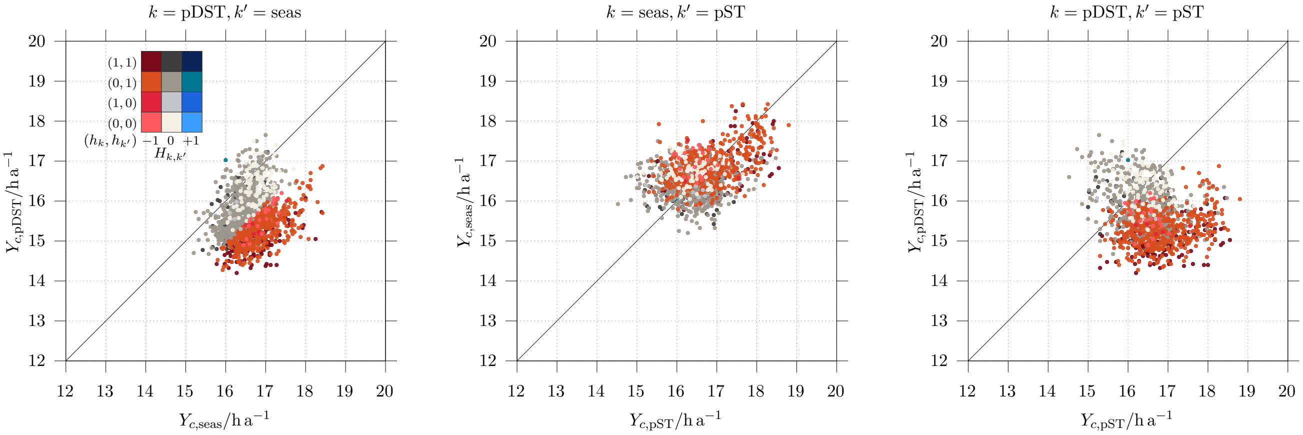

Figure S21. Circadian burden per clock policy (top) and pairwise differences across clock policies (bottom). The outer polygon encloses the U.S. counties in the catalog, while the open pentagon and open square mark the unweighted and population-weighted county centroids, respectively. The diagonal contours marking 07:00 and 08:00 winter sunrise local times in previous figures are omitted because sunrise occurs at 06:00 year-round in this setting. Consequently, the burden distribution varies only meridionally (vertically).

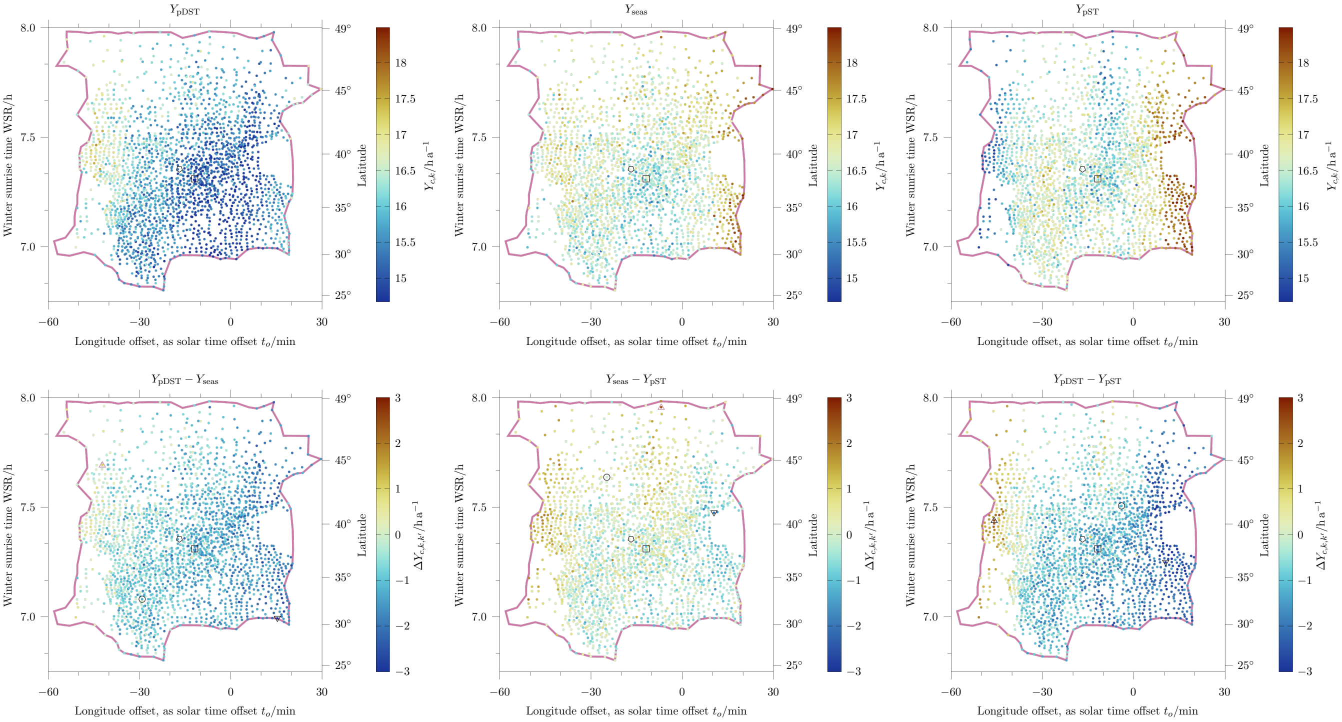

Figure S22. Outcomes of the test hypotheses $h_{c,k}$ (top), $H_{c,k,k'}$ (middle) and $\mathcal{H}_{c,k,k'}$ for the untilted Earth experiment.

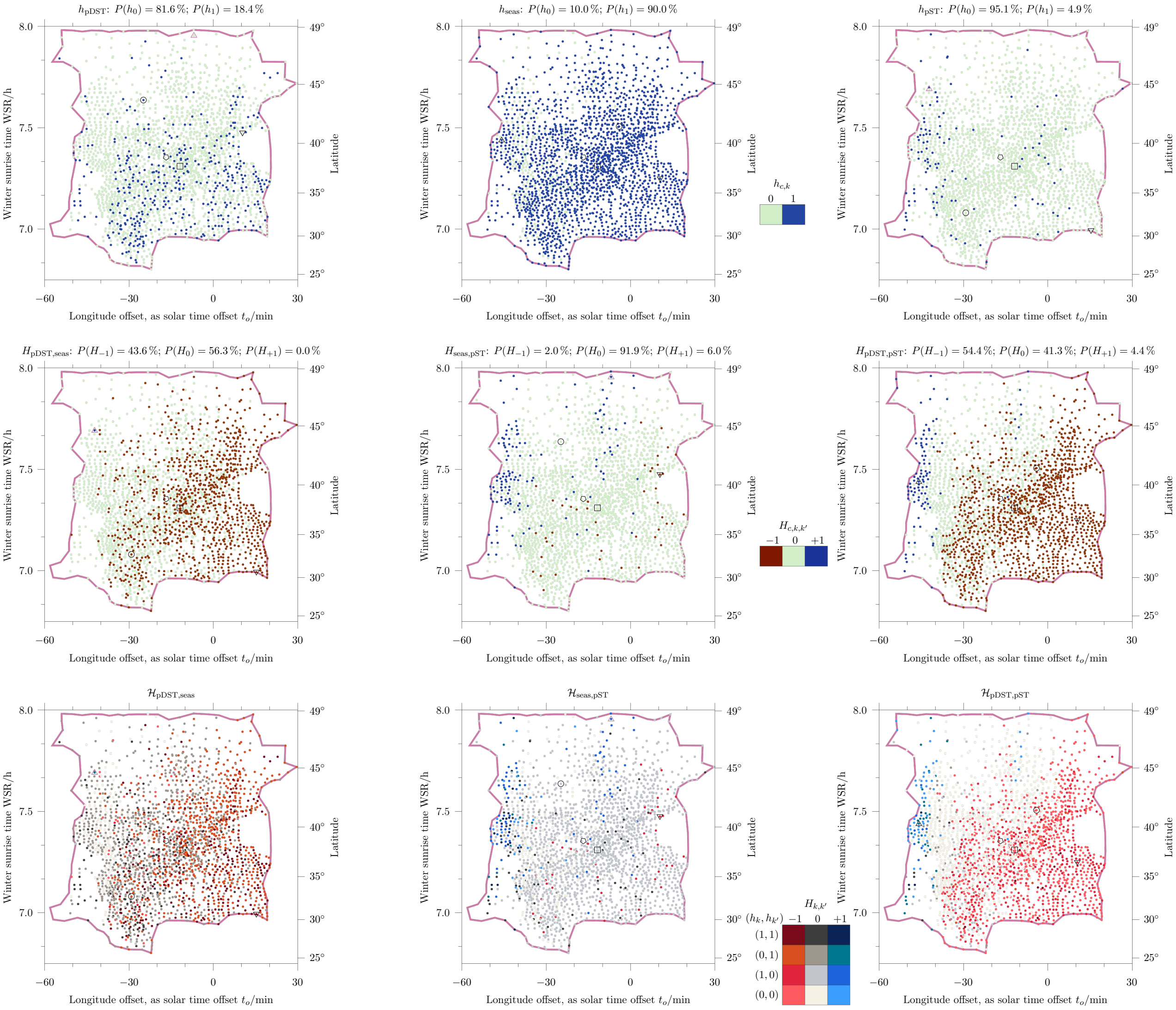

Figure S23. Intra-year evolution of circadian phase (top), accumulated circadian burden (middle), and pairwise differences in accumulated circadian burden (bottom) in the untilted Earth experiment. The suppression of low-frequency seasonal effects is noted in the top row. There is no depression associated with exposure to darkness. The model favors $Y_{\mathrm{pDST}}$ since morning light is available since 06:00 pushing for a narrower gap between the morning light and the start of the working schedule (09:00).

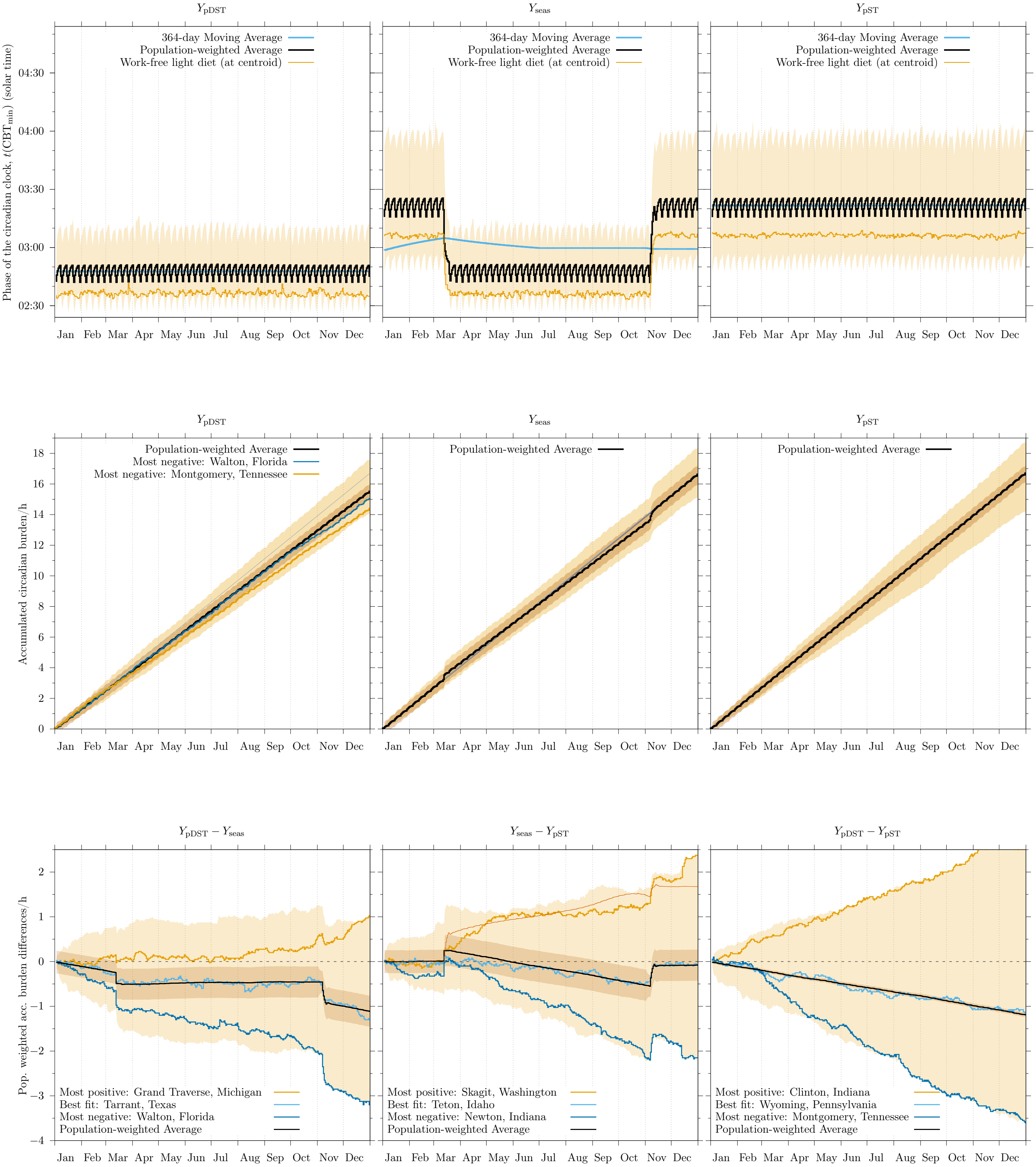

Table S9. Untilted Earth experiment: average annual circadian burdens and pairwise differences across clock policies in the 3108 contiguous U.S. counties. In the *temporal-first* approach, burdens and differences are evaluated first for each county and then averaged across counties using population-weighted (PW) or unweighted (U) means. In the *spatial-first* approach, absolute daily shifts are averaged first across counties (PW or U), from which the annual burdens and differences are then computed. The county mean/SD rows report the unweighted mean and standard deviation across the county-level distribution. Test statistics, $Y/\mathrm{SE}(Y)$ or $\Delta Y/\mathrm{SE}(\Delta Y)$, are reported in parentheses; blue ink denotes rejection of the corresponding null hypothesis at the 95 % confidence level ($\alpha = 0.05$).

| Method | Step | Size | $Y_{\mathrm{pDST}}$ | $Y_{\mathrm{seas}}$ | $Y_{\mathrm{pST}}$ | $Y_{\mathrm{pDST}} - Y_{\mathrm{seas}}$ | $Y_{\mathrm{seas}} - Y_{\mathrm{pST}}$ | $Y_{\mathrm{pDST}} - Y_{\mathrm{pST}}$ |
| --- | --- | --- | --- | --- | --- | --- | --- | --- |
| | $\delta$ | $N$ | $\mathrm{h\,a^{-1}}$ | $\mathrm{h\,a^{-1}}$ | $\mathrm{h\,a^{-1}}$ | $\mathrm{h\,a^{-1}}$ | $\mathrm{h\,a^{-1}}$ | $\mathrm{h\,a^{-1}}$ |
| PW, temporal-1st | 90 s | 2281 | $15.52 \pm 0.60$ | $16.63 \pm 0.71$ | $16.70 \pm 0.63$ | $-1.11 \pm 0.59$ | $-0.08 \pm 0.60$ | $-1.19 \pm 0.48$ |
| | | | $(25.70)$ | $(23.47)$ | $(26.66)$ | $(-1.87)$ | $(-0.13)$ | $(-2.49)$ |
| U, temporal-1st | | | $15.60 \pm 0.61$ | $16.62 \pm 0.70$ | $16.58 \pm 0.62$ | $-1.02 \pm 0.59$ | $0.04 \pm 0.58$ | $-0.98 \pm 0.48$ |
| | | | $(25.72)$ | $(23.73)$ | $(26.61)$ | $(-1.74)$ | $(0.07)$ | $(-2.05)$ |
| PW, spatial-1st | | | $15.09 \pm 0.52$ | $16.24 \pm 0.64$ | $16.36 \pm 0.55$ | $-1.15 \pm 0.35$ | $-0.13 \pm 0.35$ | $-1.28 \pm 0.05$ |
| | | | $(28.84)$ | $(25.56)$ | $(30.02)$ | $(-3.31)$ | $(-0.36)$ | $(-27.85)$ |
| U, spatial-1st | | | $15.19 \pm 0.52$ | $16.23 \pm 0.63$ | $16.22 \pm 0.54$ | $-1.05 \pm 0.33$ | $0.01 \pm 0.33$ | $-1.04 \pm 0.03$ |
| | | | $(28.96)$ | $(25.92)$ | $(29.90)$ | $(-3.17)$ | $(0.03)$ | $(-33.81)$ |
| County mean/sd | | | $15.60 \pm 0.60$ | $16.62 \pm 0.47$ | $16.58 \pm 0.63$ | $-1.02 \pm 0.66$ | $0.04 \pm 0.64$ | $-0.98 \pm 0.97$ |

Table S10. Contingency tables for the hypothesis tests in the untilted Earth experiment across the 3108 contiguous U.S. counties (see Figure S22 for the corresponding spatial maps). Each block reports county counts ($N$), county shares (%), and population shares (Pop.) cross-classified by the single-policy random-walk bridge test $h \in \{0, 1\}$ (rows; $h = 0$ sustains, $h = 1$ rejects) and the signed pairwise-difference test $H \in \{-1, 0, +1\}$ (columns).

| $Y_{\mathrm{pDST}} - Y_{\mathrm{seas}} \rightarrow$ | $H = -1$ | | | $H = 0$ | | | $H = +1$ | | | Marginal | | |
|---|---|---|---|---|---|---|---|---|---|---|---|---|
| $(h_{\mathrm{pDST}}, h_{\mathrm{seas}}) \downarrow$ | $N$ | % | Pop. | $N$ | % | Pop. | $N$ | % | Pop. | $N$ | % | Pop. |
| Neither $(0, 0)$ | 46 | 2.02% | 1.15% | 159 | 6.97% | 5.08% | 0 | 0.00% | 0.00% | 205 | 8.99% | 6.23% |
| First only $(1, 0)$ | 11 | 0.48% | 0.16% | 13 | 0.57% | 0.32% | 0 | 0.00% | 0.00% | 24 | 1.05% | 0.48% |
| Second only $(0, 1)$ | 696 | 30.51% | 32.60% | 959 | 42.04% | 44.57% | 1 | 0.04% | 0.03% | 1656 | 72.60% | 77.20% |
| Both $(1, 1)$ | 242 | 10.61% | 11.05% | 154 | 6.75% | 5.05% | 0 | 0.00% | 0.00% | 396 | 17.36% | 16.09% |
| Marginal | 995 | 43.62% | 44.95% | 1285 | 56.33% | 55.02% | 1 | 0.04% | 0.03% | 2281 | 100.00% | 100.00% |
| $Y_{\mathrm{seas}} - Y_{\mathrm{pST}} \rightarrow$ | $H = -1$ | | | $H = 0$ | | | $H = +1$ | | | Marginal | | |
| $(h_{\mathrm{seas}}, h_{\mathrm{pST}}) \downarrow$ | $N$ | % | Pop. | $N$ | % | Pop. | $N$ | % | Pop. | $N$ | % | Pop. |
| Neither $(0, 0)$ | 0 | 0.00% | 0.00% | 178 | 7.80% | 5.13% | 27 | 1.18% | 0.61% | 205 | 8.99% | 5.74% |
| First only $(1, 0)$ | 46 | 2.02% | 1.96% | 1839 | 80.62% | 85.23% | 80 | 3.51% | 2.90% | 1965 | 86.15% | 90.10% |
| Second only $(0, 1)$ | 0 | 0.00% | 0.00% | 12 | 0.53% | 0.56% | 12 | 0.53% | 0.41% | 24 | 1.05% | 0.97% |
| Both $(1, 1)$ | 0 | 0.00% | 0.00% | 68 | 2.98% | 2.95% | 19 | 0.83% | 0.25% | 87 | 3.81% | 3.19% |
| Marginal | 46 | 2.02% | 1.96% | 2097 | 91.93% | 93.87% | 138 | 6.05% | 4.17% | 2281 | 100.00% | 100.00% |
| $Y_{\mathrm{pDST}} - Y_{\mathrm{pST}} \rightarrow$ | $H = -1$ | | | $H = 0$ | | | $H = +1$ | | | Marginal | | |
| $(h_{\mathrm{pDST}}, h_{\mathrm{pST}}) \downarrow$ | $N$ | % | Pop. | $N$ | % | Pop. | $N$ | % | Pop. | $N$ | % | Pop. |
| Neither $(0, 0)$ | 923 | 40.46% | 50.34% | 789 | 34.59% | 27.95% | 60 | 2.63% | 1.66% | 1772 | 77.69% | 79.94% |
| First only $(1, 0)$ | 288 | 12.63% | 12.01% | 101 | 4.43% | 3.51% | 9 | 0.39% | 0.38% | 398 | 17.45% | 15.90% |
| Second only $(0, 1)$ | 17 | 0.75% | 0.51% | 44 | 1.93% | 2.37% | 28 | 1.23% | 0.61% | 89 | 3.90% | 3.49% |
| Both $(1, 1)$ | 12 | 0.53% | 0.52% | 7 | 0.31% | 0.13% | 3 | 0.13% | 0.03% | 22 | 0.96% | 0.67% |
| Marginal | 1240 | 54.36% | 63.37% | 941 | 41.25% | 33.95% | 100 | 4.38% | 2.68% | 2281 | 100.00% | 100.00% |

#### Supplemental Information S7: Extended grid analysis for $Y_{\text{pST}}$ and $Y_{\text{pDST}}$ only

In these experiments, we follow a methodology closer to the methodology of the original study.[8] The time series is one year (2023) with a warm-up period of five weeks prior to January 1, 2023. By construction this methodology makes $Y_{\text{seas}} \equiv Y_{\text{pST}}$ before the 2023 spring transition date. We note that the model is sensitive to history, so $Y_{\text{pDST}}$ is not exactly equal to $Y_{\text{seas}}$ during the seasonal DST because in $Y_{\text{pDST}}$ the imodel has not been exposed to ST, whereas in $Y_{\text{seas}}$ the model was exposed to ST before spring transition date. Consequently, in this analysis pST light diet and pDST light diet provide meaningful annual results. We only present data for these light diets and their differences. In these experiments the time step is $\delta = 60\,\text{s}$: a shorter time series allowed a finer time resolution.

Figure S24. Scatter plot of county annual circadian burden $Y_{c,k}$ for the baseline experiment (78-week time series, $\delta = 90\,\text{s}$) and an alternative experiment (52-week time series, $\delta = 60\,\text{s}$) across the three clock policies (pDST, seasonal clocks, and pST, from left to right). Color encoding indicates the joint rejection outcome of the single-policy stationarity null hypothesis $h_k$ for the county and its enclosing grid cell. Across the three policies, root-mean-square errors (RMSE) are $0.50\,\text{h a}^{-1}$, $0.47\,\text{h a}^{-1}$ and $0.48\,\text{h a}^{-1}$, mean absolute errors are $0.40\,\text{h a}^{-1}$, $0.38\,\text{h a}^{-1}$ and $0.38\,\text{h a}^{-1}$, and mean biases are $-0.24\,\text{h a}^{-1}$, $-0.20\,\text{h a}^{-1}$ and $-0.18\,\text{h a}^{-1}$; the corresponding coefficients of determination, $R^2 = 1 - \text{RMSE}^2/\text{var}(Y_{c,k})$, are $0.45$, $-0.27$, and $-0.10$. Solid lines denote identity ($y = x$), and dashed lines indicate $\pm\text{RMSE}$.

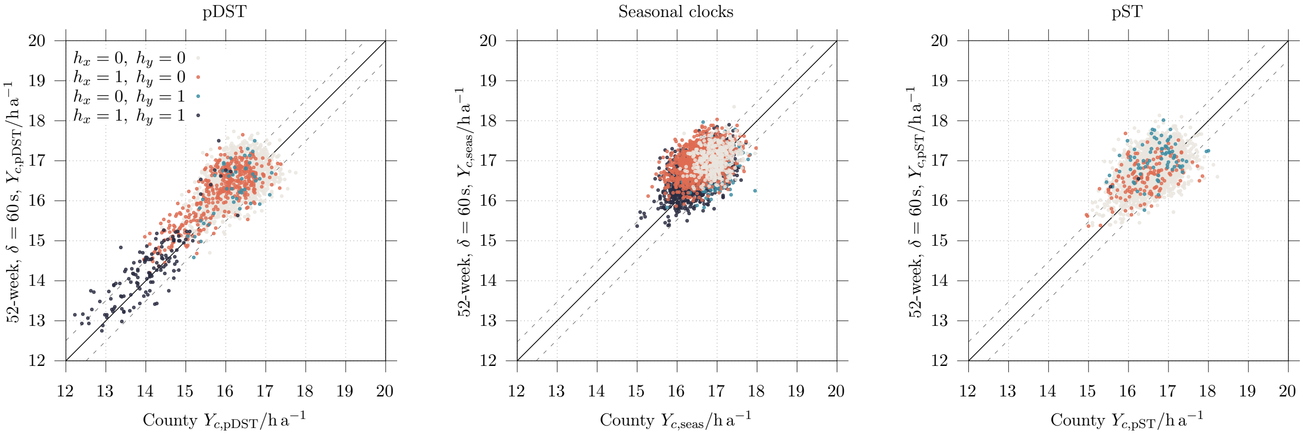

Figure S25. The top row shows $Y_{\mathrm{pDST}}$ (left), $Y_{\mathrm{pST}} - Y_{\mathrm{pDST}}$ (middle) and $Y_{\mathrm{pST}}$ (right). The bottom row results from the test $h(Y_{\mathrm{pDST}})$ (left), $H(Y_{\mathrm{pST}} - Y_{\mathrm{pDST}})$ (middle) and $H(Y_{\mathrm{pST}})$ (right). The cells of the grid have size $60\,\mathrm{s} \times 60\,\mathrm{s}$. The time step of the simulation was $\delta = 60\,\mathrm{s}$. The contour shows a convex envelope for the U.S. counties. The slanted gray line shows winter sunrise local time equal to 8 am.

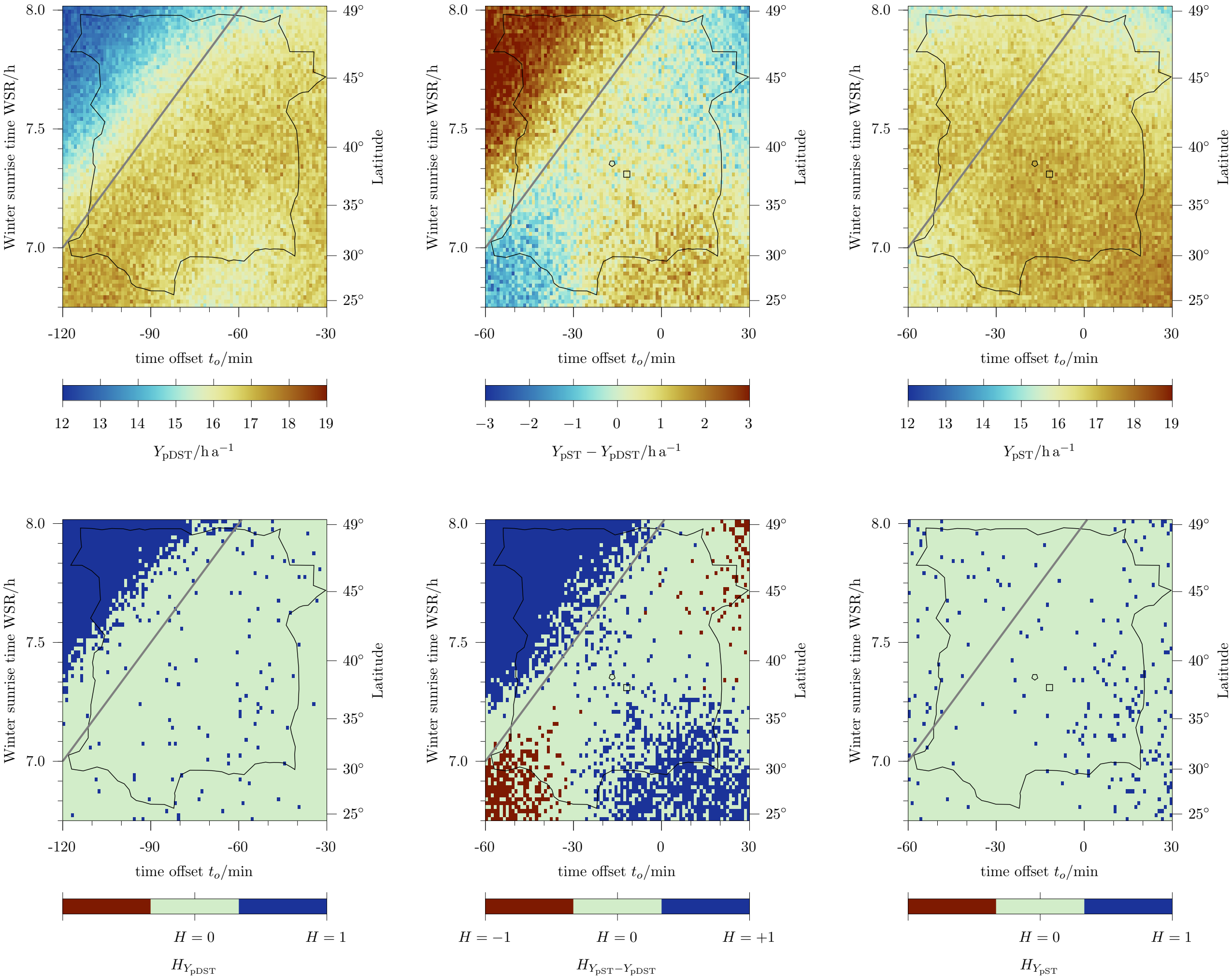

Figure S26. Extended heatmaps spanning solar time offsets $t_o \in (-4\,\mathrm{h}, 4\,\mathrm{h})$ and latitudes $0^\circ$ to $63^\circ$ on a $300\,\mathrm{s} \times 300\,\mathrm{s}$ grid. Left panels show circadian burden under a “locked” (year-round constant) clock policy, whereas right panels show the difference resulting from a $-1\,\mathrm{h}$ shift in time offset, simulating the transition from pST (baseline offset) to pDST (baseline offset minus one hour). The overlaid polygon outlines the domain of contiguous U.S. counties. For a fixed location at $t_o = 0$, the offset range $-4\,\mathrm{h}$ to $4\,\mathrm{h}$ corresponds to double, triple, or quadruple pDST (or reversed shifts), equivalently representing shifted work schedules (e.g., 08:00–16:00, 07:00–15:00, 06:00–14:00, and 05:00–13:00); conversely, for a uniform 09:00–17:00 work schedule, it represents an artificially wide time zone. Under the latter interpretation, maximum circadian pinning (minimum $Y_{\mathrm{lock}}$) occurs near winter sunrise at 10:00 and winter sunset at 14:00 local time, while the gray reference lines mark winter sunrise at 09:00 and winter sunset at 15:00. Indirectly, the top-left panel illustrates the optimal alignment of a 09:00–17:00 work schedule across U.S. geography: shifting the polygon to the left brings its northwestern corner (dashed) into a burden depression (blue hue), whereas shifting it to the right produces the symmetric effect in the Northeast, both induced by circadian phase pinning (see Main Text Figure 5 and Figure S15).

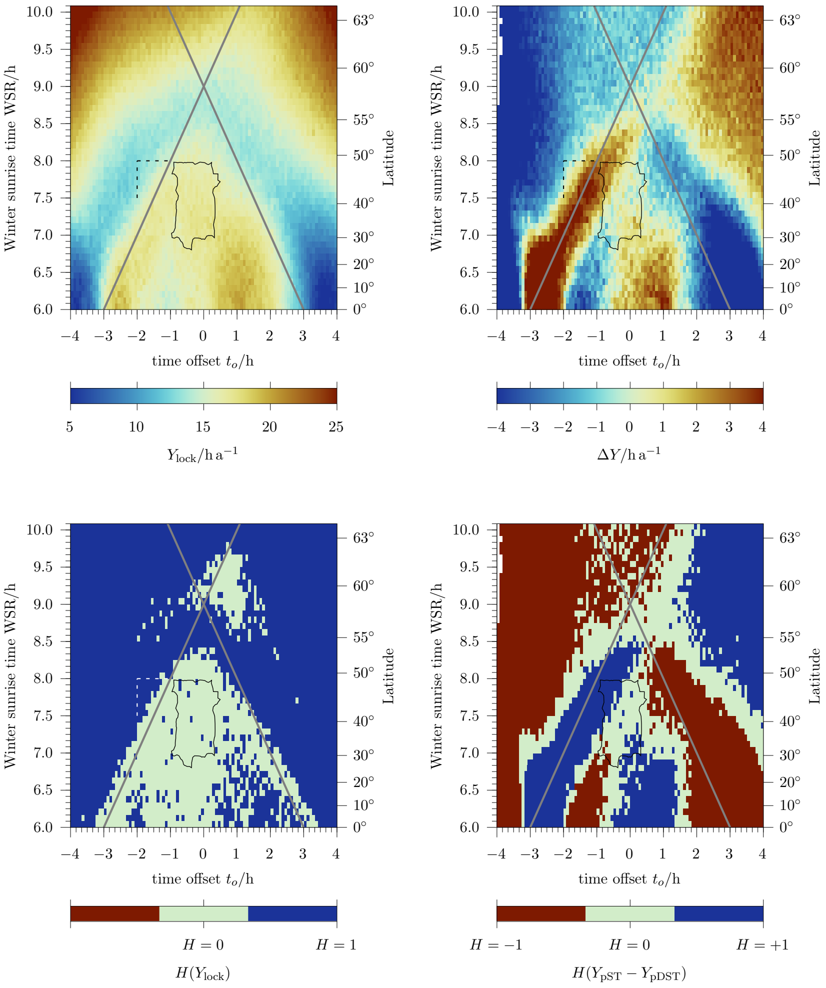

Figure S27. Simulation reproducing the sign error in the original study that reversed Earth's rotation—equivalently, computing circadian burden for a fictitious U.S. with inverted time offsets at $(-t_o, \mathrm{WSR})$ while mapping results onto $(t_o, \mathrm{WSR})$. Background heatmaps show the baseline experiment under normal rotation, overlaid with results from the inverted-rotation run (solid circles, foreground). Top row: annual circadian burden on the same color scale as Figure 1 (top), where mismatches between the baseline and inverted runs are evident. Middle and bottom rows: hypothesis-test outcomes for the single-policy bridge $h$ (middle) and pairwise differences $H$ (bottom). Reversing the offset eliminates the northwestern lock-in catastrophe, as the modeled burden corresponds instead to fictitious northeastern counties; accordingly, the rejection fraction for $h(Y_{\mathrm{pDST}})$ drops to 1.5 % (versus 18 % in the baseline run), and in the bottom-right panel $P(H = -1) = 13\,\%$ (versus 22 % in the baseline run). As in Figures S25 and S26, panels involving $Y_{\mathrm{seas}}$ are non-physical because the simulated individual had no prior entrainment to seasonal clock transitions.

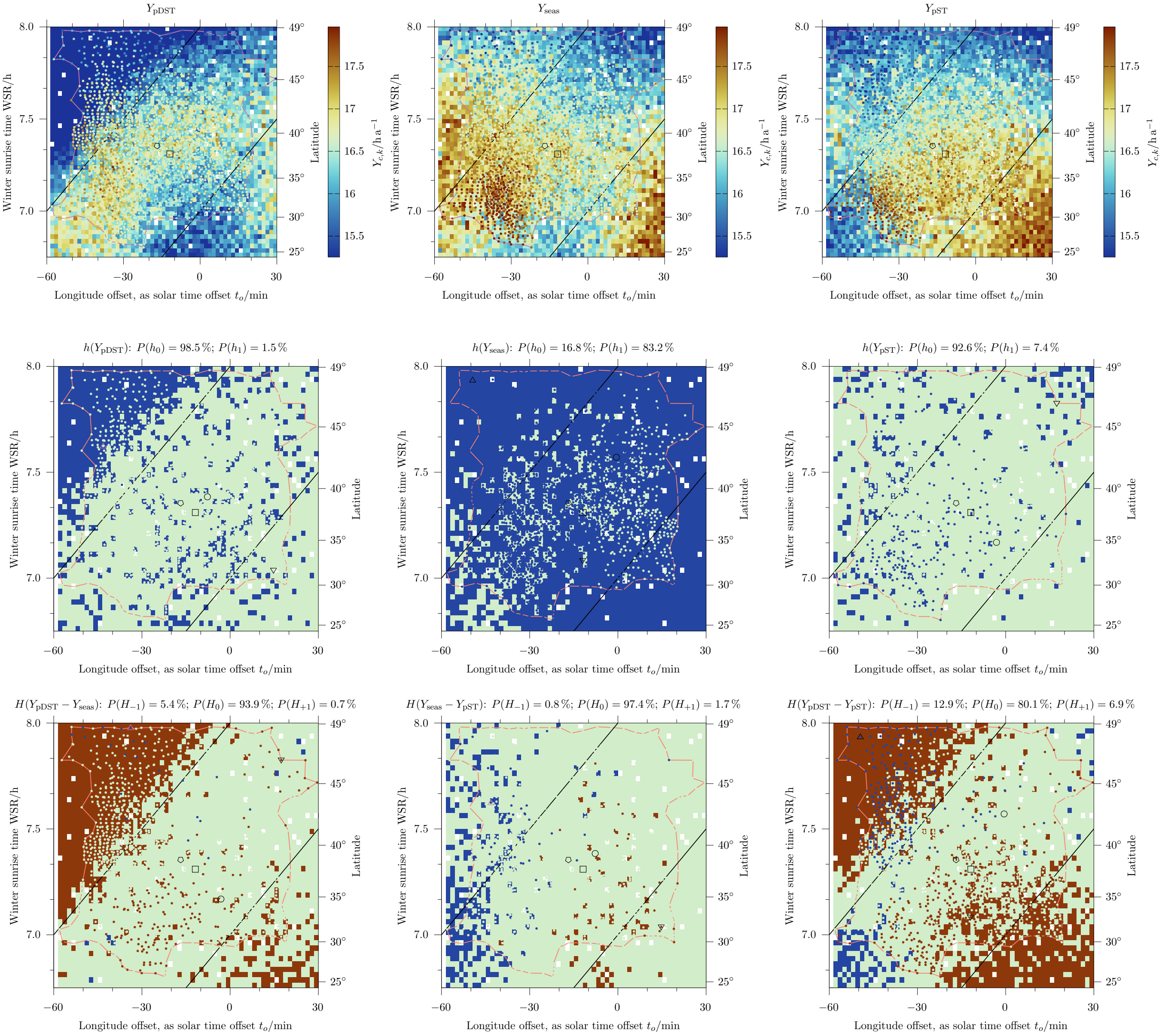



### ACKNOWLEDGMENTS
